# From Routine Care to Longitudinal Multimodality Cardiovascular Phenotyping After Thoracic Radiotherapy: A Methodological Framework

**DOI:** 10.64898/2026.12.29.26371584

**Authors:** Vivian Salama, Troy Nguyen, Joseph A. Schmidlen, Peyton M. Lilly, Li Zhang, Phillip M. Pifer, Mina F. Hanna

## Abstract

**Background:** After thoracic radiotherapy, routine computed tomography (CT), echocardiography, myocardial perfusion imaging, and electrocardiography can reveal cardiovascular changes. Examinations occur at irregular intervals and may be prompted by symptoms, making longitudinal comparisons difficult. How methodological decisions in converting these examinations into research outcomes affect findings has not been well studied. We developed and evaluated a reproducible framework for tracking cardiovascular changes over time using routine clinical examinations.

**Methods:** We developed an eight-step framework covering population definition, examination inventory, follow-up intervals, phenotype definitions, same-modality baseline comparison, combination of modalities, evaluability and quality control, and longitudinal modeling. We applied it to a previously published cohort of 86 patients treated with definitive chemoradiotherapy for lung cancer at an academic center in Appalachia (2013–2025). We examined how methodological decisions affected phenotype frequencies and refitted the source study’s models under seven alternative scenarios. We also assessed interobserver agreement and computational reproducibility.

**Results:** Across 18 phenotypes and five follow-up intervals, 1,286 examinations yielded 2,558 evaluable observations, of which 322 (12.6%) were new or worsened. CT was evaluable in 88.0% of at-risk patient-intervals, versus 21.1% for echocardiography. Requiring a same-modality baseline excluded 183 observations, 33 of them positive at follow-up. Any decline in resting left ventricular ejection fraction (LVEF) was documented in 24 of 57 evaluable intervals (42.1%) and 24 of 299 at-risk intervals (8.0%). For the 54 of 154 comparisons whose analysis data changed, the median absolute change in log odds ratio was 0.05 (interquartile range 0.02 –0.11). Significance classifications changed in seven of these comparisons and in one additional comparison solely through multiple-testing adjustment. Calcification progression remained associated with time across all scenarios (q < 0.05), although only two altered the calcification data. Pericardial effusion associations were most sensitive to modality selection. Exact interobserver agreement was 86.7%–100%, although agreement on rare positive findings was limited. The code reproduced all 1,009 reference values, and an independent routine reproduced 117 selected source-study models.

**Discussion:** The framework makes explicit how baseline selection, evaluability, and modality integration affect longitudinal cardiovascular estimates. Its definitions, code, and reporting recommendations support reproducible research using routine examinations. Evaluation in independent multicenter cohorts is needed.

## Introduction

Thoracic radiotherapy can injure the pericardium, myocardium, coronary arteries, valves, great vessels, and conduction system, but the relationship between cardiac radiation dose and late cardiovascular disease is not fully defined [1–5]. Cardiovascular changes after lung cancer treatment may also reflect systemic therapy (e.g., chemotherapy and immunotherapy) and pre-existing cardiovascular disease. Patients treated for lung cancer have frequent surveillance computed tomography (CT), and many also have echocardiography, myocardial perfusion imaging (MPI), and electrocardiography (ECG) when clinically indicated. Together, these routine examinations are a valuable source of longitudinal cardiovascular information that requires no additional imaging or radiation. Growing use of nongated CT for opportunistic cardiovascular assessment, and of automated extraction of findings from clinical reports, shows the potential of these routine data for cardiovascular research [6–8].

However, having clinical examinations available does not by itself produce valid or comparable research outcomes. Examinations occur at irregular times and are often ordered because of symptoms. As a result, both whether an examination exists and what it shows can depend on the patient’s condition [9–11]. Different modalities assess overlapping cardiovascular processes, acquisition protocols vary, and measuring changes requires a suitable pre-treatment comparison. Reasonable choices about the baseline examination, phenotype definitions, how to combine modalities and which observations can be assessed can therefore turn the same clinical records into different analysis datasets. Similar problems are well recognized in electronic health record phenotyping and data-quality research [12–15], and analytical choices are known to influence study results [16,17]. How much these choices matter for longitudinal multimodality cardiovascular outcomes after cancer treatment has not been well studied.

To address this gap, we developed a step-by-step framework for characterizing longitudinal cardiovascular changes from routine examinations, based on a published cohort of patients treated with definitive chemoradiotherapy for lung cancer [18]. Our objectives were to provide a reproducible framework with reusable resources and reporting recommendations and to test how its key decisions affect cardiovascular findings and statistical conclusions. The clinical findings of the source study are not presented as new results. Instead, the cohort is used to show how those findings depend on the methods used to define the outcomes.

## Methods

### Source cohort

The framework was applied to a retrospective cohort of 86 adults treated with definitive chemoradiotherapy for lung cancer at a single academic center in Appalachia between 2013 and 2025, with follow-up through 31 December 2025 [18]. Eligible patients had biopsy-proven locally advanced non-small cell, limited-stage small cell or selected oligometastatic non-small cell lung cancer. Patients were excluded if they received palliative treatment, stereotactic or hypofractionated radiotherapy, surgery alone, or more than one course of thoracic radiotherapy, unless the additional course followed a documented cardiovascular adverse event. In the three patients with a second course, cardiac dose was taken from the initial course, and a sensitivity analysis in the source study excluded observations from the start of the second course onward [18]. Having follow-up examinations was not an eligibility criterion. Patients had a mean age of 66.0 ± 9.1 years, and 46 (53.5%) were women. Detailed baseline characteristics were reported previously [18]. We retained the source study’s phenotype definitions and consolidation rules. Additional quality checks identified discrepancies in the pericardial effusion classifications, which we corrected for the present analyses (Table 1). The sample size was set by the available source cohort, and no prospective sample-size calculation was performed. All examinations were obtained during routine clinical care. Clinical cardiovascular events in this cohort have been reported separately [19]. The study was approved by the West Virginia University Institutional Review Board (protocol 2308839854) with a waiver of informed consent.

**Table 1.** Phenotype domains, definitions and resulting data.

| **Domain** | **Phenotype** | **Source** | **Rule for new or worsened (vs. same-modality baseline)** | **Evaluable obs.** | **New or worsened, n (%)** |
|---|---|---|---|---|---|
| Pericardial | Pericardial effusion | CT, echo | New or increased pericardial fluid vs. baseline; positive if either CT or echo shows new or worsened effusion | 262 | 82 (31.3)<sup>a</sup> |
|  | Pericardial thickening | CT | Thickness >2 mm or visually abnormal thickening [23] | 251 | 4 (1.6) |
| Myocardial | Decline in resting LVEF | Echo (resting MPI if echo LVEF not evaluable) | Decrease in resting LVEF from baseline; reported ranges assigned the midpoint; stress LVEF not used | 57 | 24 (42.1) |
|  | Global hypokinesis | Echo | Diffuse reduction in LV wall motion | 49 | 2 (4.1) |
|  | Regional wall motion abnormality | Echo | New or worsening regional abnormality | 51 | 4 (7.8) |
|  | Diastolic dysfunction | Echo | New or worsening dysfunction, any grade | 51 | 6 (11.8) |
|  | LV dilation | Echo | LV enlargement reported | 58 | 0 (0.0) |
|  | Cardiomegaly | CT | Cardiothoracic ratio >0.5 or radiologist interpretation [20] | 247 | 15 (6.1) |
| Coronary | Coronary calcification progression | CT | New or visually increased calcification vs. baseline (visual ordinal grading; within the severe grade, by side-by-side comparison with the baseline CT) [24] | 262 | 18 (6.9) |
|  | Perfusion abnormality | MPI | New reversible or fixed perfusion defect | 11 | 6 (54.5) |
| Valvular | Valvular calcification progression | CT | New or visually increased calcification | 262 | 11 (4.2) |
|  | Valvular dysfunction | Echo | Increase in the maximum stenosis or regurgitation grade across valves | 61 | 24 (39.3) |
| Great vessel | Thoracic aortic calcification progression | CT | New or visually increased calcification | 260 | 23 (8.8) |
| Pulmonary vascular / right heart | Pulmonary artery enlargement | CT | Main PA diameter >29 mm in men or >27 mm in women if not enlarged at baseline, or a further increase if already enlarged [21] | 260 | 37 (14.2) |
|  | Pulmonary hypertension | Echo | New or worsened categorical grade reported by the cardiologist | 61 | 9 (14.8) |
|  | Increased RV/LV diameter ratio | Contrast CT | New ratio ≥1.0 (baseline <1.0) or further increase; noncontrast CT not evaluable [22] | 137 | 15 (10.9) |
| Electrical | Conduction abnormality | ECG | Bundle branch, fascicular or AV block, or other conduction delay; sinus bradycardia/tachycardia excluded | 109 | 12 (11.0) |
| **Domain** | **Phenotype** | **Source** | **Rule for new or worsened (vs. same-modality baseline)** | **Evaluable obs.** | **New or worsened, n (%)** |
|  | Arrhythmia | ECG | AF/flutter, SVT, ventricular arrhythmia, junctional rhythm, premature complexes; sinus arrhythmia excluded | 109 | 30 (27.5) |
| Total |  |  |  | 2558 | 322 (12.6) |

Evaluable observations are patient-intervals with a qualifying examination, an evaluable same-modality baseline and a documented, assessable finding. <sup>a</sup>The same consolidation rule was used in the source study [18]. After quality checks, the count changed from 79 positive observations among 263 evaluable patient-intervals to 82 among 262 (Additional file 1, S4). AF = atrial fibrillation; AV = atrioventricular; LV = left ventricular; LVEF = LV ejection fraction; MPI = myocardial perfusion imaging; PA = pulmonary artery; RV = right ventricular; SVT = supraventricular tachycardia. Full definitions in Additional file 1 (S1).

CT images were reviewed by a diagnostic radiology resident under the supervision of a fellowship-trained cardiothoracic radiologist, and uncertain cases were adjudicated by consensus. Readers reviewed the examinations directly in the picture archiving and communication system (PACS), so earlier examinations and their dates were visible to them, but each follow-up CT was classified only against the baseline examination. Readers were blinded to cardiac radiation dose, which was obtained separately from the treatment-planning system (Eclipse). Based on the reader’s experience, CT review took an estimated 10–15 minutes per examination. Echocardiography, MPI, and ECG findings were abstracted from finalized clinical reports by the same radiology resident and an additional radiation oncology resident.

### The framework

The framework has eight steps, from defining the study population to longitudinal statistical modeling (Figure 1). Each step follows predefined written rules, and any decision that required clinical or methodological judgment was documented. The rules in Steps 1–8 define the primary analysis. To test whether the results depend on these rules, the analysis was repeated several times with one rule changed each time (alternative scenarios, described under Evaluation of the framework). Box 1 defines the key terms used in this article, with examples, and Box 2 follows one hypothetical patient through all eight steps. Supplementary methods (Additional file 1), the abstraction template (Additional file 2), a synthetic dataset (Additional file 3), and the analysis code (Additional file 4) accompany the framework.

#### Box 1.

**Key terms used in this article, with examples**

|  |  |
|---|---|
| **Source study** | The published study of this cohort, whose data and statistical models are reused here [18]. |
| **Phenotype** | A specific cardiovascular finding tracked over time, with a written definition (Table 1). Example: pulmonary artery enlargement, a main pulmonary artery >27 mm in women or >29 mm in men. |
| **Same-modality baseline** | The pre-treatment examination of the same modality used for comparison. Example: a CT finding is compared with the pre-treatment CT, and an echocardiographic finding with the pre-treatment echocardiogram. |
| **Patient-interval** | One patient in one follow-up interval. Example: patient P01 in the 6–12-month interval. |
| **At risk** | A patient-interval in which the patient was alive and still in follow-up at the start of the interval. Example: a patient who died at 18 months is at risk in the first three intervals only. |
| **Observation** | One phenotype in one patient-interval. Example: pericardial effusion for P01 in the 6–12-month interval. |
| **Evaluable** | An observation that can be classified: a qualifying follow-up examination exists, an evaluable baseline exists, and the phenotype can be classified. Example: if P01 had no echocardiogram at 6–12 months, echocardiographic phenotypes are not evaluable for that interval. They are left blank, not counted as “no change”. |
| **Primary analysis** | The analysis that applies all rules in Steps 1–8 as written. Every alternative scenario is compared with it. |
| **Methodological decision** | A choice made while turning routine examinations into analyzable outcomes. Example: the width of the baseline window. The five decisions tested in this study are described under Evaluation of the framework. |
| **Alternative scenario** | The primary analysis repeated with one rule changed. Reasonable alternatives use a choice another study might make (e.g., a 3-month instead of a 6-month baseline window). Safeguard-removal scenarios remove a protective rule to show its effect (e.g., no baseline requirement). |

**Figure 1.**
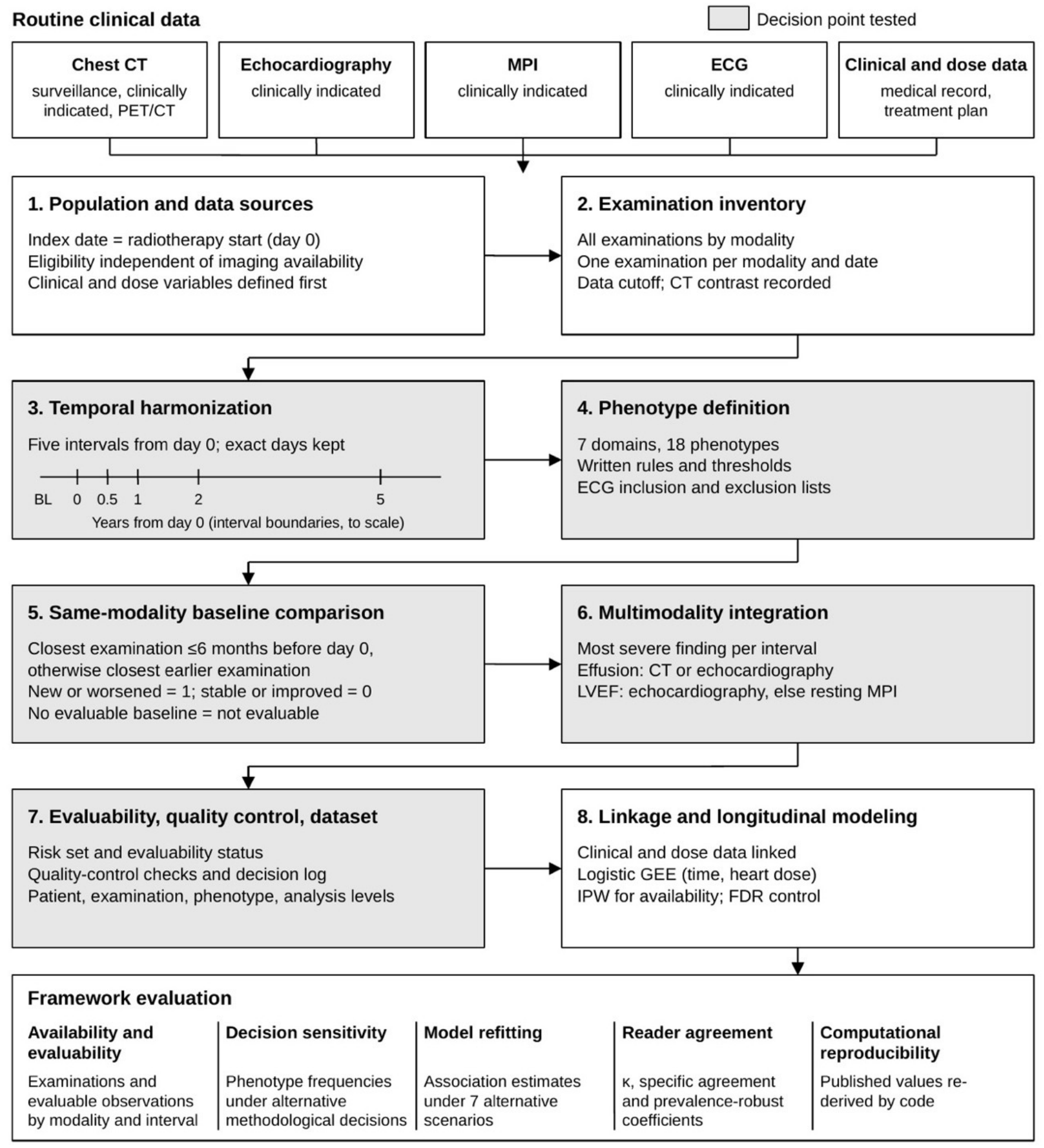
Framework for longitudinal multimodality cardiovascular phenotyping from routine examinations. Routine clinical data (top) pass through eight steps, from population definition to longitudinal modeling. Shaded boxes mark steps with decisions whose influence was tested (Table 4; Figure 4). The timeline in Step 3 is drawn to scale. The evaluation layer (bottom) summarizes how the framework was assessed. BL = baseline; FDR = false discovery rate; GEE = generalized estimating equations; IPW = inverse-probability-of-observation weighting; LVEF = left ventricular ejection fraction; MPI = myocardial perfusion imaging.

#### Step 1. Population and data sources

##### This step defines who is included and when follow-up starts

Day 0 is the first day of radiotherapy. Patients are selected by diagnosis and treatment, not by whether they had follow-up examinations. Requiring follow-up examinations could introduce selection bias. Clinical covariates, systemic therapy, and radiation dose metrics are defined before outcomes are collected. In the source study, cardiac dose was summarized as mean heart dose (MHD) and the heart volumes receiving at least 20 Gy and 30 Gy (V20 and V30) [18].

#### Step 2. Examination extraction and inventory

##### This step lists every available examination for each patient, including CT, echocardiography, MPI, and ECG

CT images, including the CT part of positron emission tomography (PET)/CT, were reviewed directly on the institutional PACS. Finalized echocardiography, MPI, and ECG reports were abstracted from the electronic health record (Epic) with a standard data abstraction template (Additional file 2). Each examination is identified by its modality and date, and examinations of the same modality on the same date are counted as one examination. Accession numbers are used for verifying exam dates and intervals when available. Examinations after the data cutoff are excluded.

The inventory includes every pre-treatment examination that could serve as a baseline: all examinations within 6 months before radiotherapy, including those not selected, and the closest earlier examination when none falls in that window. The inventory also retains examinations needed for phenotype-specific comparisons, such as the closest pre-treatment contrast-enhanced CT for the right-to-left ventricular diameter ratio, even if a more recent CT was noncontrast. The inventory shows which examinations were available and provides the denominators for later steps.

#### Step 3. Temporal harmonization

This step places every examination on a common timeline. Follow-up after day 0 is divided into five intervals:

- 0–6 months (days 0–182)
- 6–12 months (183–365)
- 1–2 years (366–730)
- 2–5 years (731–1,826)
- More than 5 years (≥1,827)

For modeling, each interval is represented by one time value. The first four intervals use their midpoints (0.25, 0.75, 1.5 and 3.5 years). The >5-year interval has no upper end and therefore no midpoint, so it is assigned 6 years.

Because 6 years is a choice rather than a measurement, the source study also tested other values (Step 8). Exact examination dates are kept, so a future study can group examinations into different intervals if its follow-up schedule requires it. Detailed assignment rules and a worked example are given in Additional file 1 (S3).

#### Step 4. Phenotype definition

This step defines each cardiovascular finding in writing in advance. Eighteen phenotypes are grouped into seven domains: pericardial, myocardial, coronary, valvular, great vessel, pulmonary vascular and right heart, and electrical. Table 1 summarizes each phenotype, its source modality, and its rule for a new or worsened finding. The full phenotype dictionary in Additional file 1 (S1) adds the measurement methods, the sources and limits of each threshold, rules for findings already present at baseline, the complete ECG lists, and variables recorded only at baseline. Each definition states the modality, the measurement, the diagnostic threshold, and the baseline requirement.

Quantitative thresholds come from published reference values: a cardiothoracic ratio >0.5 for cardiomegaly [20], a main pulmonary artery diameter >29 mm in men or >27 mm in women [21], a right-to-left ventricular (RV/LV) diameter ratio ≥1.0 [22], and a pericardial thickness >2 mm [23]. Calcification is graded visually at baseline and follow-up on an ordinal scale (none, mild, moderate, or severe), as recommended for coronary artery calcium on nongated chest CT by the 2016 Society of Cardiovascular Computed Tomography/Society of Thoracic Radiology (SCCT/STR) guidelines [24]. Agatston scoring was considered but not used, because the routine CT examinations were mostly nongated and were acquired with different protocols, contrast phases, and section thicknesses [18]. The guidelines also give visual grading a stronger recommendation than Agatston scoring on noncardiac chest CT [24]. Calcification progression means a higher grade than at baseline. Within the severe grade, progression is judged by side-by-side comparison with the baseline CT. For other phenotypes, change is defined relative to baseline, for example any decrease in resting left ventricular ejection fraction (LVEF), or further enlargement of a pulmonary artery that was already enlarged at baseline.

ECG findings are abstracted from the official cardiology reports as written and then classified with written inclusion and exclusion lists, rather than by the report labels. Table 1 summarizes the lists, and Additional file 1 (Table S1b) gives them in full. For example, the conduction abnormality list includes bundle branch block, fascicular block, and atrioventricular block, and the arrhythmia list includes atrial fibrillation or flutter, supraventricular tachycardia, ventricular arrhythmia, junctional rhythm, and premature complexes. Sinus bradycardia, sinus tachycardia, and sinus arrhythmia are excluded by the prespecified definitions to distinguish rate-related and physiological rhythm changes from the electrical phenotypes of interest. A finding not mentioned in a report is recorded as undocumented, not as normal.

#### Step 5. Same-modality baseline comparison

This step distinguishes new or worsened findings from abnormalities that were stable or improved relative to baseline. Each finding at follow-up is compared with a pre-treatment (baseline) examination of the same modality, for example, a CT finding with a pre-treatment CT, and an echocardiographic finding with a pre-treatment echocardiogram. The baseline is the examination closest to day 0 within the 6 months before radiotherapy. If there is none, the closest earlier examination is used (e.g., a CT 8 months before day 0).

Phenotypes that need a specific acquisition protocol use a baseline with that protocol. For example, the RV/LV ratio is measured only on contrast-enhanced CT, so its baseline is the closest contrast-enhanced CT before day 0.

Compared with its baseline, each follow-up finding is classified as stable (unchanged), improved, or new or worsened, and then dichotomized as new or worsened (1) or not (0) for analyses. Every interval is compared with the same baseline, not with the previous interval, so a finding that appears at 6 months and persists is positive in each later interval. A fixed baseline gives every interval the same reference. Comparing with the preceding interval instead would fail whenever that interval had no examination of the same modality, which is common for clinically ordered tests, and would carry any misclassification forward from one interval to the next. The reported frequencies therefore describe how often a change from baseline is present in each interval, not the incidence of newly developing abnormalities. If no same-modality baseline exists, the finding is not evaluable. For example, diastolic dysfunction seen at 6 months in a patient without a pre-treatment echocardiogram cannot be called new, because it may have been present before treatment.

#### Step 6. Multimodality integration and within-interval aggregation

##### This step combines findings when a patient had several examinations or modalities in the same interval.

When a patient has several examinations of one modality in an interval, the most severe finding relative to baseline is recorded. For example, if a CT at 3 months shows no effusion and a CT at 5 months shows a new effusion, the 0–6-month interval is positive.

When two modalities assess the same process, each is first classified against its own baseline, and the results are then combined. Pericardial effusion is new or worsened if either CT or echocardiography shows new or worsened effusion. Resting LVEF is assessed using echocardiography, with resting MPI used when echocardiographic assessment is not evaluable or not available.

The contributing modality is recorded for each observation, so agreement between modalities and single-modality analyses can be examined. The combination algorithm is given in Additional file 1 (S4).

#### Step 7. Evaluability, quality control, and dataset construction

This step decides which observations can be analyzed and checks the data. Follow-up ends at death, the last documented follow-up, or the data cutoff, whichever comes first. A patient-interval is at risk if the patient was alive and still in follow-up at the start of that interval. For example, a patient who died on day 500 is at risk in the 0–6-month, 6–12-month and 1–2-year intervals, but not in the 2–5-year or >5-year intervals.

An observation is evaluable when all three conditions are met:

1. A qualifying follow-up examination is available in the interval.
2. An evaluable same-modality baseline exists (Step 5).
3. The phenotype can be classified from the available images or reports.

Examinations after the end of follow-up (e.g., after death) are excluded, as are observations in intervals the patient did not reach. The number of follow-up days in each interval is recorded and used as a covariate in the statistical models (Step 8), because a patient who dies or leaves follow-up partway through an interval has less opportunity to be examined. For example, the patient who died on day 500 contributes 134 days of follow-up to the 1–2-year interval (days 366–730).

Quality control includes checking examination dates, accession numbers, and interval assignments, checking that phenotype codes match the examination inventory, and reviewing outliers against source records. In the source study, two investigators verified examination dates and interval assignments, and corrections were entered directly in the study spreadsheet. The quality-control checklist is given in Additional file 1 (S7).

The accompanying code identifies all at-risk patient-intervals, decides which observations are evaluable, and records the reason when an observation is not evaluable (no examination, undocumented finding, no same-modality baseline or a data inconsistency). Missing observations (blank codes) are never counted as unchanged or normal.

Data are organized at four levels: patient, examination, phenotype, and analysis (Table 2). The analysis dataset is the final table that the framework produces and that enters the statistical models. It has one row per patient, follow-up interval, and phenotype, and all dates are converted to days from day 0. The complete dataset retains non-evaluable observations and their reasons, while the primary modeling dataset contains only evaluable observations. The analysis dataset of this study contains patient data and is available under a data use agreement (see Availability of data and materials). Other researchers can build the same table from their own records with the abstraction template (Additional file 2) and the analysis code (Additional file 4). A data dictionary and version-controlled analysis code are provided in line with the FAIR principles (findable, accessible, interoperable, and reusable) [25].

**Table 2.** Data architecture of the framework, with synthetic example records.

| **Level** | **Unit of record** | **Key content** | **Example (synthetic)** |
|---|---|---|---|
| Patient | One row per patient | Study ID; age and sex; cancer stage; systemic therapy; dose metrics (MHD, V20, V30); follow-up and vital status | P01; 66 years; female; stage III; MHD 11.8 Gy; follow-up 1950 days |
| Examination | One row per examination | Study ID; modality; days from day 0; accession number (optional); assigned interval; contrast enhancement (CT) | P01; CT; day 214; 6–12 months; contrast-enhanced |
| Phenotype | One row per patient, interval and phenotype | Baseline examination used; classification (stable, improved, new or worsened, not evaluable); contributing modality | P01; 6–12 months; PA enlargement vs. CT day −21; new; CT |
| Analysis | One row per patient, interval and phenotype, with covariates | Dichotomized value (1, 0 or missing); interval midpoint; log follow-up time in interval; dose and clinical covariates | P01; 6–12 months; PA enlargement = 1; 0.75 years; log(0.50 years); MHD 11.8 Gy |

*Example values describe a hypothetical patient (P01), not a study patient or a record in Additional file 3. MHD = mean heart dose; PA = pulmonary artery; V20/V30 = heart volume receiving at least 20/30 Gy.*

Additional file 3 provides a synthetic dataset in the input format used by the accompanying analysis code. It contains 60 artificial patients generated in Python (NumPy and pandas) with a fixed random seed, and the generating script is included in Additional file 4. No record is taken from or modified from a study patient. Users can test the computational implementation of Steps 2–8 using these data. It also contains deliberately planted errors, such as a duplicate examination and an examination after the end of follow-up, so that users can test the code and see each rule at work. Because it is a test dataset, its size does not need to match the study cohort, and its estimates have no clinical meaning.

#### Step 8. Linkage and longitudinal modeling

This step links the outcomes to clinical and dose data and fits the statistical models. Clinical and dose variables are linked to the outcomes by a unique identifier. In the source study, each eligible phenotype was modeled with logistic generalized estimating equations (GEE), which account for repeated observations from the same patient, using an exchangeable working correlation and robust standard errors [26]. Each model included time since radiotherapy (per year) and MHD (per 10 Gy), adjusted for each other and for age (per 10 years), sex and the natural logarithm of follow-up time in years within the interval:

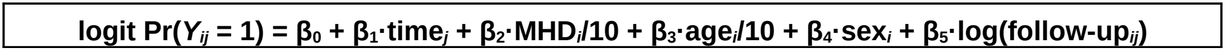

*Here, Y_ij_ is 1 if the phenotype was new or worsened for patient i in interval j and 0 otherwise; time_j_ is the time value of the interval (Step 3), and follow-up_ij_ is the patient’s follow-up time in that interval. The odds ratio (OR) per year since radiotherapy is exp(β_1_), and the OR per 10 Gy of MHD is exp(β_2_). A separate model was fitted for each phenotype*.

Adjusted models were fitted only for phenotypes with at least 10 positive observations, the minimum set in the source study [18]. This operational threshold does not guarantee stable estimates, particularly when several positive observations come from the same patient. Because 22 time and MHD associations were tested, P values were adjusted with the Benjamini–Hochberg false discovery rate (FDR) method [27], which gives a q value for each association. Associations with P < 0.05 but q ≥ 0.05 were reported as preliminary.

The source study modeled the probability of an evaluable examination separately for CT, echocardiography, and ECG [18]. It used these modality-specific probabilities for inverse-probability-of-observation weighting (IPW) in sensitivity analyses of echocardiographic and ECG outcomes. Figure 2 uses a separate descriptive definition of evaluability based on designated single-modality phenotypes. The source study also checked robustness with alternative time values for the >5-year interval (7 years, 8 years, or a patient-specific value halfway between 5 years and the end of that patient’s follow-up), other dose metrics, additional covariates, other working correlation structures, and leave-one-patient-out refitting [18].

**Figure 2.**
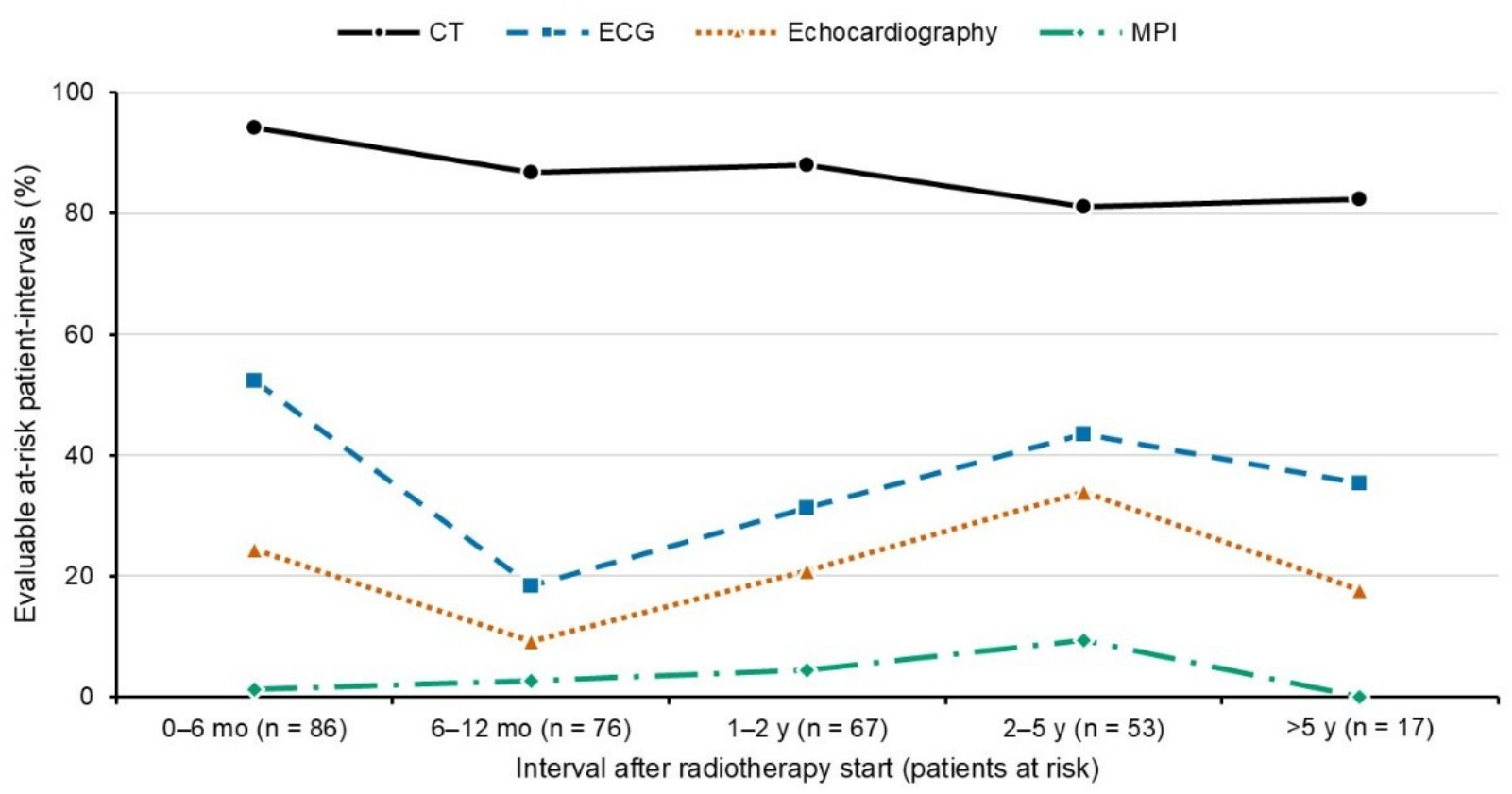
Evaluability over time by modality. Percentage of at-risk patient-intervals with at least one evaluable observation from each modality, assessed using the designated single-modality phenotypes and excluding the two consolidated multimodality phenotypes (pericardial effusion and decline in resting LVEF). CT surveillance was consistent across intervals, whereas ECG, echocardiography and myocardial perfusion imaging (MPI) were obtained when clinically indicated. The number of patients at risk is shown for each interval.

##### Box 2.

**Worked example: one hypothetical patient (P01) through the eight steps**

|  |  |
|---|---|
| **Step 1** | Day 0 is P01’s first day of radiotherapy. She is included because of her diagnosis and treatment, not because of how many examinations she had. |
| **Step 2** | All her examinations are listed by modality and date, for example: echocardiogram on day −40; CT on day −21 (contrast-enhanced); CT on day 57 (noncontrast); CT on day 214 (contrast-enhanced); echocardiogram on day 300. |
| **Step 3** | Each examination is assigned to an interval. Day 57 is in the 0–6-month interval, and days 214 and 300 are in the 6–12-month interval (days 183–365). |
| **Step 4** | Written definitions are applied, for example: pulmonary artery enlargement in a woman is a main pulmonary artery >27 mm. |
| **Step 5** | The day −21 CT is the CT baseline (the closest pre-treatment CT within 6 months). The main pulmonary artery measured 26 mm at baseline and 31 mm on day 214, so pulmonary artery enlargement is new at 6–12 months. |
| **Step 6** | At 6–12 months, the day 214 CT shows no pericardial effusion, but the day 300 echocardiogram shows a new small effusion compared with the day −40 echocardiogram. Effusion counts if either modality shows it, so the observation is positive, and echocardiography is recorded as the contributing modality. |
| **Step 7** | P01 was alive and in follow-up on day 183, so her 6–12-month patient-interval is at risk. Pulmonary artery enlargement is evaluable (follow-up CT, baseline CT and a documented measurement). She had no MPI, so perfusion abnormality is not evaluable and is left blank. |
| **Step 8** | Her analysis row is: P01; 6–12 months; pulmonary artery enlargement = 1; time = 0.75 years; MHD 11.8 Gy; age, sex and log follow-up time in the interval. It enters the GEE model with all other rows. |

#### Evaluation of the framework

The framework was evaluated in five ways: examination availability and evaluability, sensitivity of phenotype frequencies to methodological decisions, sensitivity of statistical associations, interobserver agreement, and computational reproducibility. Diagnostic accuracy and performance in independent cohorts remain untested.

Reporting followed the Strengthening the Reporting of Observational Studies in Epidemiology (STROBE) statement [28], with its extension for routinely collected health data, the REporting of studies Conducted using Observational Routinely-collected health Data (RECORD) statement [29], and the Guidelines for Reporting Reliability and Agreement Studies (GRRAS) [30]. The completed checklists, showing where each item is reported, are given in Additional file 1 (S9).

##### Examination availability and evaluability

For each modality and follow-up interval, we counted the examinations, patient-intervals with an examination, evaluable patient-intervals, and evaluable observations (Table 3).

**Table 3.** Flow from examinations to evaluable data, by modality.

| **Modality** | **Identified** | **After cutoff** | **Time-infeasible<sup>c</sup>** | **Not used<sup>d</sup>** | **Included (baseline + follow-up)** | **Evaluable patient-intervals (% of 299)** | **Evaluable obs.** | **New or worsened, n (%)** |
|---|---|---|---|---|---|---|---|---|
| CT<sup>a</sup> | 838 | 12 | 6 | 4 | 816 (128 + 688) | 263 (88.0) | 1679 | 123 (7.3) |
| Echocardiography<sup>b</sup> | 197 | 7 | 1 | 10 | 179 (53 + 126) | 63 (21.1) | 331 | 45 (13.6) |
| MPI | 31 | 0 | 0 | 2 | 29 (18 + 11) | 11 (3.7) | 11 | 6 (54.5) |
| ECG | 272 | 7 | 3 | 0 | 262 (78 + 184) | 109 (36.5) | 218 | 42 (19.3) |
| Total | 1338 | 26 | 10 | 16 | 1286 (277 + 1009) | - | 2239 | 216 (9.6) |

86 patients; 299 at-risk patient-intervals. Obs. = observations. <sup>a</sup>CT includes PET/CT. Baseline counts include all pre-treatment examinations within 6 months before radiotherapy, and the one closest to radiotherapy start served as the baseline. One patient without a CT in this window had the closest earlier CT as baseline. The RV/LV ratio used the closest contrast-enhanced CT, which could be earlier than the closest CT. <sup>b</sup>Echocardiography-only phenotypes. <sup>c</sup>Ten examinations in 3 patients were assigned to the >5-year interval, which these patients did not reach during follow-up. <sup>d</sup>Pre-treatment examinations earlier than the baseline used. Evaluable patient intervals were not summed because individual intervals could contribute to multiple modalities. Pericardial effusion (CT and echocardiography) and decline in resting LVEF (echocardiography and MPI) combine modalities and are shown in Table 1. Totals exclude these two phenotypes; including them gives 2,558 evaluable observations and 322 new or worsened findings.

##### Sensitivity of phenotype frequencies

We use “methodological decision” for a choice made while turning routine examinations into analyzable outcomes, such as the width of the baseline window. Five decisions were tested in this study (Table 4). To see how much each of these decisions mattered, we changed one decision at a time, kept all other rules of the primary analysis, and recalculated phenotype frequencies. Some alternatives are choices another study might reasonably make. Others remove one of the framework’s safeguards, such as the baseline requirement, to show what would happen without it.

**Table 4.** Sensitivity of phenotype frequencies to methodological decisions.

| **Decision** | **Primary analysis** | **Alternative** | **Phenotype** | **Primary analysis, n/N (%)** | **Alternative, n/N (%)** |
|---|---|---|---|---|---|
| Baseline requirement | Same-modality evaluable baseline required | Not required | Diastolic dysfunction | 6/51 (11.8) | 17/82 (20.7) |
|  |  |  | Regional wall motion abnormality | 4/51 (7.8) | 10/82 (12.2) |
|  |  |  | LV dilation | 0/58 (0.0) | 5/87 (5.7) |
|  |  |  | Global hypokinesis | 2/49 (4.1) | 6/74 (8.1) |
|  |  |  | Increased RV/LV ratio | 15/137 (10.9) | 22/182 (12.1) |
| Baseline window (CT) | 6 months, else closest earlier CT | 3 months | All CT-only phenotypes<sup>a</sup> | 108/1542 (7.0) | 102/1351 (7.5) |
|  |  |  | Coronary calcification progression | 18/262 (6.9) | 16/229 (7.0) |
|  |  |  | Thoracic aortic calcification progression | 23/260 (8.8) | 21/227 (9.3) |
|  |  |  | Valvular calcification progression | 11/262 (4.2) | 10/229 (4.4) |
|  |  |  | Pulmonary artery enlargement | 37/260 (14.2) | 36/227 (15.9) |
|  |  | 6 months, no fallback | All CT-only phenotypes<sup>a</sup> | 108/1542 (7.0) | 108/1524 (7.1) |
|  |  | 12 months | All CT-only phenotypes<sup>a</sup> | 108/1542 (7.0) | Identical (no baseline >12 months) |
| Denominator | Evaluable patient-intervals | All at-risk patient-intervals (documented minimum) | Coronary calcification progression | 18/262 (6.9) | 18/299 (6.0) |
|  |  |  | Pulmonary artery enlargement | 37/260 (14.2) | 37/299 (12.4) |
|  |  |  | Increased RV/LV ratio | 15/137 (10.9) | 15/299 (5.0) |
|  |  |  | Arrhythmia | 30/109 (27.5) | 30/299 (10.0) |
|  |  |  | Decline in resting LVEF | 24/57 (42.1) | 24/299 (8.0) |
|  |  |  | Coronary calcification, >5 y only | 6/14 (42.9) | 6/17 (35.3) |
| Modality consolidation | New or worsened on either CT or echo | CT only; echo only | Pericardial effusion | 82/262 (31.3) | CT 77/261 (29.5); echo 11/59 (18.6) |
|  | Echo; resting MPI if echo LVEF not evaluable | Echo only | Decline in resting LVEF | 24/57 (42.1) | 24/56 (42.9) |
| ECG classification | Written inclusion/exclusion lists | Report labels | Conduction abnormality | 12/109 (11.0) | 22/109 (20.2) |
|  |  |  | Arrhythmia | 30/109 (27.5) | 30/109 (27.5) |
| Source study only [18]: time for >5-year interval | 6.0 years | 7 or 8 years; patient-specific | Time associations | See source study | See source study |

*The first five decisions were tested individually in this study. The last row summarizes a separate time-assignment analysis from the source study [18]. At-risk patient-intervals: alive and within the data window at interval start; non-evaluable intervals counted as no observed change, giving the documented minimum. <sup>a</sup>Coronary, thoracic aortic and valvular calcification progression, pulmonary artery enlargement, cardiomegaly and pericardial thickening; the RV/LV ratio requires a contrast-enhanced baseline and was not included.*

The five decisions were:

- **Baseline requirement:** frequencies were compared with and without the requirement for a same-modality baseline.
- **Baseline window (CT):** the primary rule (closest CT within 6 months, otherwise the closest earlier CT) was compared with a stricter 3-month window, a 6-month window with no earlier baseline fallback, and a looser 12-month window. For example, under the 3-month window, a patient whose only pre-treatment CT was 4 months before day 0 has no CT baseline. The RV/LV ratio was not included in this comparison, because its baseline is chosen by a separate rule (the closest contrast-enhanced CT; Step 5) rather than by the CT window.
- **Denominator:** because many clinically ordered tests are missing in some patient-intervals, we report two proportions. The evaluable proportion divides the positive observations by the evaluable patient-intervals. The at-risk proportion divides the same count by all at-risk patient-intervals. It is the documented minimum, because no positive observations are added for non-evaluable intervals. For example, if 20 of 50 evaluable patient-intervals show a new finding and 200 patient-intervals are at risk, the evaluable proportion is 40%, and the at-risk proportion is 10%. The true frequency depends on the 150 non-evaluable intervals: it would be 10% if none had a change and 85% if all did, so the evaluable proportion is not an upper limit. To show this range, we recalculated the frequency assuming that 0%, 10%, 50%, or 100% of the non-evaluable intervals had a change.
- **Modality consolidation:** pericardial effusion was assessed with CT alone, echocardiography alone, and both combined. Resting LVEF was assessed with echocardiography alone and with echocardiography plus MPI. Single-modality analyses were limited to patient-intervals included in the primary analysis.
- **ECG classification:** frequencies were compared using the written inclusion and exclusion lists and using the labels in the clinical ECG reports.

##### Sensitivity of association estimates

To test whether these methodological decisions also change statistical conclusions, the adjusted GEE models of the source study were refitted under seven alternative scenarios. Each scenario changed one rule of the primary analysis.

Four scenarios were reasonable alternatives that another study might choose:

1. A 3-month instead of a 6-month CT baseline window (except for the RV/LV ratio, which keeps its closest contrast-enhanced baseline).
2. Pericardial effusion from CT only.
3. Pericardial effusion from echocardiography only.
4. Resting LVEF from echocardiography only.

Three scenarios each removed a safeguard to show its importance. They are not proposed as valid alternatives:

1. No same-modality baseline requirement.
2. ECG report labels instead of the written classification lists.
3. All non-evaluable at-risk patient-intervals counted as no change.

##### Statistical comparisons

The primary analysis modeled 11 phenotypes, giving 22 coefficients (one for time and one for MHD per phenotype). Comparing each of the 22 coefficients with its value in each of the seven scenarios gave 154 comparisons (22 × 7). Phenotypes that reached the 10-positive threshold only in a scenario were reported separately.

We report the nominal P value and the FDR-adjusted P value (q) for each coefficient. The primary analysis included 22 tests. A coefficient was classified as significant after FDR adjustment if q < 0.05, nominal only if P < 0.05 but q ≥ 0.05, and not significant if P ≥ 0.05. FDR adjustment was applied separately within each scenario, and any change in classification compared with the primary analysis was counted. A q value depends on where its P value ranks among all P values in the set, so a coefficient can change class even when its own estimate and P value do not change. For example, if another association in the set becomes more significant, the q values of the others can fall slightly and cross 0.05. We therefore counted separately the comparisons in which the coefficient’s analysis data changed.

In an additional sensitivity analysis, the FDR adjustment in the primary analysis and in all seven alternative scenarios was applied to the same set of 22 coefficients (a fixed family of tests; Additional file 5). This matters because a scenario can change which phenotypes are modeled. For example, without the baseline requirement, two more phenotypes reached the modeling threshold, which adds four coefficients to the set and can change the q values of existing coefficients. With a fixed family, a change in classification cannot come from a different number of tests.

##### Effect-estimate stability

For coefficients whose analysis data changed, we compared the direction of the association, its size, and the width of its confidence interval with the primary analysis. Change in size was measured as the absolute difference in log OR. A difference greater than log(1.5) means that the OR changed by a factor of more than 1.5 in either direction, that is, it rose by more than 50% or fell by more than one-third (e.g., from 2.0 to above 3.0 or below 1.33). Confidence-interval widths were compared on the log-OR scale.

##### Interobserver agreement

We reanalyzed the source study’s independent CT classifications for 15 randomly selected patient-intervals, each from a different patient, spanning all five follow-up intervals (55 CT examinations) [18]. Each case was one patient-interval, including the patient’s baseline CT and all of that patient’s follow-up CTs in the interval. Two readers, the primary resident reader and a fellowship-trained cardiothoracic radiologist, independently classified the CT phenotypes in each case. For the RV/LV ratio, cases were selected from contrast-enhanced examinations. CT phenotypes were chosen because they were read directly from the images and required the most reader judgment, whereas echocardiographic, MPI, and ECG findings came from finalized clinical reports.

The main measure was exact agreement, the percentage of cases in which both readers gave the same classification. We also report Cohen’s κ, which corrects agreement for chance [31]. κ ranges from −1 to 1, where 0 means agreement no better than chance and 1 means perfect agreement. When positive findings are rare, κ can be close to 0 even when readers agree in almost every case [32]. We therefore also report prevalence- and bias-adjusted κ (PABAK) [33], Gwet’s AC1 [34], and positive and negative specific agreement (PSA and NSA) [35]. Positive specific agreement shows how well the readers agreed on positive findings, and negative specific agreement on negative findings. We estimated 95% confidence intervals (CIs) by bootstrap (5,000 resamples of cases) and, for exact agreement, by the Clopper–Pearson method, which remains informative when agreement is 100%. Agreement coefficients are also shown in Additional file 1, Figure S1.

##### Computational reproducibility

We compared the outputs of the analytical workflows with reference values from the source study and the present study, including examination counts, numbers of evaluable and positive observations, and sensitivity analysis results (Additional file 4). Automated checks also assessed data structure, unique identifiers, consistency across data files, plausibility of recorded values, model convergence, and validity of model estimates. Verification required all checks to pass and all reference values to match. Finally, 117 models of the source study (primary, alternative time, categorical interval, additional covariate, effusion component, observation probability, and weighted models) were refitted using a separately written estimation routine. Agreement within a prespecified tolerance of 1 × 10⁻⁶ was required for both coefficients and standard errors.

## Results

### Examination availability and evaluability

Of 1,338 examinations identified, 52 were excluded (Table 3). These included 10 examinations assigned to the >5-year interval in patients whose follow-up ended before that interval. The remaining 1,286 examinations comprised 816 CT, 179 echocardiography, 29 MPI and 262 ECG examinations. Of 430 possible patient-intervals (86 patients × 5 intervals), 299 were at risk. Across the 18 phenotypes, this gave 5,382 possible observations, of which 2,558 (47.5%) were evaluable. Of these, 322 (12.6%) were new or worsened. Evaluability differed greatly by modality. A modality was counted as evaluable in a patient-interval when at least one of its designated single-modality phenotypes was evaluable, as in Figure 2. The two consolidated multimodality phenotypes (pericardial effusion and decline in resting LVEF) were not used for this count. CT was evaluable in 263 of the 299 at-risk patient-intervals (88.0%), ECG in 109 (36.5%), echocardiography in 63 (21.1%) and MPI in 11 (3.7%). For echocardiography and ECG, observations were mostly not evaluable because there was no follow-up examination or no same-modality baseline. Patient-intervals evaluated by these modalities may therefore differ systematically from those not evaluated.

Evaluability also varied over time by modality (Figure 2). CT was evaluable in 81–94% of at-risk patient-intervals in every interval, consistent with scheduled oncologic surveillance. ECG was evaluable in 52% of patient-intervals at 0–6 months, 18% at 6–12 months and 43% at 2–5 years, and echocardiography in 24%, 9% and 34%, respectively. MPI evaluability stayed below 10%. These patterns are consistent with clinically indicated testing.

### Sensitivity of phenotype frequencies

Each of the five methodological decisions (see Methods, Sensitivity of phenotype frequencies) changed the phenotype frequencies, the number of evaluable observations, or both, under at least one alternative (Figure 3; Table 4).

- **Baseline requirement.** Of 2,741 observations that met every other evaluability condition, 183 (6.7%) had no same-modality baseline and were excluded, leaving 2,558. Without a baseline, it is impossible to tell whether a finding seen at follow-up was new or already present before treatment. In 33 of the 183 excluded observations, the finding was positive at follow-up. Without the baseline requirement, these 33 would have been counted as new or worsened, even though some may have existed before treatment. The requirement mattered most for echocardiographic phenotypes, because many patients had no pre-treatment echocardiogram. For example, 31 of 82 diastolic dysfunction observations had no echocardiographic baseline. Applying the baseline requirement reduced the frequency of diastolic dysfunction from 20.7% (17/82) to 11.8% (6/51), regional wall motion abnormality from 12.2% (10/82) to 7.8% (4/51), global hypokinesis from 8.1% (6/74) to 4.1% (2/49), and LV dilation from 5.7% (5/87) to 0% (0/58). With the requirement applied, diastolic dysfunction and regional wall motion abnormality no longer reached the 10 positive observations needed for adjusted models.
- **Baseline window.** Of the 84 patients with follow-up CT, 83 had a baseline CT within 6 months before day 0 (75 within 3 months and 8 within 3–6 months). The one remaining patient had no CT in that window, so the closest earlier CT (6–12 months before day 0) served as baseline, as the primary rule specifies, and this patient was not excluded. When the window was narrowed to 3 months (the stricter alternative), 9 patients and 191 of 1,542 CT observations (12.4%) lost their baseline, but frequencies changed little: all CT-only phenotypes combined, 7.0% to 7.5%; coronary calcification progression, 6.9% to 7.0%; pulmonary artery enlargement, 14.2% to 15.9%. Widening the window to 12 months gave results identical to the primary analysis, because no baseline CT was older than 12 months. Most baseline CTs were obtained within 3 months before radiotherapy, so a stricter window mainly removed patients and observations rather than changing how often change was found.
- **Denominator.** For CT phenotypes, using evaluable rather than at-risk patient-intervals as the denominator increased pooled proportions by only 0.3–1.9 percentage points. The exception was the RV/LV ratio, which requires contrast-enhanced CT (10.9% vs. 5.0%). For tests ordered for clinical reasons, the difference was large: arrhythmia, 27.5% vs. 10.0%, and decline in resting LVEF, 42.1% vs. 8.0%. For resting LVEF, 24 of 57 evaluable patient-intervals (42.1%) showed a decline, and the other 242 at-risk patient-intervals were not evaluable. Assuming declines in 0%, 10%, 50%, or 100% of the 242 non-evaluable intervals gives proportions of 8.0%, 16.1%, 48.5%, and 89.0% across all 299 intervals. These hypothetical scenarios illustrate uncertainty due to missing observations and do not constitute a confidence interval.
- **Modality consolidation.** New or worsened pericardial effusion was found in 82 of 262 patient-intervals (31.3%) when CT and echocardiography were combined, 77 of 261 (29.5%) with CT alone, and 11 of 59 (18.6%) with echocardiography alone (Additional file 1, S4). Of the 82 positive observations, 71 were positive on CT only, 6 on both modalities, and 5 on echocardiography only. Single-modality counts include only patient-intervals with an entry for that modality. Both modalities could be compared in 58 patient-intervals, and they agreed in 40 (69.0%). For resting LVEF, MPI added one evaluable observation but no additional declines.
- **ECG classification.** New or worsened conduction abnormalities were found in 22 of 109 evaluable patient-intervals (20.2%) using report labels and 12 of 109 (11.0%) using the written lists. Arrhythmia was found in 30 of 109 with both methods. The frequency was the same, but the individual findings counted differed. The written lists do not count sinus tachycardia or sinus arrhythmia as arrhythmia, whereas report labels did, and they include listed rhythm abnormalities that reports described under other headings. These removals and additions balanced out.

**Figure 3.**
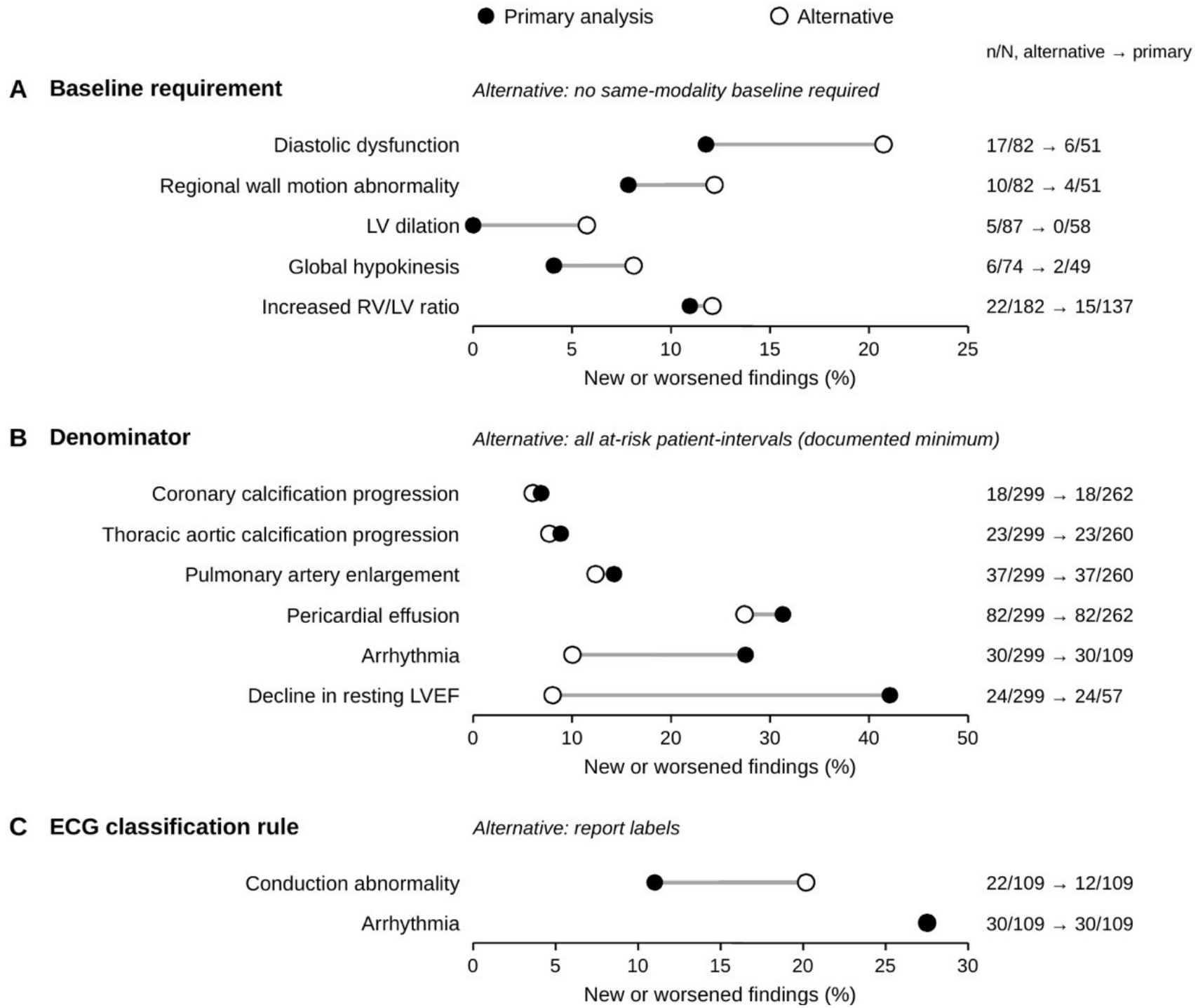
Sensitivity of phenotype frequencies to three methodological decisions. (A) Requiring a same-modality baseline; (B) using evaluable rather than all at-risk patient-intervals as the denominator, pooled across intervals; (C) classifying ECG findings with the written lists rather than by report label. Filled markers show the primary analysis, and open markers show the alternative. Counts (n/N, alternative → primary) are given on the right.

### Sensitivity of association estimates

Of 154 comparisons, 54 involved changes to the underlying analysis data (Figure 4). Significance classifications changed in seven of those 54 comparisons and in one of the 100 comparisons with unchanged data. Across the 54 affected comparisons, the median absolute change in log OR was 0.05 (interquartile range [IQR], 0.02–0.11). For 39 of the 54, the confidence-interval width on the log-OR scale was within 10% of its width in the primary analysis (median ratio 1.00, range 0.51–2.55). The time associations for coronary, thoracic aortic and valvular calcification progression were significant after FDR adjustment in the primary analysis and in all seven scenarios (ORs 2.05–2.50 per year). Pulmonary artery enlargement was significant in all but one scenario. Five estimates changed by a factor greater than 1.5 in either direction: both pericardial effusion estimates with echocardiography alone, the MHD estimate for conduction abnormality with ECG report labels, and the MHD estimates for increased RV/LV ratio and decline in resting LVEF when non-evaluable intervals were counted as no change. Six estimates crossed an OR of 1. All six were close to 1 in the primary analysis (ORs 1.03–1.19), and none was significant in either analysis.

**Figure 4.**
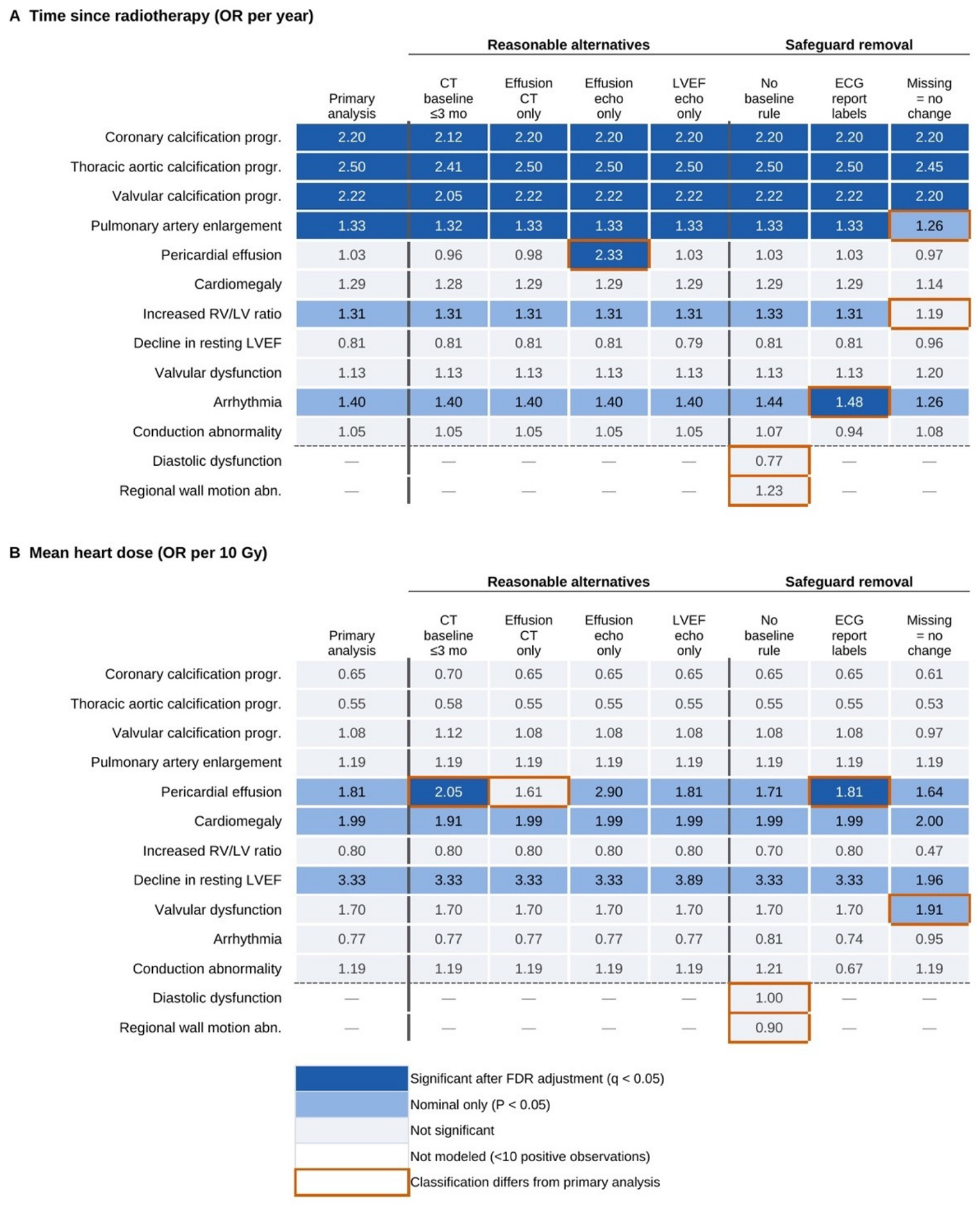
Sensitivity of association estimates to methodological decisions. The source study’s adjusted models were refitted under four reasonable alternatives and three safeguard-removal scenarios. Cells show odds ratios per year since radiotherapy (A) and per 10 Gy mean heart dose (B), shaded by significance. FDR adjustment was applied within each scenario. The first column shows the primary analysis. Orange outlines mark eight classification changes in 154 comparisons and four newly eligible estimates excluded from that count. Rows below the dashed line were not modeled in the source study (fewer than 10 positive observations). Missing = no change: all at-risk patient-intervals, with non-evaluable intervals counted as no change. Primary-analysis estimates are those of the source study [18], except for pericardial effusion, which uses the corrected classifications (82/262; Table 1).

Under the four reasonable alternatives, 3 of 88 significance classifications changed. All three were for pericardial effusion, among the 18 coefficients whose data changed. The MHD association for effusion was not significant with CT alone (OR 1.61), remained nominal with echocardiography alone (OR 2.90), and became significant after FDR adjustment with a 3-month CT baseline window (OR 2.05). With echocardiography alone, the time association for effusion also became significant after FDR adjustment (OR 2.33). This estimate was based on only 11 positive observations, and the confidence intervals of both effusion estimates were 1.9 to 2.6 times wider (Additional file 1, Figure S2).

Under the three safeguard-removal scenarios, 5 of 66 significance classifications changed, and 2 additional phenotypes became eligible for modeling. Counting non-evaluable intervals as no change changed three classifications. It reduced pulmonary artery enlargement to nominal significance (OR 1.26) and reduced the MHD estimate for decline in resting LVEF from 3.33 to 1.96. Confidence intervals narrowed by up to 49% on the log-OR scale. This apparent gain in precision comes from assumed negative outcomes, not from additional observed information. With ECG report labels, the time association for arrhythmia became significant after FDR adjustment (OR 1.48) even though the number of positive intervals did not change, and both conduction-abnormality estimates changed direction. Without the baseline requirement, diastolic dysfunction and regional wall motion abnormality would have entered adjusted models, with no significant associations.

The single classification change with unchanged data arose solely from multiple-testing adjustment. With ECG report labels, the MHD association for pericardial effusion kept the same estimate but crossed the FDR threshold (q = 0.0499986), because the adjustment depends on the other P values in the same set. When the adjustment was applied to the same 22 coefficients in every scenario, significance classifications were identical to those obtained using scenario-specific test families, so no change arose from a different number of tests.

### Interobserver agreement

Across the 10 CT phenotypes, the two readers gave the same classification in 86.7% to 100% of the 15 cases (Table 5; Additional file 1, Figure S1). They agreed in all 15 cases (100%) for coronary calcification, thoracic aortic calcification, cardiomegaly, myocardial thinning and pericardial thickening. Positive specific agreement was 1.00 for coronary and thoracic aortic calcification, 0.89 for pericardial effusion and 0.80 for valvular calcification. For increased RV/LV ratio and myocardial attenuation, the readers agreed in 14 of 15 cases (93.3%), and each of these phenotypes had a single positive classification by one reader. With so few positive findings, κ and positive specific agreement could not show agreement on positives (both 0), whereas AC1 was 0.93. For the three phenotypes with no positive classifications, κ could not be estimated. Among phenotypes with at least one positive classification by both readers, positive specific agreement was lowest for pulmonary artery enlargement (0.50). With 15 cases and at most 9 positive classifications per reader, all estimates are imprecise. For example, agreement in 15 of 15 cases is compatible with true agreement as low as 78.2% (95% CI 78.2–100%), and positive specific agreement of 1.00 for coronary and thoracic aortic calcification rests on 2 positive classifications by each reader.

**Table 5.** Interobserver agreement for CT change classifications.

| **Phenotype** | **Positive, n (R1/R2)** | **Exact, % (95% CI)** | **κ** | **PABAK** | **AC1 (95% CI)** | **PSA** | **NSA** |
|---|---|---|---|---|---|---|---|
| Coronary calcification | 2/2 | 100 (78.2–100) | 1.00 | 1.00 | 1.00 | 1.00 | 1.00 |
| Valvular calcification | 3/2 | 93.3 (68.1–99.8) | 0.76 | 0.87 | 0.91 (0.66–1.00) | 0.80 | 0.96 |
| Thoracic aortic calcification | 2/2 | 100 (78.2–100) | 1.00 | 1.00 | 1.00 | 1.00 | 1.00 |
| Pericardial effusion | 9/9 | 86.7 (59.5–98.3) | 0.72 | 0.73 | 0.74 (0.34–1.00) | 0.89 | 0.83 |
| Pulmonary artery enlargement | 1/3 | 86.7 (59.5–98.3) | 0.44 | 0.73 | 0.83 (0.48–1.00) | 0.50 | 0.92 |
| Increased RV/LV diameter ratio | 0/1 | 93.3 (68.1–99.8) | 0.00 | 0.87 | 0.93 (0.76–1.00) | 0.00 | 0.97 |
| Myocardial attenuation | 1/0 | 93.3 (68.1–99.8) | 0.00 | 0.87 | 0.93 (0.76–1.00) | 0.00 | 0.97 |
| Cardiomegaly | 0/0 | 100 (78.2–100) | n/e | 1.00 | 1.00 | — | 1.00 |
| Myocardial thinning | 0/0 | 100 (78.2–100) | n/e | 1.00 | 1.00 | — | 1.00 |
| Pericardial thickening | 0/0 | 100 (78.2–100) | n/e | 1.00 | 1.00 | — | 1.00 |

*15 patient-intervals; 55 CT examinations; two independent readers. R1 = fellowship-trained cardiothoracic radiologist; R2 = primary reader. Exact = exact agreement (Clopper–Pearson 95% CI); κ = Cohen κ; AC1 = Gwet AC1 (bootstrap 95% CI, 5000 resamples of cases); PSA/NSA = positive/negative specific agreement. n/e = not estimable (no positive classifications by either reader). Myocardial thinning and attenuation were assessed but not analyzed longitudinally. For the RV/LV ratio, cases were selected from contrast-enhanced examinations.*

### Computational reproducibility

The analytical workflows successfully reproduced all 954 reference values from the source study and all 55 reference values from the present study. The independent estimation routine reproduced all 117 selected models of the source study within the prespecified tolerance. The largest absolute differences were 7.9 × 10⁻⁹ for coefficients and 1.5 × 10⁻⁹ for standard errors. When a reference value was deliberately altered, the automated verification correctly detected the discrepancy.

## Discussion

### Principal findings

This study highlights the importance of standardized cardiovascular phenotype definition and classification in longitudinal research using routine heterogeneous clinical examinations. With the same clinical records, different methodological decisions changed how often cardiovascular abnormalities were found and, in some cases, their statistical associations. Associations between time and calcification progression remained stable under changes to the CT baseline window and handling of non-evaluable observations, whereas pericardial effusion estimates were particularly sensitive to modality selection. Significance could also change through the multiple-testing adjustment alone, without any change in the estimate. Methodological decisions therefore need to be reported and tested alongside the final estimates.

Reproducing the reference values from both studies demonstrated computational reproducibility, while testing alternative scenarios characterized sensitivity to analytical decisions. Performance in other populations and institutions remains unknown.

### Methodological contribution

The framework integrates established principles of clinical phenotyping, data quality assessment, longitudinal analysis, and reproducibility [9–17,36] with RECORD and GRRAS reporting guidance [29,30]. Its contribution is to translate these principles into explicit rules for routine multimodality examinations and quantify how those rules affect phenotype frequencies and associations with time and radiation dose.

The framework complements advances in opportunistic cardiovascular imaging and automated extraction of findings from clinical examinations [6–8]. These tools can detect and measure cardiovascular abnormalities, but turning repeated measurements into longitudinal outcomes still requires decisions about the baseline, timing, combining modalities, and evaluability. The framework provides a structured, reproducible way to make these decisions, whether findings are obtained manually or automatically.

### Evaluability and informative observation

The framework makes longitudinal cardiovascular assessment more transparent, but it cannot remove the bias that arises when examinations are ordered for clinical reasons. Patients tested because of symptoms or clinical concern may differ from those who are not tested. The frequency of abnormalities among evaluable patient-intervals may therefore differ from the true frequency among all at-risk patient-intervals, whereas the frequency among all at-risk patient-intervals is the documented minimum. This uncertainty was particularly pronounced for decline in resting LVEF, for which the extreme assumptions yielded hypothetical bounds of 8.0% and 89.0%. IPW assumes that measured covariates adequately explain differences in observation probability and that each relevant patient group has a nonzero probability of observation. Unmeasured reasons for testing may still bias estimates, and very low observation probabilities can produce unstable weights [18]. Other options include quantitative bias analysis [36] and models that account jointly for examination timing and outcomes [10]. Reporting how many patient-intervals were examined and evaluable, alongside phenotype frequencies, lets readers judge whether a high frequency reflects true cardiovascular changes or mainly reflects which patients were tested, for example when echocardiography was ordered mostly for patients with symptoms. Differences between CT-only and echocardiography-only effusion estimates may reflect differences in examination timing, clinical indications, and the patients contributing observations, as well as modality-specific assessment.

### Practical recommendations

The framework separates essential safeguards from reasonable decisions that can be adapted (Additional file 1, S8). Five safeguards, each supported by our results, protect the validity of the outcome and should be kept in any application: (1) a missing examination or undocumented finding should never be counted as a negative finding; (2) change should be assessed against a suitable baseline; (3) each phenotype should have a clear written definition; (4) both evaluable and at-risk denominators should be reported; and (5) modality-specific classifications and the contributing modality should be kept for each observation. Other reasonable decisions, such as the baseline window, interval boundaries, phenotype thresholds, rules for combining modalities and the minimum number of positive observations for modeling, can be adapted to each study, provided they are set in advance, documented and tested in sensitivity analyses.

In addition, agreement studies of rare findings should report positive and negative specific agreement alongside κ, and studies should test how their key decisions affect statistical associations. Based on these findings, we propose minimum reporting items (Table 6) to improve transparency and reproducibility in longitudinal cardio-oncology studies. These items complement the RECORD and GRRAS guidelines but need further evaluation and formal consensus.

**Table 6.** Proposed minimum reporting items for studies deriving cardiovascular outcomes from routine clinical examinations.

| **#** | **Item** | **What to report** | **Rationale** |
|---|---|---|---|
| 1 | Examination sources and inventory | Modalities, period, de-duplication rule, data cutoff, examinations per modality | Defines the data from which outcomes can arise |
| 2 | Time anchor and intervals | Day 0 definition, interval boundaries in days, time assigned to open-ended intervals | Determines interval assignment and comparability across studies |
| 3 | Baseline rule | Window and fallback per modality, acquisition requirements, handling of missing baseline | Reduces the risk that findings present before treatment are counted as new |
| 4 | Phenotype definitions | Source, measurement, thresholds, change rule, handling of improvement | Makes outcomes reproducible and comparable |
| 5 | Aggregation and consolidation | Rule for several examinations per interval; rule for combining modalities | Changed effusion frequency and associations (Table 4, Figure 4) |
| 6 | Risk set and evaluability | At-risk definition; evaluable fraction by modality and interval; handling of death and censoring | Distinguishes missing from negative and defines the denominator |
| 7 | Readers | Number, specialty and experience; image or report review; blinding | Allows reader-related variation to be judged |
| 8 | Agreement | Design and unit of analysis; number of positive classifications; positive and negative specific agreement with κ; prevalence-robust coefficients as supplementary measures | κ alone can mislead when positive findings are rare |
| 9 | Quality control | Checks performed, flags raised, resolutions, and logs | Shows how data errors were detected and resolved |
| 10 | Sensitivity to methodological decisions | Effect of key decisions on phenotype frequencies, evaluable samples and key association estimates | Shows which conclusions depend on outcome construction |
| 11 | Data and code | Data dictionary; synthetic demonstration and reproduction code; identifier status and access conditions | Allows verification and reuse |

*Intended to complement RECORD [29] and, for agreement studies, GRRAS [30].*

### Reusable resources

To support implementation, the framework comes with a phenotype dictionary, a data abstraction template, time assignment rules, a modality combination algorithm, a synthetic dataset, analysis code, a quality-control checklist, and an implementation guide (Additional files 1–5). Two workflows are provided. The first runs the framework on the synthetic data, so anyone can test it without access to patient data. The second reproduces the published results and requires access to the study dataset. The software includes automated data checks and 45 tests of the baseline, modality combination, evaluability and data validation rules, including a check that the baseline recorded in the abstraction template matches the examination inventory. Manual review of the 816 CT examinations required an estimated 136–204 hours, a workload that automated image analysis and artificial intelligence-assisted extraction of findings may reduce in future studies.

### Limitations and future directions

This study has limitations. First, the framework was developed and tested at one institution, so it may not generalize to other health systems, cancer populations, or imaging practices. Patients contributing to later intervals had survived and remained in follow-up, so survivor selection may influence temporal associations. Selecting the most severe finding within each interval may favor detection of abnormalities in patients undergoing more frequent examinations. Adjustment for follow-up duration may only partially account for these differences in detection opportunities. Second, baseline windows were tested only for CT and only within the range of examination timing seen in this cohort. Third, phenotypes taken from reports depend on the completeness and quality of clinical documentation. Undocumented findings were not counted as normal, but incomplete reporting can still reduce evaluability. Fourth, decline in resting LVEF was defined as any decrease from baseline, which does not account for measurement variability. Future studies may use a clinically meaningful threshold instead. Fifth, interobserver agreement was assessed in only 15 patient-intervals (55 CT examinations), which limits precision, especially for rare findings. Finally, the code starts from the interval-level classifications made by the readers. It verifies data-processing rules and reproduces results from the recorded classifications but cannot independently validate the underlying image and report interpretations.

Future work could extend the framework with quantitative cardiovascular imaging, automated cardiac segmentation and calcium scoring, radiomics, cardiac substructure dosimetry, and extraction of findings from clinical reports with language models. These methods may make phenotype assessment more objective and reduce manual abstraction while keeping the same baseline and evaluability rules. External validation in multicenter cohorts and in other patients receiving thoracic radiotherapy, such as those with breast cancer or lymphoma, is needed to establish the framework’s wider applicability.

## Conclusions

Routine clinical examinations offer a valuable opportunity to study cardiovascular changes after cancer treatment. The proposed framework provides a structured and reproducible way to combine heterogeneous multimodality cardiovascular findings. Baseline selection and evaluability affected observed frequencies, while pericardial effusion associations were particularly sensitive to modality choice. With standardized definitions, practical recommendations, and reusable resources, it supports consistent, transparent, and reproducible longitudinal cardio-oncology research. Evaluation in independent multicenter cohorts is needed to establish its wider applicability.

## Supporting information

Data abstraction template and coding form

Synthetic longitudinal dataset

Analysis code and computational reproducibility package

Model estimates across analytical scenarios

## Data Availability

The supplementary methods, abstraction template, synthetic dataset, analysis code, and model estimates accompany this article (Additional files 1-5) and are publicly available in Zenodo (version 1.0.0, https://doi.org/10.5281/zenodo.25701137). The coded source study dataset is restricted to protect participant confidentiality and is available from the corresponding authors on reasonable request, subject to institutional approval and a data use agreement.

## Availability and requirements

- **Project name:** Longitudinal multimodality cardiovascular phenotyping framework (code in Additional file 4)
- **Project home page:** https://doi.org/10.5281/zenodo.25701137
- **Version and release date:** 1.0.0, 28 Dec 2026. Archived version: 10.5281/zenodo.25701137
- **Operating system(s):** platform independent
- **Programming language:** Python 3.13
- **Other requirements:** NumPy, SciPy and pandas; openpyxl to convert the abstraction template
- **License:** MIT (Additional file 4, software); CC BY 4.0 (Additional files 1–3 and 5)
- **Any restrictions on use by non-academics:** none for the independently developed software; patient-level data are available only under a data use agreement

## List of abbreviations

AC1: Gwet’s first-order agreement coefficient
CI: confidence interval
CT: computed tomography
ECG: electrocardiography
FDR: false discovery rate
GEE: generalized estimating equations
GRRAS: Guidelines for Reporting Reliability and Agreement Studies
IPW: inverse-probability-of-observation weighting
IQR: interquartile range
LV: left ventricular
LVEF: left ventricular ejection fraction
MHD: mean heart dose
MPI: myocardial perfusion imaging
NSA: negative specific agreement
OR: odds ratio
PA: pulmonary artery
PABAK: prevalence- and bias-adjusted kappa
PACS: picture archiving and communication system
PET: positron emission tomography
PSA: positive specific agreement
RECORD: REporting of studies Conducted using Observational Routinely-collected health Data
RV: right ventricular
SCCT/STR: Society of Cardiovascular Computed Tomography/Society of Thoracic Radiology
STROBE: Strengthening the Reporting of Observational Studies in Epidemiology
V20/V30: heart volume receiving at least 20/30 Gy

## Declarations

### Ethics approval and consent to participate

The study was conducted in accordance with the Declaration of Helsinki and approved by the West Virginia University Institutional Review Board (protocol 2308839854; approved 9 January 2024). The requirement for informed consent was waived because of the retrospective design. Analyses used a coded dataset without direct identifiers.

### Consent for publication

Not applicable.

### Availability of data and materials

The supplementary methods, abstraction template, synthetic dataset, analysis code, and model estimates accompany this article (Additional files 1–5) and are publicly available in Zenodo (version 1.0.0, https://doi.org/10.5281/zenodo.25701137). The coded source study dataset is restricted to protect participant confidentiality and is available from the corresponding authors on reasonable request, subject to institutional approval and a data use agreement.

### Authors’ contributions

Conceptualization, T.N., V.S. and M.F.H.; methodology, T.N., V.S., J.A.S., P.M.L. and M.F.H.; validation, T.N., V.S., J.A.S., L.Z. and M.F.H.; formal analysis, T.N. and V.S.; investigation, T.N., V.S. and M.F.H.; resources, P.M.P.; data curation, T.N., V.S., J.A.S. and P.M.L.; software, T.N. and L.Z.; writing—original draft preparation, T.N., V.S., J.A.S. and P.M.L.; writing—review and editing, all authors; visualization, T.N.; supervision, V.S., P.M.P. and M.F.H.; project administration, T.N. and V.S.; funding acquisition, V.S. All authors reviewed and approved the final manuscript.

## Acknowledgements

We acknowledge the West Virginia Clinical and Translational Science Institute and Tyler McGaughey for assistance with imaging file extraction, anonymization, and secure institutional repository deposition.

## Use of AI-assisted technologies statement

ChatGPT (GPT-6.2, OpenAI) assisted with language editing to improve clarity and readability. Authors reviewed all outputs and take full responsibility for the scientific content and integrity of the manuscript.

## Additional files

**Additional file 1** (DOCX). Supplementary methods. S1, cardiovascular phenotype dictionary; S3, temporal harmonization and examination assignment rules; S4, multimodality consolidation and discordance algorithm; S7, quality-control and reproducibility checklist; S8, implementation guide; S9, STROBE, RECORD and GRRAS checklists; Figure S1, agreement coefficients for 10 CT phenotypes; Figure S2, pericardial effusion estimates under each scenario.

**Additional file 2** (XLSX). S2, abstraction template and coding form. Sheets for the patient, examination, baseline and phenotype levels, ECG classification log and quality-control log, with drop-down lists and built-in checks.

**Additional file 3** (XLSX). S5, synthetic longitudinal dataset. Data for 60 simulated patients, including examinations and interval-level phenotype codes in the input format used by Workflow A, with expected outputs. No record describes a study patient.

**Additional file 4** (ZIP). S6, code. Workflow A runs the framework on the synthetic dataset and checks the outputs against reference values; a conversion script, tested on a filled example template, exports a completed Additional file 2 to the input format. Workflow B reproduces every analysis of the source study and of this paper from the restricted-access dataset and compares 954 published values and 55 values of this paper automatically.

**Additional file 5** (XLSX). S10, model refitting. All estimates by scenario, with nominal P values and within-scenario and fixed-family q values.

