## Supplementary methods for "From Routine Care to Longitudinal Multimodality Cardiovascular Phenotyping After Thoracic Radiotherapy: A Methodological Framework"

Additional file 1

Supplementary S1, S3, S4, S7, S8 and S9, and Supplementary Figures S1 and S2

### Contents

| **Item** | **Title** | **Location** |
| --- | --- | --- |
| S1 | Cardiovascular phenotype dictionary | This file |
| S2 | Abstraction template and coding form | Additional file 2 (XLSX) |
| S3 | Temporal harmonization and examination assignment rules | This file |
| S4 | Multimodality consolidation and discordance algorithm | This file |
| S5 | Synthetic longitudinal dataset | Additional file 3 (XLSX) |
| S6 | Code: synthetic demonstration workflow and restricted-data reproduction workflow | Additional file 4 (ZIP) |
| S7 | Quality-control and reproducibility checklist | This file |
| S8 | Implementation guide | This file |
| S9 | STROBE, RECORD and GRRAS checklists | This file |
| S10 | Model refitting: all estimates by scenario | Additional file 5 (XLSX) |
| Figure S1 | Agreement coefficients for 10 CT phenotypes | This file |
| Figure S2 | Pericardial effusion estimates under each scenario | This file |

References cited in this file are listed at the end. Main-text tables and figures are cited as Table 1–6 and Figure 1–4.

### S1. Cardiovascular phenotype dictionary

Each phenotype is defined by its source modality, measurement, threshold, rule for change and baseline requirement. The definitions are those of the source study [1]. Every follow-up assessment is compared with the baseline examination of the same modality (S3) and coded as unchanged (0), new or worsened (1) or improved (2). For analysis, 1 is positive and 0 or 2 is negative. Abnormalities present at baseline count only when they worsen according to the phenotype-specific rule, so pre-existing disease alone is not a positive finding. A phenotype is evaluable in a patient-interval only when a qualifying examination exists, the baseline requirement is met and the finding is documented in an assessable form.

**Table S1a.** Phenotypes analyzed longitudinally.

| **Domain** | **Phenotype** | **Source** | **Definition and rule for new or worsened** | **Baseline needed** | **Role in source study** |
| --- | --- | --- | --- | --- | --- |
| Pericardial | Pericardial effusion | CT, echo | New or increased pericardial fluid compared with baseline. Positive if either CT or echocardiography shows new or worsened effusion (most severe new or worsening finding across modalities; S4). | CT or echo | Modeled |
|  | Pericardial thickening | CT | Pericardial thickness >2 mm or visually abnormal thickening [2]. | CT | Descriptive (<5 positive) |
| Myocardial | Decline in resting LVEF | Echo; resting MPI if echo LVEF not evaluable | Any decrease in resting LVEF from baseline, without a prespecified minimum change. Reported ranges are assigned the midpoint. Stress LVEF is not used. | Echo (or MPI) LVEF | Modeled |
|  | Global hypokinesis | Echo | Diffuse reduction in LV wall motion reported on echocardiography. | Echo | Descriptive (<5 positive) |
|  | Regional wall motion abnormality | Echo | New or worsening regional wall motion abnormality. | Echo | Descriptive (<5 positive) |
|  | Diastolic dysfunction | Echo | New or worsening diastolic dysfunction of any grade. | Echo | Unadjusted model (<10 positive) |
|  | LV dilation | Echo | LV enlargement reported on echocardiography. | Echo | Descriptive (<5 positive) |
|  | Cardiomegaly | CT | Cardiothoracic ratio >0.5 or radiologist interpretation of cardiomegaly [3]. | CT | Modeled |
| Coronary | Coronary calcification progression | CT | New or visually increased coronary calcification compared with the baseline visual grade (none, mild, moderate, severe), including progression within the severe grade in patients with severe baseline calcification, assessed by direct side-by-side visual comparison with the baseline CT [4]. | CT | Modeled |
|  | Perfusion abnormality | MPI | New reversible or fixed perfusion defect compared with baseline MPI; reversible and fixed defects combined. | MPI | Descriptive (sparse follow-up MPI) |
| Valvular | Valvular calcification progression | CT | New or visually increased valvular calcification compared with baseline. | CT | Modeled |
|  | Valvular dysfunction | Echo | Maximum stenosis or regurgitation grade across all valves (MR, AR, AS, MS, TR, PR) compared with the baseline maximum. A new abnormality in another valve counts only if it raises the maximum grade. | Echo | Modeled |
| Great vessel | Thoracic aortic calcification progression | CT | New or visually increased thoracic aortic calcification compared with the baseline visual grade. | CT | Modeled |
| Pulmonary vascular / right heart | Pulmonary artery enlargement | CT | Main PA diameter >29 mm in men or >27 mm in women if not enlarged at baseline, or a further increase if already enlarged [5]. Morphologic measurement, not a diagnosis of pulmonary hypertension. | CT | Modeled |
|  | Pulmonary hypertension | Echo | New or worsened categorical grade (none, mild, moderate, severe) reported by the interpreting cardiologist. No RVSP threshold applied. | Echo | Unadjusted model (<10 positive) |
|  | Increased RV/LV diameter ratio | Contrast CT | New ratio ≥1.0 [6] with a baseline ratio <1.0, or a further increase if the baseline ratio is ≥1.0. Maximal transverse RV and LV diameters on axial images. Noncontrast CT is not evaluable. Morphologic measurement, not a diagnosis of right-heart strain. | Contrast-enhanced CT | Modeled |
| Electrical | Conduction abnormality | ECG | Listed conduction abnormality (Table S1b) absent on the baseline ECG. Persistence of a baseline abnormality is not counted. | ECG | Modeled |
|  | Arrhythmia | ECG | Listed arrhythmia (Table S1b) absent on the baseline ECG, e.g., atrial fibrillation in a patient with premature complexes at baseline. Persistence of a baseline arrhythmia is not counted. | ECG | Modeled |

Thresholds are imaging classification criteria from the cited sources, applied here to heterogeneous clinical chest CT: the pulmonary artery thresholds were derived from noncontrast, ECG-gated CT in a healthy reference population [5], the RV/LV ratio comes from pulmonary embolism risk assessment [6], and the pericardial threshold reflects normal CT pericardial thickness [2]. None was validated as a marker of radiation-associated injury, and none is a clinical diagnosis. The rules for change over time (progression within the severe calcification grade, any decline in resting LVEF, and further enlargement of an already enlarged pulmonary artery or RV/LV ratio) were defined for the source study. Modeled = adjusted logistic GEE model (≥10 positive observations). AR = aortic regurgitation; AS = aortic stenosis; LV = left ventricular; LVEF = LV ejection fraction; MPI = myocardial perfusion imaging; MR = mitral regurgitation; MS = mitral stenosis; PA = pulmonary artery; PR = pulmonic regurgitation; RV = right ventricular; RVSP = RV systolic pressure; TR = tricuspid regurgitation.

**Table S1b.** Written ECG classification lists.

| **Category** | **Counted** | **Not counted** |
| --- | --- | --- |
| Conduction abnormality | Complete or incomplete bundle branch block; fascicular block; atrioventricular block of any degree; other intraventricular or interatrial conduction delay | Sinus bradycardia; sinus tachycardia |
| Arrhythmia | Atrial fibrillation or flutter; supraventricular tachycardia; ventricular arrhythmia; junctional rhythm; premature atrial or ventricular complexes regardless of frequency | Sinus arrhythmia; non-rhythm findings |

ECG findings are abstracted from the official cardiology interpretation as written, then classified with these lists. A finding is new when that type of abnormality was absent on the baseline ECG. Patients without a baseline ECG are not evaluable for new ECG findings. Each entry and its classification are recorded in the ECG log (Additional file 2).

**Table S1c.** Baseline-only variables and variables not analyzed longitudinally.

| **Variable** | **Source** | **Use** | **Reason** |
| --- | --- | --- | --- |
| Coronary artery calcification grade | CT | Baseline only | Reference grade for progression |
| Thoracic aortic calcification grade | CT | Baseline only | Reference grade for progression |
| Valvular calcification grade | CT | Baseline only | Reference for progression |
| Global longitudinal strain | Echo | Not analyzed | Insufficient availability for longitudinal analysis |
| Myocardial thinning in irradiated segments | CT | Not analyzed | Subjective assessment without standardized measurement on nongated CT |
| Abnormal myocardial attenuation | CT | Not analyzed | Nonspecific finding on nongated CT |
| RV dilation | Echo | Baseline only | No new or worsening cases during follow-up |
| Coronary stenosis (%) | Coronary angiography | Baseline only | Insufficient availability for longitudinal analysis |
| Individual valve abnormalities (MR, AR, TR, PR, AS) | Echo | Consolidated | Combined into valvular dysfunction (maximum grade across valves) |
| LVEF with pharmacologic stress | MPI | Not used | Resting or echocardiographic LVEF used instead |
| Reversible vs. irreversible segmental perfusion defect | MPI | Consolidated | Combined into perfusion abnormality |

Source: Supplementary Tables S1 and S2 of the source study [1]. Abbreviations as in Table S1a.

#### General abstraction rules

- Code each modality against its own baseline. When several examinations of one modality fall within an interval, record the most severe finding.
- Record a finding that is not mentioned in a report as not documented (not evaluable), not as normal.
- Grade calcification visually (none, mild, moderate, severe), as recommended for coronary calcium on nongated chest CT [4]. In the source study, CT examinations were nongated and were acquired with heterogeneous protocols, contrast phases and section thicknesses (1–3.75 mm).
- Review CT images directly in the picture archiving and communication system (PACS) and compare each follow-up CT only with the baseline examination, even though earlier examinations are visible, using soft-tissue, vascular and bone windows as appropriate. Keep CT readers unaware of cardiac dosimetry.
- Abstract echocardiography, MPI and ECG findings from finalized clinical interpretations.

### S3. Temporal harmonization and examination assignment rules

**Table S3a.** Rules for time and examination assignment.

| **Element** | **Rule** |
| --- | --- |
| Index date (day 0) | First day of radiotherapy. Every date is converted to days from day 0. Calendar dates are not kept in the analysis dataset. |
| Examination | One distinct examination date within a modality; accession numbers can be used to confirm dates. Two accession numbers on one date within a modality count as one examination. PET/CT counts as CT. |
| Contrast (CT) | Recorded for every CT. Phenotypes that need contrast (RV/LV ratio) use only contrast-enhanced baseline and follow-up CT. |
| Data cutoff | Examinations after the cutoff (31 December 2025 in the source study) are excluded. |
| Baseline | Same modality: the examinations within 182 days before day 0, with the one closest to day 0 as the reference when several are available. If none, the closest earlier examination of that modality. Without a baseline, the phenotype is not evaluable for that patient. In the source study, the baseline CT was a median of 30 days before day 0 (IQR, 13–68), and one patient needed the fallback [1]. Only an examination before day 0 can serve as baseline; without one, the phenotype is not evaluable for that patient. |
| At risk | Intervals are listed in Table S3b. Follow-up ends at death, last documented follow-up or the data cutoff, whichever comes first. A patient-interval is at risk if the patient is alive and under follow-up at the start of the interval. |
| Follow-up time in an interval | Days from the start of the interval to the earlier of its end and the end of follow-up, divided by 365.25. A minimum of 1 day was assigned before logarithmic transformation. Its logarithm is a model covariate (opportunity for examination). |
| Time feasibility | Values that a patient could not have reached by the cutoff are removed. |
| Several examinations in one interval | The most severe finding relative to baseline is recorded, so the interval shows whether change from baseline was documented at any time during it. |

**Table S3b.** Follow-up intervals and assigned times.

| **Interval** | **Code** | **Days from day 0** | **Time in models (years)** |
| --- | --- | --- | --- |
| 0–6 months | 0 | 0–182 | 0.25 |
| 6–12 months | 1 | 183–365 | 0.75 |
| 1–2 years | 2 | 366–730 | 1.5 |
| 2–5 years | 3 | 731–1,826 | 3.5 |
| >5 years | 4 | ≥1,827 | 6.0 (7 years, 8 years and patient-specific times examined in the source study [1]) |

In the worked example (Table S3c), follow-up time is 0.50, 0.50, 1.00, 3.00 and 0.34 years in intervals 0–4. All five intervals are at risk. Echocardiographic phenotypes are evaluable in interval 1 only, and ECG phenotypes in interval 2 only. In intervals without an examination of a modality, that modality's phenotypes are not evaluable.

**Table S3c.** Worked example (hypothetical patient P01, not a record in Additional file 3; alive; 1,950 days from day 0 to the end of data collection).

| **Examination** | **Day** | **Assignment** |
| --- | --- | --- |
| Echocardiogram | −40 | Echo baseline (within 182 days) |
| CT, contrast-enhanced | −21 | CT baseline and contrast-enhanced CT baseline |
| ECG | −15 | ECG baseline |
| CT, noncontrast | 57 | Interval 0; not evaluable for RV/LV ratio |
| CT, contrast-enhanced | 214 | Interval 1 |
| Echocardiogram | 300 | Interval 1 |
| ECG | 410 | Interval 2 |
| CT, contrast-enhanced | 1,020 | Interval 3 |
| CT, noncontrast | 1,900 | Interval 4 |
| CT, contrast-enhanced | 1,980 | Excluded: after the end of data collection |

### S4. Multimodality consolidation and discordance algorithm

Two phenotypes are assessed by more than one modality: pericardial effusion (CT and echocardiography) and decline in resting LVEF (echocardiography and resting MPI). Findings are classified within each modality first and then combined by fixed rules. The contributing modality is kept for every observation.

1. **Classify within each modality.** Code each modality against its own baseline: 0 = unchanged, 1 = new or worsened, 2 = improved, or not evaluable. Use the most severe finding among that modality's examinations in the interval.
2. **Dichotomize.** For each modality, positive = code 1; negative = code 0 or 2. Improvement is therefore never ranked above new or worsened change.
3. **Pericardial effusion.** Record the most severe new or worsening finding across modalities: the interval is positive if either CT or echocardiography is positive (for example, echo new or worsened and CT unchanged gives positive), negative if every evaluable modality is negative, and not evaluable if neither modality is evaluable. Record the source as CT, echo or CT + echo.
4. **Decline in resting LVEF.** Use echocardiography if it is evaluable in the interval; otherwise use resting MPI. Never use stress LVEF. Record the source.
5. **Discordance.** When both modality-specific comparisons are evaluable and disagree, list the patient-interval as discordant. The consolidated value follows step 3. Report concordance as in Table S4a.
6. **Single-modality analyses.** Restrict them to patient-intervals included in the consolidated analysis. This limits differences in the underlying eligible population but does not remove differences in which intervals each modality could evaluate or in the patients contributing.

```
pos(c) = 1 if c == 1 else 0                         # 0 unchanged, 1 new/worsened, 2 improved
for each patient p and interval k:
    eff = [pos(code(p, k, m)) for m in (CT, Echo) if evaluable(p, k, m)]
    effusion(p, k)   = (1 if 1 in eff else 0) if eff else NA
    lvef(p, k)       = pos(code(p, k, Echo)) if evaluable(p, k, Echo)
                       else pos(code(p, k, MPI_rest)) if evaluable(p, k, MPI_rest) else NA
    source_eff(p, k) = modalities contributing a positive value, else all evaluable modalities
    source_lvef(p, k) = Echo if evaluable(p, k, Echo) else MPI_rest   # echo used whenever evaluable
    discordant(p, k) = len(eff) == 2 and eff[0] != eff[1]
```

Implemented in construct() in framework.py (Additional file 4, workflow A), which operates on dichotomized values.

**Table S4a.** Sources and concordance of pericardial effusion.

| **Category** | **Patient-intervals** |
| --- | --- |
| Positive observations of the consolidated phenotype (of 262 evaluable) | 82 |
| Positive on CT alone (echo negative or not evaluable) | 71 |
| Positive on CT and echo | 6 |
| Positive on echo alone | 5 |
| Both modality-specific comparisons evaluable | 58 |
| Concordant | 40 (69.0%) |

The same consolidation rule was used in the source study [1], which reported 79/263 in its primary analysis. Additional data quality checks identified discrepancies in the original classifications, resulting in 82 positive observations among 262 evaluable patient-intervals (CT 77/261, echocardiography 11/59). The source-study values are reproduced unchanged in the reproduction workflow (Additional file 4, workflow B, folders 01–12), and the corrected values are used in this paper.

**Table S4b.** Consolidated and single-modality estimates.

| **Analysis** | **Patients** | **Obs.** | **Positive** | **OR per year (95% CI)** | **OR per 10 Gy MHD (95% CI)** |
| --- | --- | --- | --- | --- | --- |
| Pericardial effusion, consolidated (rule above) | 84 | 262 | 82 | 1.03 (0.86–1.23) | 1.81 (1.13–2.89) |
| CT component only | 83 | 261 | 77 | 0.98 (0.81–1.19) | 1.61 (1.00–2.59) |
| Echocardiography component only | 38 | 59 | 11 | 2.33 (1.47–3.71) | 2.90 (1.16–7.21) |
| Decline in resting LVEF, echocardiography only | 34 | 56 | 24 | 0.79 (0.51–1.23) | 3.89 (1.28–11.85) |

Adjusted ORs from logistic GEE models. The consolidated row is computed in workflow B (Additional file 4). The other rows are from Supplementary Table S11 of the source study [1], except the time estimate for decline in resting LVEF, which is from the present study (Additional file 5). Single-modality analyses are restricted to patient-intervals in the primary analysis. All 24 positive observations for decline in resting LVEF came from echocardiography. MHD = mean heart dose; Obs. = observations.

### S7. Quality-control and reproducibility checklist

This is the recommended checklist for future implementations of the framework: each check is run at the step where the error can arise, and every flag is kept in a log with its resolution.

**Table S7a.** Quality-control checks.

| **No.** | **Step** | **Check** | **How** | **Recorded in** |
| --- | --- | --- | --- | --- |
| 1 | 2 | Date–accession reconciliation | Compare examination dates with accession numbers where available; merge entries that are one examination; resolve count discrepancies against source records | QC log |
| 2 | 2 | Duplicate examinations | Same patient, modality and day listed more than once | Exam inventory (check column); QC log |
| 3 | 2 | Data cutoff | Examinations after the cutoff excluded | Exam inventory (exclusion reason) |
| 4 | 3 | Interval assignment | Interval recomputed from days; conflicts with recorded interval resolved | Exam inventory (calculated); QC log |
| 5 | 3, 7 | Time feasibility | Values a patient could not have reached by the cutoff removed | QC log |
| 6 | 4 | ECG classification | Every finding as entered classified with the written lists (Table S1b) | ECG log |
| 7 | 4 | Phenotype–modality pair | Each coded pair exists in the dictionary | Follow-up sheet (check column) |
| 8 | 5 | Baseline rule | Codes without a same-modality (or contrast-enhanced) baseline set to not evaluable | Analysis log (rule exclusions) |
| 9 | 5 | Baseline reconciliation | Recorded baseline day compared with the closest included pre-treatment examination of that modality in the exam inventory (closest contrast-enhanced CT for the contrast baseline); conversion stops on any mismatch | Template converter (Additional file 4) |
| 10 | 6, 7 | Code–examination link | Each code has an included examination of that modality in the interval | Follow-up sheet (check column) |
| 11 | 7 | Source verification | Outliers and implausible values reviewed against source records | QC log |
| 12 | 7 | Adjudication | Flags needing judgment adjudicated by a supervising reader | QC log (adjudicated by) |

**Table S7b.** Reproducibility items.

| **No.** | **Item** | **This study** |
| --- | --- | --- |
| R1 | Coded analysis dataset without direct identifiers; dates stored as days from day 0 | Yes |
| R2 | Data dictionary for every variable | Yes |
| R3 | ECG classifications recorded with the written lists | Yes |
| R4 | Analysis code under version control; fixed random seeds | Bootstrap seed 2026; synthetic data seed 20260101 |
| R5 | One command re-runs all analyses, compares results with published values automatically and returns a failing exit status on any difference | 954 source-study values and 55 methods-paper values; 0 differences; a corrupted reference value fails |
| R6 | Models refitted with independently written estimation code against a prespecified tolerance; every fit checked for convergence, full rank and finite estimates | 117 of 117 within 1 × 10⁻⁶ (largest coefficient difference 7.9 × 10⁻⁹); all 926 fits converged with finite estimates |
| R7 | Software versions recorded and pinned | Python 3.13.18, NumPy 2.5.3, SciPy 1.18.1, pandas 3.0.5, openpyxl 3.1.5; code version 1.0.0 |
| R8 | Synthetic demonstration with reference outputs | Additional files 3 and 4 (workflow A) |
| R8a | Input validation before processing (schema, unique keys, cross-file consistency, finite and plausible values); results independent of record order | Validators in both workflows; 45 workflow A tests and 22 workflow B validator tests |
| R8b | Release gate covering tests, demonstration, conversion, verification and package content | validate_release.py (Additional file 4) |
| R9 | Access conditions for patient-level data stated | Available from the corresponding author under a data use agreement and institutional approval |

### S8. Implementation guide

This guide describes how to apply the framework at another institution or to another population. The files referred to are the abstraction template (Additional file 2), the synthetic dataset (Additional file 3) and the code (Additional file 4).

#### 1. Preparation

- Obtain institutional review board approval and decide on access conditions for patient-level data before abstraction. Store the data on institution-approved storage. Keep the key that links study IDs to medical record numbers separately.
- Define the cohort by diagnosis and treatment, not by the availability of follow-up examinations.
- Fix day 0, the data cutoff, the modalities, the dose metrics and the clinical covariates before outcome abstraction.
- Review the phenotype dictionary (S1) and adapt it if needed (section 5). Record the version used.

#### 2. Team

| **Role** | **Tasks** |
| --- | --- |
| CT reader | Classifies CT phenotypes from the images against baseline. In the source study, a diagnostic radiology resident under the supervision of a fellowship-trained cardiothoracic radiologist; about 10–15 minutes per CT examination. |
| Report abstractor | Abstracts echocardiography, MPI and ECG findings from finalized reports and classifies ECG findings with the written lists. |
| Supervising reader | Adjudicates uncertain cases and QC flags that need judgment. |
| Analyst | Converts the completed template with convert_template.py, runs the code and reviews the logs. Can develop and test the code on the synthetic dataset without access to patient data. |

#### 3. Workflow

| **Order** | **Task** | **Template sheet** | **Framework step** |
| --- | --- | --- | --- |
| 1 | Enter one row per patient: age, sex, stage, treatment, dose metrics, vital status, days to death or end of data collection | Patients | 1 |
| 2 | List every examination with modality, day, accession and contrast; reconcile and exclude after cutoff | Exam inventory | 2 |
| 3 | Enter the baseline examination day for each modality and the baseline findings | Baseline | 5 |
| 4 | Code each phenotype in each interval against its same-modality baseline, one row per modality | Follow-up | 4–6 |
| 5 | Log every ECG classification and every QC flag as it arises | ECG log; QC log | 4, 7 |
| 6 | Resolve cells marked for checking; adjudicate flags | All | 7 |
| 7 | Convert the completed template with convert_template.py (Additional file 4), which writes the CSV files in the layout of Additional file 3 | — | 7 |
| 8 | Run run_demo.py --data DIR --out OUTDIR on the converted files (OUTDIR outside the code package); review the QC and exclusion log, evaluability and model outputs | — | 7–8 |

#### 4. Practical tips

- Record contrast enhancement for every CT and keep exact days, so that phenotypes needing contrast and redefined intervals can be handled later.
- Code each modality separately and let the code combine them (S4). Combining by hand removes the information needed for concordance and single-modality analyses.
- Record the days of the examinations reviewed for each code ("Days of examinations reviewed"), so the code can check that each is an eligible examination of the interval.
- Enter not evaluable (NA) when a finding is not documented or no qualifying examination exists. Do not enter 0.
- Log recodes when they are made, not afterwards.
- Run the code early on a small set of patients to find layout errors before abstraction is complete.

#### 5. Adapting the framework

Some rules protect the validity of the outcome and should be kept in any application. Other decisions depend on the setting and can be changed, provided the change is prespecified, documented and, where it may matter, examined in a sensitivity analysis (as in Table 4 and Figure 4).

**Table S8a.** Essential safeguards and adaptable decisions.

| **Type** | **Rule or decision** | **Reason** |
| --- | --- | --- |
| Essential safeguard | A missing examination or undocumented finding is not evaluable, never negative | Coding missing as negative adds assumed negative outcomes, lowers frequencies and gives apparently greater precision (Table 4, Figure 4) |
| Essential safeguard | Change is judged against an appropriate reference: a same-modality baseline, or the closest earlier examination when the rule requires one | Without a reference, findings present before treatment may be counted as new |
| Essential safeguard | Every phenotype has a written operational definition (modality, threshold, change rule, baseline requirement) | Allows the outcome to be reproduced and compared across studies |
| Essential safeguard | Evaluable and at-risk denominators are reported for each phenotype, modality and interval | Shows how much of the at-risk follow-up the outcome represents |
| Essential safeguard | Modality-specific classifications and the contributing modality are kept for each observation | Allows single-modality, concordance and sensitivity analyses |
| Adaptable decision | Baseline window | Depends on how close to treatment imaging is usually acquired |
| Adaptable decision | Interval boundaries | Should follow the clinical surveillance schedule and research question |
| Adaptable decision | Phenotype thresholds | May follow local practice or newer guidelines |
| Adaptable decision | Consolidation rules | Depend on the modalities available and which is considered the reference for a process |
| Adaptable decision | Model eligibility threshold | Depends on cohort size and the number of positive observations |

**Table S8b.** Adapting the framework to other settings.

| **Change** | **What to edit** | **What to keep** |
| --- | --- | --- |
| Other thoracic cancers (e.g., breast cancer, lymphoma, esophageal cancer) | Day 0, cohort definition, dose metrics | Same-modality baseline, evaluability rules, logs |
| Different follow-up schedule | Update START, MID and the interval list in the template. Adjust BASELINE_WINDOW if needed. If the number of intervals changes, also update the code that validates and loops over intervals. | At-risk definition; follow-up time in interval |
| Add or remove phenotypes | PHENOTYPES in framework.py; Lists sheet of the template; dictionary (S1) | Written definition with modality, threshold, change rule and baseline requirement |
| Add a modality (e.g., cardiac MRI) | Modality lists; phenotype entries; consolidation rule if it assesses a process already covered | Classify within modality first, then consolidate |
| Smaller cohorts | Model eligibility threshold (≥10 positive observations in the source study) | Report evaluable denominators and non-modeled phenotypes |

#### 6. Reporting

- Report the items in Table 6 of the main text, with evaluability by modality and interval (as in Figure 2).
- Describe outcomes as the frequency of change relative to baseline, not as incidence.
- When a decision is changed, report its effect on frequencies, evaluable samples and key estimates (as in Table 4 and Figure 4). Distinguish reasonable alternatives from analyses that remove a safeguard.
- For agreement, report positive and negative specific agreement and the number of positive classifications with κ (as in Table 5).

### S9. STROBE, RECORD and GRRAS checklists

Locations refer to sections of the main text unless stated otherwise. STROBE items [7] apply to the cohort as an observational study. RECORD items [8] are those added to STROBE for routinely collected data. GRRAS items [9] apply to the interobserver agreement analysis.

**Table S9a.** STROBE items (observational cohort).

| **Item** | **Recommendation (summary)** | **Location** |
| --- | --- | --- |
| 1 | Study design in the title or abstract; informative and balanced summary in the abstract | Title; Abstract |
| 2 | Scientific background and rationale | Introduction |
| 3 | Specific objectives | Introduction (final paragraph) |
| 4 | Key elements of study design | Methods: Source cohort; The framework |
| 5 | Setting, locations and relevant dates, including recruitment, follow-up and data collection | Methods: Source cohort; Step 1 |
| 6 | Eligibility criteria, sources and methods of selection, and methods of follow-up | Methods: Source cohort; Step 1; source study [1] |
| 7 | Outcomes, exposures, predictors, potential confounders and effect modifiers | Methods: Steps 4 and 8; Table 1; S1 |
| 8 | Data sources and methods of assessment | Methods: Source cohort; Steps 2–6; S1; Additional file 2 |
| 9 | Efforts to address potential sources of bias | Methods: Steps 5, 7 and 8 (same-modality baseline, evaluability, inverse-probability-of-observation weighting); Discussion: Evaluability and informative observation |
| 10 | How the study size was arrived at | Methods: Source cohort |
| 11 | Handling of quantitative variables | Methods: Steps 3, 4 and 8 |
| 12 | Statistical methods, including confounding, subgroups and interactions, missing data, loss to follow-up and sensitivity analyses | Methods: Step 8; Evaluation of the framework. No subgroup or interaction analyses were performed |
| 13 | Numbers of individuals at each stage | Results: Examination availability and evaluability; Table 3; source study [1] |
| 14 | Characteristics of participants, missing data for each variable and follow-up time | Methods: Source cohort; Table 3; Figure 2; source study [1] |
| 15 | Outcome events or summary measures | Results; Tables 1 and 4 |
| 16 | Unadjusted and adjusted estimates with their precision, and the confounders adjusted for | Results: Sensitivity of association estimates; Figure 4; Additional file 5; source study [1] |
| 17 | Other analyses | Results: Sensitivity of phenotype frequencies; Interobserver agreement; Computational reproducibility |
| 18 | Key results with reference to the study objectives | Discussion: Principal findings |
| 19 | Limitations, including sources of potential bias or imprecision | Discussion: Limitations and future directions |
| 20 | Cautious overall interpretation | Discussion: Methodological contribution; Evaluability and informative observation |
| 21 | Generalizability | Discussion: Limitations and future directions |
| 22 | Funding and the role of funders | Declarations: Funding |

**Table S9b.** RECORD items.

| **Item** | **Recommendation (summary)** | **Location** |
| --- | --- | --- |
| 1.1 | Type of data used stated in the title or abstract | Abstract (Background, Methods) |
| 1.2 | Geographic region and timeframe stated | Abstract (Methods); Methods: Source cohort |
| 1.3 | Linkage between databases stated | Not applicable: no linkage between separate databases; clinical and dose variables were linked within the study dataset by study ID (Methods: Step 8) |
| 6.1 | Methods of study population selection (codes or algorithms) | Methods: Source cohort; Step 1; source study [1] (386 patients screened against written eligibility criteria; 86 included) |
| 6.2 | Validation of the codes or algorithms used to select the population | Not applicable: eligibility was determined by screening 386 patients against written criteria, not by diagnostic codes or a selection algorithm [1] |
| 6.3 | Flow diagram for linked data | Not applicable. No separate databases were linked. |
| 7.1 | Codes and algorithms for exposures, outcomes, confounders and effect modifiers | Methods: Steps 4 and 8; Table 1; S1; Additional file 2 |
| 12.1 | Extent of access to the database population | Methods: Source cohort |
| 12.2 | Data cleaning methods | Methods: Step 7; S7 |
| 12.3 | Linkage methods and quality evaluation | Methods: Step 8; Table 2 |
| 13.1 | Selection of persons included, with flow | Results: Examination availability and evaluability; Table 3; Figure 2; source study [1] |
| 19.1 | Implications of using data not created for research | Discussion: Evaluability and informative observation; Limitations and future directions |
| 22.1 | Access to protocol, raw data and code | Declarations: Availability of data and materials; Additional files 2–5 |

**Table S9c.** GRRAS items (interobserver agreement).

| **Item** | **Recommendation (summary)** | **Location** |
| --- | --- | --- |
| 1 | Agreement study identified in title or abstract | Abstract (Methods, Results) |
| 2 | Measurement or classification of interest described | Methods: Evaluation, Interobserver agreement; S1 |
| 3 | Subject population specified | Methods: Source cohort; Interobserver agreement |
| 4 | Rater population specified | Methods: Source cohort; Interobserver agreement |
| 5 | Prior knowledge and rationale | Methods: Interobserver agreement |
| 6 | Sample size and numbers of raters, subjects and replicates | Methods: Interobserver agreement |
| 7 | Sampling method | Methods: Interobserver agreement (random selection covering all five intervals) |
| 8 | Rating process, including blinding and available information | Methods: Source cohort; Interobserver agreement |
| 9 | Independence of ratings | Methods: Interobserver agreement |
| 10 | Statistical analysis | Methods: Interobserver agreement |
| 11 | Actual numbers of raters, subjects and replicates | Results: Interobserver agreement; Table 5 |
| 12 | Characteristics of raters and subjects | Methods: Source cohort; Interobserver agreement |
| 13 | Estimates with statistical uncertainty | Table 5; Figure S1 |
| 14 | Practical relevance | Discussion: Practical recommendations |
| 15 | Detailed results | Table 5; Figure S1; Additional file 4 (workflow B, folder 13_methods_paper) |

### Figure S1. Agreement coefficients for 10 CT phenotypes

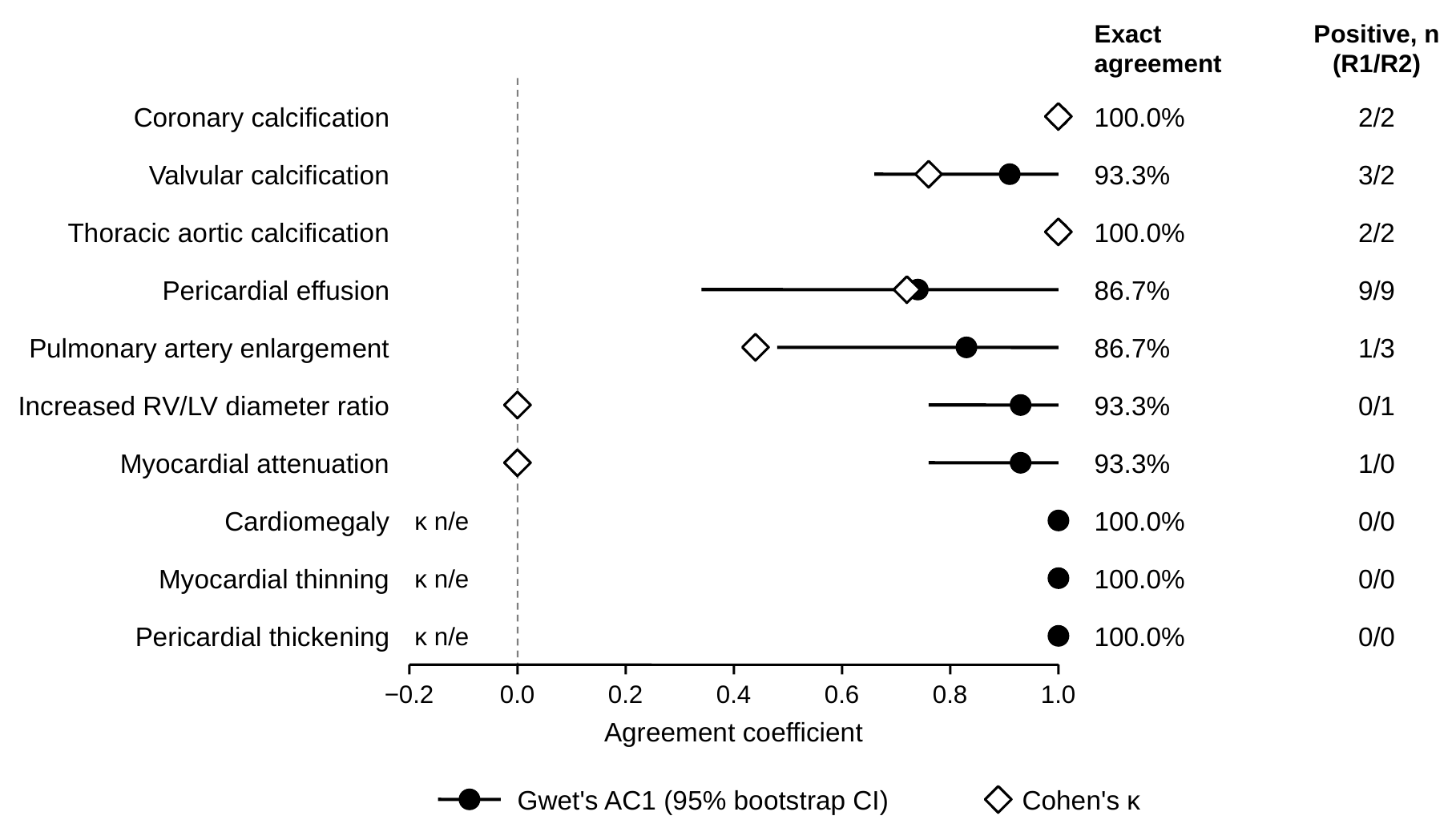

**Figure S1.** Interobserver agreement for 10 CT phenotypes. Two readers (R1, fellowship-trained cardiothoracic radiologist; R2, primary reader) independently classified each phenotype against baseline in 15 patient-intervals (55 CT examinations). Circles show Gwet's AC1 [10] with 95% bootstrap confidence intervals (5,000 resamples of cases); diamonds show Cohen's κ. Exact agreement and the number of positive classifications by each reader are shown on the right. κ was not estimable (n/e) when neither reader made a positive classification. For phenotypes with one or two positive classifications, κ was 0 or 1 despite high exact agreement; positive and negative specific agreement are given in Table 5. Myocardial attenuation and myocardial thinning were rated for agreement but not analyzed longitudinally (Table S1c).

### Figure S2. Pericardial effusion estimates under each scenario

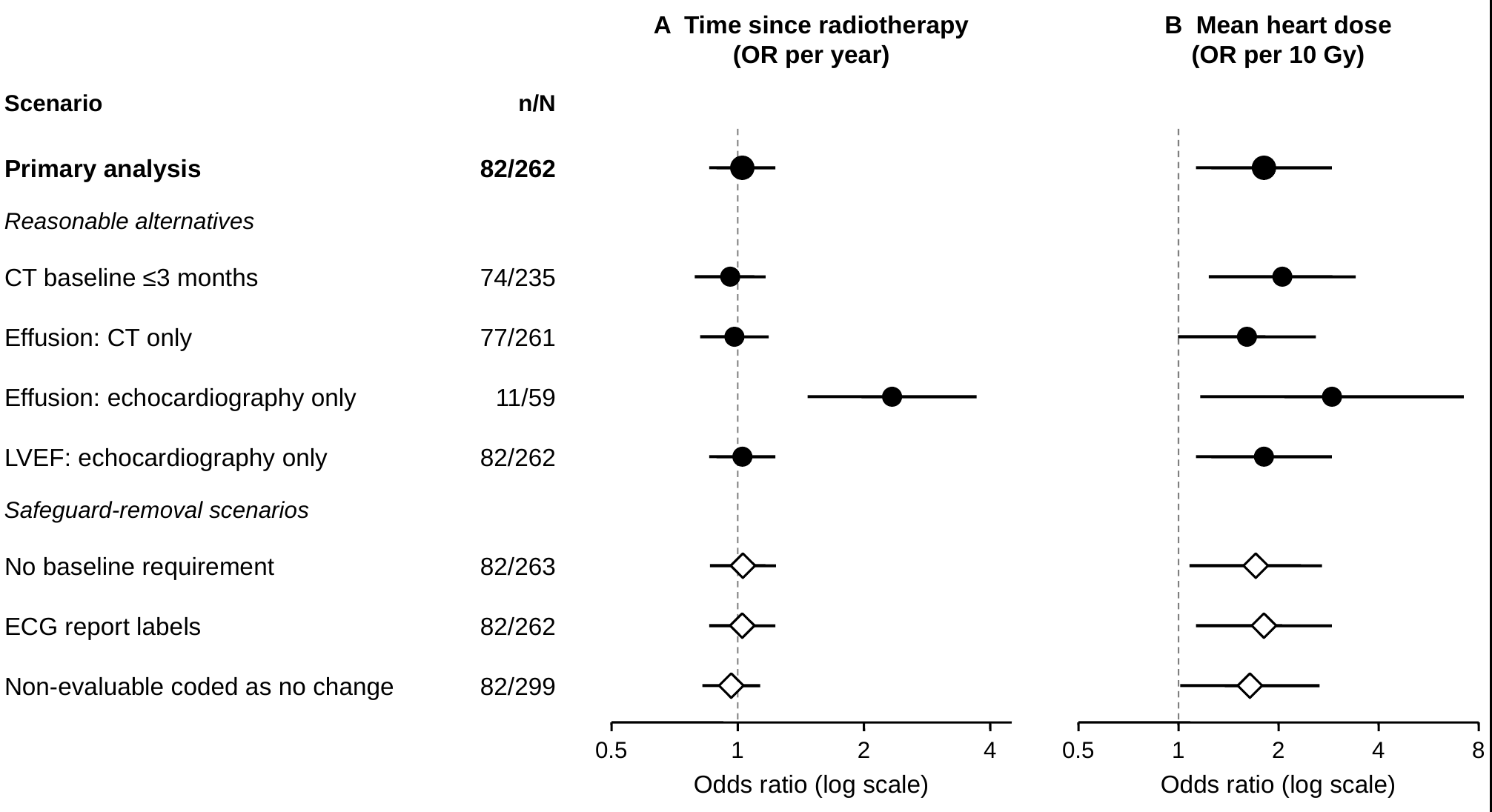

**Figure S2.** Adjusted odds ratios with 95% confidence intervals for pericardial effusion in the primary analysis and the seven alternative scenarios (A, time since radiotherapy, per year; B, mean heart dose, per 10 Gy). Models as in the source study [1]. The number of positive intervals and patient-intervals included in each model is shown with each scenario. Filled circles show the primary analysis (larger marker, bold label) and the reasonable alternatives; open diamonds show safeguard-removal scenarios. The dashed line marks an odds ratio of 1. The effusion data were unchanged by the LVEF and ECG scenarios. All estimates are given in Additional file 5.

### Abbreviations

AC1, Gwet's first-order agreement coefficient; CI, confidence interval; CT, computed tomography; ECG, electrocardiography; Echo, echocardiography; GEE, generalized estimating equations; GRRAS, Guidelines for Reporting Reliability and Agreement Studies; IQR, interquartile range; LV, left ventricular; LVEF, left ventricular ejection fraction; MHD, mean heart dose; MPI, myocardial perfusion imaging; NA, not evaluable; OR, odds ratio; PA, pulmonary artery; PET, positron emission tomography; QC, quality control; RECORD, REporting of studies Conducted using Observational Routinely-collected health Data; RV, right ventricular; STROBE, Strengthening the Reporting of Observational Studies in Epidemiology.
