## Supplementary material for "From Routine Care to Longitudinal Multimodality Cardiovascular Phenotyping After Thoracic Radiotherapy: A Methodological Framework": Analysis code and computational reproducibility package: convert_template.py

```
"""Convert a completed abstraction template (Additional file 2) into the input files read by run_demo.py.

Usage:  python convert_template.py completed_template.xlsx OUTPUT_DIR
        python run_demo.py --data OUTPUT_DIR --out RESULTS_DIR

Columns are located by their header names in row 3 of each sheet, not by position. A required header that is
missing, renamed or repeated stops the conversion. Column mapping (template header -> CSV column):
  Patients        Study ID -> id; Age at day 0 (years) -> age; Sex -> female (Female = 1, Male = 0);
                  Mean heart dose (Gy) -> mhd_gy; Vital status -> died (Died = 1, Alive = 0);
                  Days from day 0 to the end of follow-up -> fu_days
  Exam inventory  Study ID -> id; Modality -> modality (PET/CT -> CT); Days from day 0 -> day;
                  Contrast-enhanced (CT) -> contrast (Yes -> Y, No -> N); Accession (reconciled) -> accession;
                  only rows with Included = Yes are exported
  Follow-up       Study ID -> id; Interval (0–4) -> interval; Phenotype -> phenotype;
                  Modality -> modality (Contrast CT -> CT); Code -> code (NA or blank -> blank = not documented);
                  Days of examinations reviewed -> exam_days (checked against the inventory by run_demo.py)
  Baseline        checked only: each baseline day must be a whole number before day 0 and must equal the closest
                  included pre-treatment examination of that modality in the exam inventory (for the contrast CT
                  column, the closest contrast-enhanced CT); a modality left blank must have no pre-treatment
                  examination. The analysis itself always recomputes the baseline from the exam inventory, so this
                  check confirms that the abstractor coded against the same examination
The grey example rows of the blank template (Study ID P01 with the template's example note) and rows without a
Study ID are skipped. Unrecognized categories, missing required values and non-whole-number days stop the
conversion with a list of the cells to correct. Output is written only when the whole workbook converts without
errors (all files are written together), so a failed conversion never leaves partial files. Further checks are
applied by framework.validate() when run_demo.py reads the files.
"""
import math
import os
import shutil
import sys
import tempfile
import openpyxl
import pandas as pd

HEADER_ROW, FIRST = 3, 4
REQUIRED = {
    'Patients': ['Study ID', 'Age at day 0 (years)', 'Sex', 'Mean heart dose (Gy)', 'Vital status',
                 'Days from day 0 to the end of follow-up', 'Notes'],
    'Exam inventory': ['Study ID', 'Modality', 'Days from day 0', 'Accession (reconciled)', 'Contrast-enhanced (CT)', 'Included', 'Notes'],
    'Follow-up': ['Study ID', 'Interval (0–4)', 'Phenotype', 'Modality', 'Code', 'Days of examinations reviewed', 'Notes'],
    'Baseline': ['Study ID', 'Baseline CT: day', 'Baseline contrast CT: day', 'Baseline echo: day', 'Baseline MPI: day',
                 'Baseline ECG: day', 'Notes'],
}
EXAMPLE_NOTES = {'Example row (synthetic). Overwrite or delete.', 'Baseline CT (synthetic example)', 'Synthetic example',
                 'LVEF reported 55–60%: midpoint entered (synthetic example)'}


def blank(v):
    return v is None or str(v).strip() == ''


def whole(v):
    """v as an int if it is a finite whole number (number or numeric text), else None."""
    try:
        x = float(v)
    except (TypeError, ValueError, OverflowError):
        return None
    return int(x) if math.isfinite(x) and x == int(x) and abs(x) <= 10 ** 6 else None


def columns(ws, sheet, errors):
    head = [str(c).strip() if c is not None else '' for c in next(ws.iter_rows(min_row=HEADER_ROW, max_row=HEADER_ROW, values_only=True))]
    idx = {}
    for h in REQUIRED[sheet]:
        n = head.count(h)
        if n != 1: errors.append(f'{sheet}: header "{h}" {"missing or renamed" if n == 0 else "repeated"} in row {HEADER_ROW}')
        else: idx[h] = head.index(h)
    return idx


def rows(ws, idx):
    for n, r in enumerate(ws.iter_rows(min_row=FIRST, values_only=True), FIRST):
        get = lambda h: r[idx[h]] if idx[h] < len(r) else None
        if blank(get('Study ID')):
            continue
        if str(get('Study ID')).strip() == 'P01' and str(get('Notes') or '').strip() in EXAMPLE_NOTES:
            continue
        yield n, get


def convert(xlsx, out):
    wb = openpyxl.load_workbook(xlsx, read_only=True)
    errors = []
    missing = [s for s in REQUIRED if s not in wb.sheetnames]
    if missing: sys.exit(f'CONVERSION STOPPED - sheet(s) missing: {missing}')
    I = {s: columns(wb[s], s, errors) for s in REQUIRED}
    if errors: sys.exit('CONVERSION STOPPED - the template structure was changed:\n' + '\n'.join(errors))
    SEX, VITAL = {'female': 1, 'male': 0}, {'died': 1, 'alive': 0}

    pat = []
    for n, g in rows(wb['Patients'], I['Patients']):
        sex, vit = str(g('Sex') or '').strip().lower(), str(g('Vital status') or '').strip().lower()
        if sex not in SEX: errors.append(f'Patients row {n}: Sex must be Female or Male (found {g("Sex")!r})')
        if vit not in VITAL: errors.append(f'Patients row {n}: Vital status must be Alive or Died (found {g("Vital status")!r})')
        fu = whole(g('Days from day 0 to the end of follow-up'))
        if fu is None: errors.append(f'Patients row {n}: days to the end of follow-up must be a whole number (found {g("Days from day 0 to the end of follow-up")!r})')
        pat.append(dict(id=str(g('Study ID')).strip(), age=g('Age at day 0 (years)'), female=SEX.get(sex),
                        mhd_gy=g('Mean heart dose (Gy)'), fu_days=fu, died=VITAL.get(vit)))
    ex = []
    for n, g in rows(wb['Exam inventory'], I['Exam inventory']):
        inc = str(g('Included') or '').strip().lower()
        if inc not in ('yes', 'no'):
            errors.append(f'Exam inventory row {n}: Included must be Yes or No (found {g("Included")!r})'); continue
        if inc != 'yes':
            continue
        day = whole(g('Days from day 0'))
        if day is None:
            errors.append(f'Exam inventory row {n}: day must be a whole number (found {g("Days from day 0")!r})'); continue
        mod = 'CT' if str(g('Modality')).strip() in ('CT', 'PET/CT') else str(g('Modality')).strip()
        c = g('Contrast-enhanced (CT)')
        con = '' if mod != 'CT' or blank(c) else {'yes': 'Y', 'no': 'N'}.get(str(c).strip().lower(), '?')
        if con == '?': errors.append(f'Exam inventory row {n}: Contrast-enhanced must be Yes or No (found {c!r})'); continue
        a = g('Accession (reconciled)')
        ex.append(dict(id=str(g('Study ID')).strip(), modality=mod, day=day, contrast=con, accession='' if blank(a) else str(a).strip()))
    cd = []
    for n, g in rows(wb['Follow-up'], I['Follow-up']):
        mod = 'CT' if str(g('Modality')).strip() == 'Contrast CT' else str(g('Modality')).strip()
        c = g('Code')
        code = '' if blank(c) or str(c).strip().upper() == 'NA' else str(c).strip()
        days = []
        for x in str(g('Days of examinations reviewed') or '').replace(',', ';').replace(' ', ';').split(';'):
            if x.strip() == '': continue
            v = whole(x)
            if v is None: errors.append(f'Follow-up row {n}: examination day {x!r} is not a whole number')
            else: days.append(str(v))
        cd.append(dict(id=str(g('Study ID')).strip(), interval=g('Interval (0–4)'), phenotype=str(g('Phenotype')).strip(),
                       modality=mod, code=code, exam_days=';'.join(days)))
    # closest included pre-treatment examination per patient and modality (the baseline the analysis will use)
    auto = {}
    for e in ex:
        if e['day'] >= 0: continue
        keys = [(e['id'], e['modality'])] + ([(e['id'], 'CT_contrast')] if e['modality'] == 'CT' and e['contrast'] == 'Y' else [])
        for k in keys: auto[k] = max(auto.get(k, e['day']), e['day'])
    for n, g in rows(wb['Baseline'], I['Baseline']):
        pid = str(g('Study ID')).strip()
        for h, mod in (('Baseline CT: day', 'CT'), ('Baseline contrast CT: day', 'CT_contrast'), ('Baseline echo: day', 'Echo'),
                       ('Baseline MPI: day', 'MPI'), ('Baseline ECG: day', 'ECG')):
            v = g(h); a = auto.get((pid, mod))
            if blank(v):
                if a is not None:
                    errors.append(f'Baseline row {n}: "{h}" is blank, but the exam inventory has a pre-treatment examination on day {a}')
                continue
            day = whole(v)
            if day is None:
                errors.append(f'Baseline row {n}: "{h}" must be a whole number of days (found {v!r})'); continue
            if day >= 0:
                errors.append(f'Baseline row {n}: "{h}" must be before day 0 (found {day}); only an examination before radiotherapy start can be baseline'); continue
            if a is None:
                errors.append(f'Baseline row {n}: "{h}" is day {day}, but the exam inventory has no included pre-treatment examination of this modality')
            elif day != a:
                errors.append(f'Baseline row {n}: "{h}" is day {day}, but the closest pre-treatment examination in the exam inventory is day {a}; recode against that examination or correct the inventory')
    if errors:
        sys.exit('CONVERSION STOPPED - nothing was written; correct these entries in the workbook:\n' + '\n'.join(errors))
    # write all files together: build in a temporary folder, then move into place
    os.makedirs(out, exist_ok=True)
    tmp = tempfile.mkdtemp(dir=out)
    try:
        pd.DataFrame(pat).to_csv(os.path.join(tmp, 'patients.csv'), index=False)
        pd.DataFrame(ex, columns=['id', 'modality', 'day', 'contrast', 'accession']).to_csv(os.path.join(tmp, 'examinations.csv'), index=False)
        pd.DataFrame(cd, columns=['id', 'interval', 'phenotype', 'modality', 'code', 'exam_days']).to_csv(os.path.join(tmp, 'interval_codes.csv'), index=False)
        for f in os.listdir(tmp): os.replace(os.path.join(tmp, f), os.path.join(out, f))
    finally:
        shutil.rmtree(tmp, ignore_errors=True)
    print(f'{len(pat)} patients, {len(ex)} examinations, {len(cd)} interval codes written to {out}')


if __name__ == '__main__':
    if len(sys.argv) != 3:
        sys.exit(__doc__)
    convert(sys.argv[1], sys.argv[2])
```
