## Supplementary material for "From Routine Care to Longitudinal Multimodality Cardiovascular Phenotyping After Thoracic Radiotherapy: A Methodological Framework": Analysis code and computational reproducibility package: framework.py

```
"""Reference implementation of the framework (Figure 1, Steps 1-8) for synthetic or local data.

Inputs (see data/ and Supplementary S2/S5):
  patients.csv           id, age, female (0/1), mhd_gy, fu_days, died (0/1)
                         fu_days = day 0 to death, last documented follow-up or data cutoff, whichever came first
  examinations.csv       id, modality (CT, PET/CT, Echo, MPI, ECG), day (days from day 0), contrast (CT: Y/N), accession
  interval_codes.csv     id, interval (0-4), phenotype, modality, code[, exam_days]
                         = one code per patient, interval, phenotype and contributing modality, already aggregated to the
                         most severe finding within the interval: 0 unchanged, 1 new or worsened, 2 improved,
                         blank/NA = finding not documented. A blank is never converted to 0.
                         exam_days (optional): days of the examinations reviewed for the code, separated by ";".
                         When given, each must be an eligible follow-up examination of that modality in the interval
                         (contrast-enhanced for the RV/LV ratio); otherwise the code is flagged and not evaluable.
                         Codes are interval-level, adjudicated findings; which examination produced a positive code
                         when several were reviewed is documented at abstraction, not inferred by the code.

Processing order: validate() -> build_inventory() -> baselines() -> construct() -> analysis_dataset() -> fit_models().
validate() stops with an InputError listing every problem that would make results unreliable; problems that the
framework handles by rule are written to the QC log instead. Results do not depend on the row order of any input.
"""
import numpy as np
import pandas as pd
from gee import gee_logit
from scipy.stats import norm

# ---------------------------------------------------------------- Step 3: temporal harmonization
START = np.array([0, 183, 366, 731, 1827])              # interval start, days from day 0
MID = np.array([0.25, 0.75, 1.5, 3.5, 6.0])             # time assigned to each interval (years)
INTERVALS = ['0–6 months', '6–12 months', '1–2 years', '2–5 years', '>5 years']
BASELINE_WINDOW = 182                                   # days before day 0; else the closest earlier examination
MODALITIES = ('CT', 'Echo', 'MPI', 'ECG')
MIN_POSITIVE, MIN_CLUSTERS = 10, 10                     # model eligibility
# plausibility limits applied by validate(); values outside them stop processing (nothing is clipped)
LIMITS = dict(age=(0, 120), mhd_gy=(0, 100), fu_days=(0, 36500), exam_day=(-36500, 36500))
EMPTY_IDS = {'', 'nan', 'NaN', 'None', 'none', 'null', 'NULL', '<NA>', 'NA'}


def interval_of(day):
    return int(np.searchsorted(START, day, side='right') - 1) if day >= 0 else -1


# ---------------------------------------------------------------- Step 4: phenotype dictionary (Supplementary S1)
PHENOTYPES = {
    'Pericardial effusion': dict(domain='pericardial', modalities=['CT', 'Echo'], combine='either'),
    'Pericardial thickening': dict(domain='pericardial', modalities=['CT']),
    'Decline in resting LVEF': dict(domain='myocardial', modalities=['Echo', 'MPI'], combine='prefer_first'),
    'Global hypokinesis': dict(domain='myocardial', modalities=['Echo']),
    'Regional wall motion abnormality': dict(domain='myocardial', modalities=['Echo']),
    'Diastolic dysfunction': dict(domain='myocardial', modalities=['Echo']),
    'LV dilation': dict(domain='myocardial', modalities=['Echo']),
    'Cardiomegaly': dict(domain='myocardial', modalities=['CT']),
    'Coronary calcification progression': dict(domain='coronary', modalities=['CT']),
    'Perfusion abnormality': dict(domain='coronary', modalities=['MPI']),
    'Valvular calcification progression': dict(domain='valvular', modalities=['CT']),
    'Valvular dysfunction': dict(domain='valvular', modalities=['Echo']),
    'Thoracic aortic calcification progression': dict(domain='great vessel', modalities=['CT']),
    'Pulmonary artery enlargement': dict(domain='pulmonary', modalities=['CT']),
    'Pulmonary hypertension': dict(domain='pulmonary', modalities=['Echo']),
    'Increased RV/LV diameter ratio': dict(domain='pulmonary', modalities=['CT'], contrast=True),
    'Conduction abnormality': dict(domain='electrical', modalities=['ECG']),
    'Arrhythmia': dict(domain='electrical', modalities=['ECG']),
}
LOG_COLUMNS = ['type', 'step', 'check', 'id', 'modality', 'day_or_interval', 'action', 'phenotype']


class InputError(ValueError):
    """Raised when inputs cannot be processed reliably; the message lists every problem found."""


def _log(rows, typ, step, check, i, mod, dk, action, ph=''):
    rows.append((typ, step, check, i, mod, dk, action, ph))


def _need(df, name, cols, errors):
    miss = [c for c in cols if c not in df.columns]
    if miss: errors.append(f'{name}: missing column(s) {", ".join(miss)}')
    return not miss


def _is_int(x, lo=-10 ** 9, hi=10 ** 9):
    """True if x is a finite whole number within [lo, hi] (numbers or numeric text)."""
    try:
        v = float(x)
        return bool(np.isfinite(v) and v == int(v) and lo <= v <= hi)
    except (TypeError, ValueError, OverflowError):
        return False


def _in_range(s, lo, hi):
    v = pd.to_numeric(s, errors='coerce')
    return np.isfinite(v) & (v >= lo) & (v <= hi)


# ---------------------------------------------------------------- input validation (all steps)
def validate(pat, ex, codes):
    """Check and normalize the inputs. Returns (patients, examinations, codes, log rows).
    Raises InputError for problems that would make results unreliable."""
    E, log = [], []
    ok = (_need(pat, 'patients.csv', ['id', 'age', 'female', 'mhd_gy', 'fu_days', 'died'], E)
          & _need(ex, 'examinations.csv', ['id', 'modality', 'day', 'contrast', 'accession'], E)
          & _need(codes, 'interval_codes.csv', ['id', 'interval', 'phenotype', 'modality', 'code'], E))
    if not ok: raise InputError('\n'.join(E))
    pat = pat.copy(); ex = ex.copy(); codes = codes.copy()
    named = [('patients.csv', pat), ('examinations.csv', ex), ('interval_codes.csv', codes)]
    for name, d in named:
        empty = d['id'].isna() | d['id'].astype(str).str.strip().isin(EMPTY_IDS)
        if empty.any(): E.append(f'{name}: empty or missing patient id in {int(empty.sum())} row(s)')
    for d in (pat, ex, codes): d['id'] = d['id'].astype(str).str.strip()
    # patients
    dup = pat.id[pat.id.duplicated()].unique()
    if len(dup): E.append(f'patients.csv: repeated id(s) {", ".join(dup[:10])}')
    for c, test, msg in (('age', lambda x: _in_range(x, *LIMITS['age']), 'not a finite number in %s–%s' % LIMITS['age']),
                         ('mhd_gy', lambda x: _in_range(x, *LIMITS['mhd_gy']), 'not a finite number in %s–%s Gy' % LIMITS['mhd_gy']),
                         ('fu_days', lambda x: x.map(lambda v: _is_int(v, *LIMITS['fu_days'])), 'not a whole number in %s–%s' % LIMITS['fu_days']),
                         ('female', lambda x: x.astype(str).isin(['0', '1', '0.0', '1.0']), 'not 0 or 1'),
                         ('died', lambda x: x.astype(str).isin(['0', '1', '0.0', '1.0']), 'not 0 or 1')):
        bad = pat.id[~test(pat[c])].tolist()
        if bad: E.append(f'patients.csv: {c} {msg} for id(s) {", ".join(bad[:10])}')
    known = set(pat.id)
    # examinations
    ex['modality'] = ex.modality.astype(str).str.strip().replace({'PET/CT': 'CT', 'PET-CT': 'CT'})
    for name, d in (('examinations.csv', ex), ('interval_codes.csv', codes)):
        unk = sorted(set(d.id) - known)
        if unk: E.append(f'{name}: id(s) not in patients.csv: {", ".join(unk[:10])}')
    bad = ex[~ex.modality.isin(MODALITIES)]
    if len(bad): E.append(f'examinations.csv: unknown modality {sorted(bad.modality.unique())} (use CT, PET/CT, Echo, MPI or ECG)')
    bad = ex[~ex.day.map(lambda v: _is_int(v, *LIMITS['exam_day']))]
    if len(bad): E.append(f'examinations.csv: day not a finite whole number in %s–%s in {len(bad)} row(s)' % LIMITS['exam_day'])
    ex['contrast'] = ex.contrast.fillna('').astype(str).str.strip().str.upper().replace({'YES': 'Y', 'NO': 'N'})
    ex['accession'] = ex.accession.fillna('').astype(str).str.strip()
    bad = ex[(ex.modality == 'CT') & ~ex.contrast.isin(['Y', 'N', ''])]
    if len(bad): E.append(f'examinations.csv: CT contrast must be Y, N or blank ({len(bad)} row(s))')
    # codes
    bad = codes[~codes.interval.map(lambda v: _is_int(v, 0, 4))]
    if len(bad): E.append(f'interval_codes.csv: interval must be 0-4 ({len(bad)} row(s))')
    codes['modality'] = codes.modality.astype(str).str.strip().replace({'Contrast CT': 'CT', 'PET/CT': 'CT'})
    if 'exam_days' not in codes: codes['exam_days'] = ''
    codes['exam_days'] = codes.exam_days.fillna('').astype(str).str.strip().replace({'nan': ''})
    bad = codes[~codes.exam_days.map(lambda s: all(_is_int(x, *LIMITS['exam_day']) for x in s.split(';') if x.strip()))]
    if len(bad): E.append(f'interval_codes.csv: exam_days must be whole numbers separated by ";" ({len(bad)} row(s))')
    bad = sorted(set(codes.phenotype) - set(PHENOTYPES))
    if bad: E.append(f'interval_codes.csv: phenotype(s) not in the dictionary: {bad[:5]}')
    if E: raise InputError('\n'.join(E))
    pat = pat.astype({'age': float, 'female': float, 'mhd_gy': float, 'fu_days': float, 'died': float}).astype({'female': int, 'fu_days': int, 'died': int})
    ex['day'] = ex.day.astype(float).astype(int); codes['interval'] = codes.interval.astype(float).astype(int)
    # handled data problems (logged)
    for r in ex[(ex.modality == 'CT') & (ex.contrast == '')].itertuples():
        _log(log, 'data problem', 'Step 2', 'CT contrast not recorded', r.id, 'CT', r.day, 'treated as noncontrast')
    acc = ex[ex.accession != ''].drop_duplicates(['id', 'modality', 'day', 'accession'])
    for a, g in acc.groupby('accession'):
        if g[['id', 'modality', 'day']].drop_duplicates().shape[0] > 1:
            for r in g.itertuples():
                _log(log, 'data problem', 'Step 2', 'accession number on more than one date or patient', r.id, r.modality, r.day, f'kept; reconcile accession {a}')
    s = codes.code.astype(str).str.strip()
    blank = codes.code.isna() | s.isin(['', 'NA', 'na', 'N/A', 'nan', 'None', '<NA>'])
    num = pd.to_numeric(s.where(~blank), errors='coerce')
    codes['code'] = num.where(blank | num.notna(), -9.0)      # non-numeric entries become an invalid code (-9), never 0
    legal = codes.apply(lambda r: r.modality in PHENOTYPES[r.phenotype]['modalities'], axis=1) if len(codes) else pd.Series(dtype=bool)
    for r in codes[~legal].itertuples():
        _log(log, 'data problem', 'Step 4', 'phenotype–modality pair not in the dictionary', r.id, r.modality, r.interval, 'code ignored', r.phenotype)
    codes = codes[legal] if len(codes) else codes
    key = ['id', 'interval', 'phenotype', 'modality']
    # A duplicate cannot hide an ineligible examination by appearing later in the file.
    def reviewed_days(entries):
        days = {int(float(d)) for entry in entries for d in entry.split(';') if d.strip()}
        return ';'.join(map(str, sorted(days)))

    duplicates = codes.duplicated(key, keep=False)
    groups = codes.loc[duplicates].groupby(key, dropna=False)
    distinct = groups.code.nunique(dropna=False)
    conflict = set(distinct[distinct > 1].index)
    for k in sorted(conflict):
        _log(log, 'data problem', 'Step 7', 'conflicting duplicate codes', k[0], k[3], k[1], 'not evaluable', k[2])
    if duplicates.any():
        codes = codes.copy()
        codes.loc[duplicates, 'exam_days'] = groups.exam_days.transform(reviewed_days)
        merged = int((groups.size()[distinct == 1] - 1).sum())
        if merged:
            _log(log, 'data problem', 'Step 7', 'matching duplicate codes', '', '', '', f'{merged} merged')
    codes = codes.drop_duplicates(key).copy()
    codes['conflict'] = [tuple(x) in conflict for x in codes[key].itertuples(index=False)]
    if conflict:
        codes.loc[codes.conflict, 'code'] = np.nan
    fu = pat.set_index('id').fu_days
    late = codes.interval.map(lambda k: START[k]).values > codes.id.map(fu).values
    for r in codes[late].itertuples():
        _log(log, 'data problem', 'Step 7', 'code for an interval not at risk', r.id, r.modality, r.interval, 'code ignored', r.phenotype)
    codes = codes[~late]
    sort = lambda d, c: d.sort_values(c, kind='stable').reset_index(drop=True)
    return (sort(pat, ['id']), sort(ex, ['id', 'modality', 'day', 'contrast', 'accession']), sort(codes, key), log)


# ---------------------------------------------------------------- Step 2: examination inventory
def build_inventory(pat, ex):
    """One row per patient, modality and day (same-day entries merged; contrast = Y if any entry was contrast-enhanced),
    excluding examinations after the end of follow-up. Returns (inventory, log rows)."""
    log = []
    g = ex.groupby(['id', 'modality', 'day'], sort=True)
    inv = g.agg(contrast=('contrast', lambda s: 'Y' if (s == 'Y').any() else ('N' if (s == 'N').any() else '')),
                accession=('accession', lambda s: ';'.join(sorted(set(x for x in s if x)))),
                entries=('contrast', 'size')).reset_index()
    for r in inv[inv.entries > 1].itertuples():
        _log(log, 'data problem', 'Step 2', 'duplicate examination', r.id, r.modality, r.day, f'{r.entries} entries merged')
    fu = pat.set_index('id').fu_days
    late = inv.day.values > inv.id.map(fu).values
    for r in inv[late].itertuples():
        _log(log, 'data problem', 'Step 2', 'examination after end of follow-up', r.id, r.modality, r.day, 'excluded')
    inv = inv[~late].drop(columns='entries').reset_index(drop=True)
    inv['interval'] = [interval_of(x) for x in inv.day]
    inv['role'] = np.where(inv.day < 0, 'pre-treatment', 'follow-up')
    return inv, log


# ---------------------------------------------------------------- Step 5: same-modality baseline
def baselines(inv):
    """Baseline day per patient and modality (closest pre-day-0 examination; CT_contrast = closest contrast-enhanced
    pre-treatment CT). Sets inv['role'] to baseline, superseded (earlier pre-treatment examinations not used) or
    follow-up. Only examinations before day 0 can be baseline; a patient without one has no baseline for that modality."""
    pre = inv[inv.day < 0]
    b = pre.groupby(['id', 'modality']).day.max().rename('baseline_day').reset_index()
    c = pre[(pre.modality == 'CT') & (pre.contrast == 'Y')].groupby('id').day.max().rename('baseline_day').reset_index()
    c['modality'] = 'CT_contrast'
    b = pd.concat([b, c], ignore_index=True)
    # baseline examinations for counting: all pre-treatment examinations within the window, else the closest one
    for (i, m), g in pre.groupby(['id', 'modality']):
        w = g[g.day >= -BASELINE_WINDOW]
        use = w.index if len(w) else [g.day.idxmax()]
        inv.loc[g.index, 'role'] = 'superseded'; inv.loc[use, 'role'] = 'baseline'
    cbase = b[b.modality == 'CT_contrast']
    for r in cbase.itertuples():
        hit = (inv.id == r.id) & (inv.modality == 'CT') & (inv.day == r.baseline_day)
        inv.loc[hit, 'role'] = 'baseline'
    b['within_window'] = b.baseline_day >= -BASELINE_WINDOW
    return b.sort_values(['id', 'modality']).reset_index(drop=True)


def inventory_counts(inv):
    """Examinations by modality and role."""
    role = inv.role.replace({'pre-treatment': 'baseline'})
    t = inv.assign(role=role).groupby(['modality', 'role']).size().unstack(fill_value=0)
    for c in ('baseline', 'superseded', 'follow-up'):
        if c not in t: t[c] = 0
    return t[['baseline', 'superseded', 'follow-up']]


# ---------------------------------------------------------------- Step 7 (risk set) and Step 8 (follow-up time)
def risk_set(pat):
    rows = []
    for p in pat.itertuples():
        for k in range(5):
            if p.fu_days >= START[k]:
                end = p.fu_days if k == 4 else min(p.fu_days, START[k + 1])
                rows.append((p.id, k, max(end - START[k], 1) / 365.25))
    return pd.DataFrame(rows, columns=['id', 'interval', 'fu_years'])


# ---------------------------------------------------------------- Steps 4-7: evaluability, dichotomization, consolidation
def construct(codes, inv, base, risk, require_baseline=True, window=None, only=None):
    """Status of every at-risk patient-interval x phenotype cell.
    For each contributing modality, examination existence, acquisition eligibility, baseline eligibility and code
    availability are determined separately; evaluable modalities are then consolidated (Step 6):
      effusion ('either'): positive if any evaluable modality is positive (1); improvement (2) never outranks 1
      LVEF ('prefer_first'): echocardiography if evaluable, otherwise resting MPI
    only: {phenotype: modality} restricts a phenotype to one modality (single-modality analyses).
    window: None = primary analysis (closest earlier examination accepted); otherwise maximum days before day 0.
    Returns (cells, log rows); cells has id, interval, phenotype, value (1/0/NaN), source, status, reason."""
    fu = inv[inv.role == 'follow-up']
    have = set(zip(fu.id, fu.modality, fu.interval))
    contrast_ct = fu[(fu.modality == 'CT') & (fu.contrast == 'Y')]
    have_c = set(zip(contrast_ct.id, contrast_ct.interval))
    any_ct = set(zip(inv.id, inv.modality, inv.interval))
    bset = {(r.id, r.modality): r.baseline_day for r in base.itertuples()}
    cd = {(r.id, r.interval, r.phenotype, r.modality): (r.code, r.conflict, r.exam_days) for r in codes.itertuples()}
    fu_days = {(r.id, r.modality, r.day): (r.interval, r.contrast) for r in fu.itertuples()}
    log, out = [], []
    for r in risk.itertuples():
        for ph, spec in PHENOTYPES.items():
            mods = [only[ph]] if only and ph in only else spec['modalities']
            contrast = spec.get('contrast', False)
            comp, reasons = {}, []
            for m in mods:
                key = (r.id, r.interval, ph, m); entry = cd.get(key)
                exam_ok = ((r.id, r.interval) in have_c) if contrast else ((r.id, m, r.interval) in have)
                bkey = (r.id, 'CT_contrast' if contrast else m); bday = bset.get(bkey)
                base_ok = bday is not None and (window is None or bday >= -window)
                if entry is not None and entry[1]:
                    reasons.append((m, 'conflicting duplicate codes')); continue
                code = None if entry is None else entry[0]
                if code is not None and pd.notna(code) and code not in (0, 1, 2):
                    _log(log, 'data problem', 'Step 7', 'code outside 0/1/2', r.id, m, r.interval, 'not evaluable', ph)
                    reasons.append((m, 'code outside 0/1/2')); continue
                if not exam_ok:
                    if code is not None and pd.notna(code):
                        why = 'code without a qualifying examination'
                        _log(log, 'data problem', 'Step 7', why, r.id, m, r.interval, 'not evaluable', ph)
                        reasons.append((m, why))
                    elif contrast and (r.id, 'CT', r.interval) in any_ct:
                        reasons.append((m, 'no contrast-enhanced CT in the interval'))
                    else:
                        reasons.append((m, 'no examination of a qualifying modality in the interval'))
                    continue
                if require_baseline and not base_ok:
                    why = 'no same-modality baseline' if bday is None else 'baseline outside window'
                    if code is not None and pd.notna(code):
                        _log(log, 'rule', 'Step 5', why, r.id, m, r.interval, 'not evaluable', ph)
                    reasons.append((m, why)); continue
                if entry is None:
                    reasons.append((m, 'phenotype not abstracted (no code entered)')); continue
                if entry[2]:   # provenance: every reviewed examination must be an eligible follow-up examination of the interval
                    bad = [d for d in entry[2].split(';') if d.strip() and not (
                        (r.id, m, int(float(d))) in fu_days and fu_days[(r.id, m, int(float(d)))][0] == r.interval
                        and (not contrast or fu_days[(r.id, m, int(float(d)))][1] == 'Y'))]
                    if bad:
                        _log(log, 'data problem', 'Step 7', 'reviewed examination not an eligible follow-up examination of the interval',
                             r.id, m, r.interval, f'not evaluable (day {", ".join(bad)})', ph)
                        reasons.append((m, 'reviewed examination not eligible')); continue
                if pd.isna(code):
                    _log(log, 'not documented', 'Step 4', 'finding not documented (phenotype code missing)', r.id, m, r.interval, 'not evaluable', ph)
                    reasons.append((m, 'finding not documented (phenotype code missing)')); continue
                comp[m] = 1.0 if code == 1 else 0.0
            if comp:
                if spec.get('combine') == 'prefer_first' and not (only and ph in only):
                    m = next(x for x in spec['modalities'] if x in comp); val, src = comp[m], m
                else:
                    val = max(comp.values()); src = '+'.join(sorted(x for x in comp if comp[x] == val))
                out.append((r.id, r.interval, ph, val, src, 'evaluable', ''))
            else:
                rs = sorted(set(x for _, x in reasons))
                out.append((r.id, r.interval, ph, np.nan, '', 'not evaluable',
                            '; '.join(rs) if len(mods) == 1 else '; '.join(f'{m}: {x}' for m, x in sorted(reasons))))
    cells = pd.DataFrame(out, columns=['id', 'interval', 'phenotype', 'value', 'source', 'status', 'reason'])
    return cells, log


# ---------------------------------------------------------------- Step 7: analysis dataset
def analysis_dataset(cells, pat, risk):
    """Evaluable cells only; non-evaluable cells and their reasons are in the cell-status output."""
    d = cells[cells.value.notna()].drop(columns=['status', 'reason']).merge(risk, on=['id', 'interval'])
    d = d.merge(pat[['id', 'age', 'female', 'mhd_gy']], on='id')
    d['time_years'] = MID[d.interval.values] if len(d) else []
    d['log_fu'] = np.log(d.fu_years)
    return d.sort_values(['id', 'interval', 'phenotype']).reset_index(drop=True)


# ---------------------------------------------------------------- Step 8: longitudinal modeling
COLS = ['phenotype', 'patients', 'observations', 'positive', 'model_status'] + \
       [f'{t}_{s}' for t in ('time', 'MHD') for s in ('OR', 'lo', 'hi', 'p')] + ['alpha', 'time_q', 'MHD_q']


def fit_models(ad):
    """Adjusted logistic GEE per phenotype when eligible; model_status explains every phenotype without estimates."""
    rows = []
    for ph in PHENOTYPES:
        x = ad[(ad.phenotype == ph) & ad.value.notna()].sort_values(['id', 'interval'])
        r = dict(phenotype=ph, patients=x.id.nunique(), observations=len(x), positive=int(x.value.sum()) if len(x) else 0)
        X = np.column_stack([np.ones(len(x)), x.time_years, x.age / 10, x.female, x.mhd_gy / 10, x.log_fu]) if len(x) else np.zeros((0, 6))
        if r['positive'] < MIN_POSITIVE:
            r['model_status'] = f'not modeled: fewer than {MIN_POSITIVE} positive observations'
        elif r['patients'] < max(MIN_CLUSTERS, X.shape[1] + 1):
            r['model_status'] = f'not modeled: fewer than {max(MIN_CLUSTERS, X.shape[1] + 1)} patients'
        elif np.linalg.matrix_rank(X) < X.shape[1]:
            r['model_status'] = 'not modeled: covariate matrix not of full rank'
        else:
            try:
                b, V, a = gee_logit(x.value.values, X, x.id.values); info = gee_logit.info
            except np.linalg.LinAlgError:
                b, info = None, dict(converged=False, finite=False)
            if b is None or not info['converged'] or not info['finite'] or np.any(np.diag(V) <= 0):
                r['model_status'] = 'not reported: model did not converge or estimates not finite'
            else:
                r['model_status'] = 'modeled'; r['alpha'] = a
                for term, j in (('time', 1), ('MHD', 4)):
                    se = np.sqrt(V[j, j])
                    r.update({f'{term}_OR': np.exp(b[j]), f'{term}_lo': np.exp(b[j] - 1.959964 * se),
                              f'{term}_hi': np.exp(b[j] + 1.959964 * se), f'{term}_p': 2 * norm.sf(abs(b[j] / se))})
        rows.append(r)
    R = pd.DataFrame(rows).reindex(columns=COLS)
    m = R.model_status == 'modeled'
    if m.any():
        p = np.r_[R.loc[m, 'time_p'], R.loc[m, 'MHD_p']]; n = len(p); o = np.argsort(p); q = np.empty(n)
        q[o] = np.minimum.accumulate((p[o] * n / np.arange(1, n + 1))[::-1])[::-1]; q = np.minimum(q, 1)
        R.loc[m, 'time_q'] = q[:m.sum()]; R.loc[m, 'MHD_q'] = q[m.sum():]
    return R
```
