## Supplementary material for "From Routine Care to Longitudinal Multimodality Cardiovascular Phenotyping After Thoracic Radiotherapy: A Methodological Framework": Analysis code and computational reproducibility package: gee.py

```
"""Logistic GEE (Liang-Zeger) used for every estimate in the manuscript and supplement.

- corr='exchangeable': moment estimator of the common within-patient correlation (alpha), clipped to
  [max(-0.3, -1/(m-1) + 0.001), 0.95], where m is the largest cluster, so the working correlation stays positive definite.
- Diagnostics of the last fit are in gee_logit.info: converged, iterations, alpha, clusters, rank, finite.
- corr='independence': optional observation weights w (used for inverse-probability-of-observation weighting).
- Robust (sandwich) covariance clustered by patient.

Copy of the estimator used in workflow B (B_reproduction/common/gee.py).
"""
import numpy as np


def gee_logit(y, X, groups, w=None, corr='exchangeable', maxit=100, tol=1e-8):
    """Return (beta, robust covariance, alpha)."""
    y = np.asarray(y, float); X = np.asarray(X, float); g = np.asarray(groups)
    w = np.ones(len(y)) if w is None else np.asarray(w, float)
    idx = [np.where(g == i)[0] for i in np.unique(g)]
    p = X.shape[1]; beta = np.zeros(p); alpha = 0.0
    mmax = max(len(ix) for ix in idx); lo = max(-0.3, -1 / (mmax - 1) + 0.001) if mmax > 1 else -0.3
    gee_logit.info = dict(converged=False, iterations=0, alpha=np.nan, clusters=len(idx), rank=int(np.linalg.matrix_rank(X)), finite=False)

    def vinv(ix, v):
        m = len(ix); A = np.diag(np.sqrt(v[ix]))
        R = np.full((m, m), alpha) + np.eye(m) * (1 - alpha) if corr == 'exchangeable' else np.eye(m)
        Vi = np.linalg.pinv(A @ R @ A)
        return Vi @ np.diag(w[ix]) if corr == 'independence' else Vi

    for it in range(maxit):
        mu = 1 / (1 + np.exp(-np.clip(X @ beta, -30, 30))); v = mu * (1 - mu); r = (y - mu) / np.sqrt(v)
        if corr == 'exchangeable':
            num = den = 0.0
            for ix in idx:
                m = len(ix)
                if m > 1:
                    num += (r[ix].sum() ** 2 - (r[ix] ** 2).sum()) / 2; den += m * (m - 1) / 2
            phi = (r ** 2).sum() / (len(y) - p)
            alpha = float(np.clip(num / den / phi if den > 0 else 0, lo, 0.95))
        H = np.zeros((p, p)); U = np.zeros(p)
        for ix in idx:
            Vi = vinv(ix, v); D = v[ix][:, None] * X[ix]
            H += D.T @ Vi @ D; U += D.T @ Vi @ (y[ix] - mu[ix])
        step = np.linalg.solve(H, U); beta = beta + step
        if np.max(np.abs(step)) < tol:
            gee_logit.info.update(converged=True, iterations=it + 1)
            break
    mu = 1 / (1 + np.exp(-np.clip(X @ beta, -30, 30))); v = mu * (1 - mu)
    B = np.zeros((p, p)); M = np.zeros((p, p))
    for ix in idx:
        Vi = vinv(ix, v); D = v[ix][:, None] * X[ix]
        B += D.T @ Vi @ D; s = D.T @ Vi @ (y[ix] - mu[ix]); M += np.outer(s, s)
    Bi = np.linalg.inv(B); V = Bi @ M @ Bi
    gee_logit.info.update(alpha=alpha, finite=bool(np.all(np.isfinite(beta)) and np.all(np.isfinite(V))))
    return beta, V, alpha
```
