## Supplementary material for "From Routine Care to Longitudinal Multimodality Cardiovascular Phenotyping After Thoracic Radiotherapy: A Methodological Framework": Analysis code and computational reproducibility package: generate_synthetic_data.py

```
"""Generate the synthetic longitudinal dataset (Supplementary S5).

The records are simulated from simple, generic distributions with a fixed seed. They do not describe any
study patient and are not derived from patient-level study data. A few data-quality problems are planted
on purpose (duplicate examination, examination after the end of follow-up, code without an examination,
out-of-range code) so that the quality-control step has something to detect.

Usage:  python generate_synthetic_data.py      (writes data/*.csv)
"""
import os
import numpy as np
import pandas as pd
from framework import PHENOTYPES, START

HERE = os.path.dirname(os.path.abspath(__file__))
OUT = os.path.join(HERE, 'data'); os.makedirs(OUT, exist_ok=True)
rng = np.random.default_rng(20260101)
N = 60

# ---------------------------------------------------------------- patients
ids = [f'S{i:03d}' for i in range(1, N + 1)]
pat = pd.DataFrame({
    'id': ids,
    'age': rng.normal(67, 8, N).round().clip(45, 88).astype(int),
    'female': rng.binomial(1, 0.45, N),
    'mhd_gy': rng.gamma(4.0, 2.6, N).round(1).clip(1, 30),
})
died = rng.binomial(1, 0.55, N)
fu = np.where(died == 1, rng.gamma(2.0, 500, N), rng.uniform(900, 3600, N)).round().astype(int).clip(60, 4200)
pat['fu_days'] = fu; pat['died'] = died

# ---------------------------------------------------------------- examinations (day 0 = radiotherapy start)
rows = []
acc = 100000
def add(i, mod, day, contrast=''):
    global acc
    acc += int(rng.integers(1, 40)); rows.append((i, mod, int(day), contrast, f'SYN{acc}'))

for i, f, has_echo, has_ecg, has_mpi in zip(ids, fu, rng.binomial(1, 0.6, N), rng.binomial(1, 0.9, N), rng.binomial(1, 0.2, N)):
    # baseline CT within 3 months (one patient in ten has an older baseline)
    add(i, 'CT', -rng.integers(5, 90) if rng.random() > 0.1 else -rng.integers(120, 300), 'Y' if rng.random() < 0.7 else 'N')
    if has_echo: add(i, 'Echo', -rng.integers(3, 150))
    if has_ecg: add(i, 'ECG', -rng.integers(1, 60))
    if has_mpi: add(i, 'MPI', -rng.integers(10, 200))
    # surveillance CT roughly every 3-6 months in years 1-2, then every 6-12 months
    d = int(rng.integers(40, 120))
    while d < f:
        add(i, 'CT', d, 'Y' if rng.random() < 0.65 else 'N')
        d += int(rng.integers(80, 190) if d < 730 else rng.integers(160, 380))
    # indication-driven tests: more likely early and late
    for mod, rate in (('Echo', 0.35 * has_echo + 0.05), ('ECG', 0.5 * has_ecg + 0.05), ('MPI', 0.1 * has_mpi)):
        for k in range(5):
            if START[k] < f and rng.random() < rate * (1.3 if k in (0, 3) else 0.6):
                lo, hi = START[k], min(f, START[k + 1] if k < 4 else f)
                if hi > lo: add(i, mod, rng.integers(lo, hi))
ex = pd.DataFrame(rows, columns=['id', 'modality', 'day', 'contrast', 'accession'])

# planted quality-control problems
dup = ex[(ex.modality == 'CT') & (ex.day > 0)].iloc[3]; ex = pd.concat([ex, dup.to_frame().T])        # duplicate examination
late = ex[ex.id == ids[5]].iloc[0].copy(); late['day'] = int(pat.fu_days[5]) + 30; late['modality'] = 'ECG'; late['contrast'] = ''
late['accession'] = 'SYN999001'; ex = pd.concat([ex, late.to_frame().T])                                 # after end of follow-up
ex = ex.sort_values(['id', 'day', 'modality']).reset_index(drop=True)

# ---------------------------------------------------------------- interval-level codes (abstraction form, sheet "Follow-up")
# 0 = unchanged, 1 = new or worsened, 2 = improved; one code per patient x interval x phenotype x modality with an examination
base_rate = {'pericardial': 0.22, 'myocardial': 0.10, 'coronary': 0.04, 'valvular': 0.05, 'great vessel': 0.04,
             'pulmonary': 0.10, 'electrical': 0.14}
codes = []
mid = np.array([0.25, 0.75, 1.5, 3.5, 6.0])
P = pat.set_index('id')
for i in ids:
    e = ex[(ex.id == i) & (ex.day >= 0) & (ex.day <= P.loc[i, 'fu_days'])]
    for k in range(5):
        ek = e[(e.day >= START[k]) & ((e.day < START[k + 1]) if k < 4 else True)]
        for ph, spec in PHENOTYPES.items():
            for mod in spec['modalities']:
                need = ek[ek.modality == mod]
                if spec.get('contrast'): need = need[need.contrast == 'Y']
                if need.empty: continue
                lin = np.log(base_rate[spec['domain']] / (1 - base_rate[spec['domain']]))
                lin += (0.6 * mid[k] if spec['domain'] in ('coronary', 'valvular', 'great vessel') else 0.1 * mid[k])
                lin += 0.05 * (P.loc[i, 'mhd_gy'] - 10) if spec['domain'] in ('pericardial', 'myocardial') else 0
                p1 = 1 / (1 + np.exp(-lin))
                c = 1 if rng.random() < p1 else (2 if rng.random() < 0.05 else 0)
                codes.append((i, k, ph, mod, c))
cd = pd.DataFrame(codes, columns=['id', 'interval', 'phenotype', 'modality', 'code'])
# planted: a code for an interval without an examination of that modality, and an out-of-range code value
cd = pd.concat([cd, pd.DataFrame([(ids[2], 4 if P.loc[ids[2], 'fu_days'] >= START[4] else 0, 'Arrhythmia', 'ECG', 1)],
                                 columns=cd.columns)])
cd.loc[cd.index[(cd.id == ids[9]) & (cd.phenotype == 'Cardiomegaly')][0], 'code'] = 9
cd = cd.drop_duplicates(['id', 'interval', 'phenotype', 'modality'], keep='last').sort_values(['id', 'interval', 'phenotype', 'modality'])

pat.to_csv(os.path.join(OUT, 'patients.csv'), index=False)
ex.to_csv(os.path.join(OUT, 'examinations.csv'), index=False)
cd.to_csv(os.path.join(OUT, 'interval_codes.csv'), index=False)
print(f'{len(pat)} patients, {len(ex)} examinations, {len(cd)} interval codes')
```
