## Supplementary material for "From Routine Care to Longitudinal Multimodality Cardiovascular Phenotyping After Thoracic Radiotherapy: A Methodological Framework": Analysis code and computational reproducibility package: README.md

# Workflow A: synthetic demonstration and reusable implementation (no data access needed)

This workflow runs Steps 2–8 of the framework (Figure 1). With the bundled synthetic dataset of 60 simulated patients it is a demonstration and a regression check; with local data it is the reusable implementation. The synthetic records are generated from generic distributions with a fixed seed. They do not describe any study patient and are not derived from study data, and their estimates have no clinical meaning.

Tested with Python 3.13.18, NumPy 2.5.3, SciPy 1.18.1, pandas 3.0.5 and openpyxl 3.1.5 (pinned in `requirements.txt`).

## Run

```
pip install -r requirements.txt
python run_demo.py            # synthetic data -> output/, compared with expected/; prints PASS or FAIL
python tests/test_rules.py    # 45 edge-case, validation and regression tests
```

Both commands return exit status 0 on success and 1 on any failure, so they can be used in automated checks. `python generate_synthetic_data.py` recreates `data/` exactly.

## Local data

```
python convert_template.py completed_template.xlsx /secure/converted
python run_demo.py --data /secure/converted --out /secure/results
```

- `--out` is required with `--data` and must be outside this code folder, so patient-level outputs cannot enter the code package.
- No comparison is made with the synthetic reference outputs, which describe different data. Add `--expected REFDIR` only to compare with reference outputs for the same data (for example, a previous frozen run).
- `--update-reference` rewrites `expected/` and is accepted only for the bundled synthetic data.

`examples/synthetic_filled_template.xlsx` is the template filled with the synthetic dataset. Converting it reproduces `data/` exactly, and `run_demo.py --data <converted> --out <folder> --expected expected` gives PASS.

## Input checks

`framework.validate()` runs before any processing.

It **stops with a list of every problem** (exit status 1; nothing is computed) when:
- a required column is missing;
- patient IDs are repeated;
- an examination or code refers to an unknown patient;
- an ID is empty or missing (including IDs that are empty in every file);
- a number is missing, nonfinite (NaN, ±infinity) or outside documented plausibility limits: age 0–120 years, mean heart dose 0–100 Gy, follow-up 0–36,500 days, examination day −36,500 to 36,500 (`LIMITS` in `framework.py`; nothing is clipped);
- a day or interval is not a whole number; sex (0/1) or vital status (0/1) is invalid;
- a modality, interval or phenotype is not recognized;
- a CT contrast value is not Y, N or blank.

It **handles and logs** in `qc_and_exclusion_log.csv`:
- same-day duplicate examinations (merged; contrast = Y if any entry was contrast-enhanced, so the result does not depend on row order);
- examinations after the end of follow-up (excluded);
- accession numbers on more than one date or patient (kept and flagged for reconciliation);
- CT without a contrast entry (treated as noncontrast);
- phenotype–modality pairs not in the dictionary (ignored);
- codes outside 0/1/2 or non-numeric (not evaluable; never converted to 0);
- conflicting duplicate codes (not evaluable; rows with matching codes are merged, and every examination day recorded in any of them must be eligible);
- codes for intervals the patient never reached (ignored);
- codes without a qualifying examination (not evaluable).

PET/CT is recorded as CT. All inputs are sorted before processing, so results do not depend on row order.

`convert_template.py` finds columns by their header names, so moving columns does not change the output; a missing, renamed or repeated header stops the conversion. It also stops, listing the cells to correct, when Sex, Vital status, Included or Contrast values are not recognized, or a day (including a reference baseline day) is not a whole number; it never assigns a default or rounds. It also reconciles the Baseline sheet with the exam inventory: each recorded baseline day must be the closest included pre-treatment examination of that modality (the closest contrast-enhanced CT for the contrast CT column), and a blank baseline is accepted only when no such examination exists. Files are written only when the whole workbook converts, so a failed conversion leaves no partial output. Only the grey example rows of the blank template (Study ID P01 with the template's example note) are skipped.

**Scope of the codes.** Interval codes are adjudicated, interval-level findings: the abstractor records the most severe finding among the examinations of a modality in the interval. The code checks that an eligible examination exists and, when the reviewed examination days are recorded (`exam_days`, from the template's "Days of examinations reviewed" column), that each is an eligible follow-up examination of that modality in the interval (a contrast-enhanced CT for the RV/LV ratio); otherwise the code is flagged and not evaluable. Which examination produced a positive code is documented at abstraction, not inferred by the code.

## Files

| File | Content |
|---|---|
| `framework.py` | Input validation; interval boundaries and midpoints (Step 3); phenotype dictionary (Step 4, Supplementary S1); examination inventory (Step 2); same-modality baseline (Step 5); per-cell evaluability, dichotomization and multimodality consolidation (Steps 4–7); analysis dataset (Step 7); GEE models with model diagnostics and Benjamini–Hochberg FDR (Step 8) |
| `gee.py` | Logistic GEE with exchangeable working correlation and robust standard errors; the correlation is bounded so the working matrix stays positive definite, and convergence, rank and finiteness are reported (same estimator as workflow B) |
| `run_demo.py` | Runs the pipeline under the primary analysis and five alternative scenarios. These demonstrate the code and are not the scenarios of the methods paper; for example, "Baseline within 3 months (all modalities)" applies the window to every modality, including contrast-enhanced CT, whereas the paper restricted it to CT and kept the RV/LV contrast baseline |
| `convert_template.py` | Converts a completed abstraction template (Additional file 2) to the input files |
| `tests/test_rules.py` | 45 tests |
| `generate_synthetic_data.py` | Generates `data/` (Supplementary S5) |
| `examples/synthetic_filled_template.xlsx` | Template filled with the synthetic dataset |
| `data/patients.csv` | `id`, `age`, `female` (0/1), `mhd_gy` (mean heart dose, Gy), `fu_days` (day 0 to death, last documented follow-up or data cutoff, whichever came first), `died` (0/1) |
| `data/examinations.csv` | `id`, `modality` (CT, PET/CT, Echo, MPI, ECG), `day` (days from day 0), `contrast` (CT: Y/N), `accession` |
| `data/interval_codes.csv` | `id`, `interval` (0–4), `phenotype`, `modality`, `code` (0 unchanged, 1 new or worsened, 2 improved, blank = finding not documented); optional `exam_days` (days of the examinations reviewed, separated by `;`) |

## Outputs

| File | Content |
|---|---|
| `summary.csv` | Patients, examination rows and inventory, QC flags, values excluded by the baseline rule, findings not documented, patient-intervals at risk, and possible, at-risk and evaluable cells |
| `examination_inventory_counts.csv` | Examinations by modality and role: baseline (pre-treatment within the baseline window, or the closest earlier one), superseded (earlier pre-treatment examinations not used) and follow-up |
| `qc_and_exclusion_log.csv` | Every QC flag (`data problem`), value excluded by a rule (`rule`) and finding not documented (`not documented`) |
| `evaluability_by_interval.csv` | Patients at risk and patients with at least one evaluable single-modality phenotype of each modality, by interval (as in Figure 2; the consolidated pericardial effusion and LVEF phenotypes are excluded); percent is blank when no patient is at risk |
| `cell_status.csv` | Every at-risk patient-interval × phenotype cell with value, source modality, status and, if not evaluable, the reason (per modality for two-modality phenotypes): no examination of a qualifying modality; no contrast-enhanced CT; no same-modality baseline or baseline outside the window; phenotype not abstracted (no code entered); finding not documented (code blank); or a data problem (code without a qualifying examination, code outside 0/1/2, conflicting duplicate codes). Counts add up to `cells_at_risk` |
| `analysis_dataset.csv` | Evaluable cells only, with time and covariates. Non-evaluable cells are in `cell_status.csv` |
| `model_estimates.csv` | Under each scenario: observations, positives, `model_status`, and for modeled phenotypes ORs for time and MHD per 10 Gy with 95% CIs, P and q values and the working correlation. A phenotype is modeled when it has ≥10 positive observations, ≥10 patients, a full-rank covariate matrix, a converged fit and finite estimates; otherwise `model_status` gives the reason |

## Baseline examinations

The baseline is the closest examination of the same modality before day 0. Only examinations before day 0 can be baseline: a patient without a pre-treatment examination of a modality has no baseline for it, and that modality's codes are not evaluable. The analysis recomputes the baseline from the exam inventory. `convert_template.py` stops if a baseline day on the Baseline sheet is 0 or later or is not that closest pre-treatment examination, so the abstractor's coding and the analysis use the same baseline.

## Planted data problems

Four problems are planted in the synthetic data so that the checks have something to detect: a duplicate examination, an examination after the end of follow-up (`SYN999001`), a code for an interval without an examination of that modality, and a code outside 0/1/2.

## Adapting the framework

Edit `PHENOTYPES` in `framework.py` (and the Lists sheet of the template) to add or remove phenotypes, and `START`, `MID` and `BASELINE_WINDOW` to change the time rules. Run `python tests/test_rules.py` after any change. Patient-level data must stay on institution-approved storage.
