## Supplementary material for "From Routine Care to Longitudinal Multimodality Cardiovascular Phenotyping After Thoracic Radiotherapy: A Methodological Framework": Analysis code and computational reproducibility package: run_demo.py

```
"""Run Steps 2-8 of the framework.

Demonstration and verification (bundled synthetic data):
  python run_demo.py                          writes output/ and compares it with expected/; exit status 1 on any difference
  python run_demo.py --update-reference       rewrites expected/ from the bundled synthetic data (maintainers only)

Local data (for example the output folder of convert_template.py):
  python run_demo.py --data DIR --out OUTDIR [--expected REFDIR]
      reads patients.csv, examinations.csv and interval_codes.csv from DIR and
      writes results to OUTDIR, which must be outside this code folder so that patient-level outputs cannot enter the
      code package. No comparison is made unless --expected names a reference folder for the same data.

Exit status: 0 = success (and, when comparing, every value matched); 1 = invalid input or a failed comparison.
"""
import argparse
import os
import sys
import numpy as np
import pandas as pd
import framework as fw

HERE = os.path.dirname(os.path.abspath(__file__))
ap = argparse.ArgumentParser(description=__doc__, formatter_class=argparse.RawDescriptionHelpFormatter)
ap.add_argument('--data'); ap.add_argument('--out'); ap.add_argument('--expected')
ap.add_argument('--update-reference', action='store_true')
a = ap.parse_args()

bundled = a.data is None
if bundled:
    DATA, OUT = os.path.join(HERE, 'data'), os.path.join(HERE, 'output')
    EXP = os.path.join(HERE, 'expected') if not a.expected else os.path.abspath(a.expected)
else:
    if a.update_reference: sys.exit('--update-reference applies only to the bundled synthetic data')
    if not a.out: sys.exit('--out OUTDIR is required with --data (choose a folder outside the code package)')
    DATA, OUT = os.path.abspath(a.data), os.path.abspath(a.out)
    if os.path.commonpath([OUT, os.path.dirname(HERE)]) == os.path.dirname(HERE):
        sys.exit(f'--out must be outside the code package ({os.path.dirname(HERE)})')
    EXP = os.path.abspath(a.expected) if a.expected else None
os.makedirs(OUT, exist_ok=True)

read = lambda f, **k: pd.read_csv(os.path.join(DATA, f), dtype={'id': str}, **k)
try:
    pat, ex, codes, log = fw.validate(read('patients.csv'), read('examinations.csv', keep_default_na=False),
                                      read('interval_codes.csv', keep_default_na=False))
    inv, q = fw.build_inventory(pat, ex); log += q
    base = fw.baselines(inv)
except fw.InputError as e:
    sys.exit(f'INPUT ERROR - nothing was computed:\n{e}')
risk = fw.risk_set(pat)


def pipeline(require_baseline=True, window=None, only=None, missing_as_zero=False):
    cells, q = fw.construct(codes, inv, base, risk, require_baseline, window, only)
    if missing_as_zero:   # safeguard removal: every at-risk cell enters the denominator
        cells = cells.assign(value=cells.value.fillna(0.0))
    return cells, q, fw.analysis_dataset(cells, pat, risk)


cells, q, ad = pipeline(); log += q
qc = pd.DataFrame(log, columns=fw.LOG_COLUMNS)

# evaluability by interval and modality (as in Figure 2): a modality is evaluable in a patient-interval when at least
# one of its single-modality phenotypes is evaluable; the two consolidated phenotypes (pericardial effusion and decline
# in resting LVEF) are excluded, as in workflow B
ev = []
for k in range(5):
    at_risk = risk[risk.interval == k].id.nunique()
    for m in fw.MODALITIES:
        phs = [p for p, s in fw.PHENOTYPES.items() if s['modalities'] == [m]]
        c = cells[(cells.interval == k) & cells.phenotype.isin(phs) & cells.value.notna()]
        n = c.id.nunique()
        ev.append((fw.INTERVALS[k], m, at_risk, n, round(100 * n / at_risk, 1) if at_risk else np.nan))
ev = pd.DataFrame(ev, columns=['interval', 'modality', 'patients_at_risk', 'patients_evaluable', 'percent'])

cells_at_risk = len(cells); cells_evaluable = int(cells.value.notna().sum())
summary = pd.DataFrame([
    ('patients', len(pat)), ('examination_rows_supplied', len(ex)), ('examinations_in_inventory', len(inv)),
    ('qc_flags_data_problems', int((qc.type == 'data problem').sum())),
    ('values_excluded_by_baseline_rule', int((qc.type == 'rule').sum())),
    ('findings_not_documented', int((qc.type == 'not documented').sum())),
    ('patient_intervals_at_risk', len(risk)), ('cells_possible', len(pat) * 5 * len(fw.PHENOTYPES)),
    ('cells_at_risk', cells_at_risk), ('cells_evaluable', cells_evaluable),
    ('percent_at_risk_cells_evaluable', round(100 * cells_evaluable / cells_at_risk, 1) if cells_at_risk else np.nan),
], columns=['quantity', 'value'])

specs = {
    'Primary analysis': {},
    'Baseline within 3 months (all modalities)': dict(window=91),
    'No baseline requirement': dict(require_baseline=False),
    'Effusion: CT only': dict(only={'Pericardial effusion': 'CT'}),
    'LVEF: echo only': dict(only={'Decline in resting LVEF': 'Echo'}),
    'Missing coded as no change': dict(missing_as_zero=True),
}
est = []
for name, kw in specs.items():
    d = pipeline(**kw)[2] if kw else ad
    R = fw.fit_models(d); R.insert(0, 'specification', name); est.append(R)
est = pd.concat(est, ignore_index=True)

outputs = {
    'summary.csv': summary,
    'examination_inventory_counts.csv': fw.inventory_counts(inv).reset_index(),
    'qc_and_exclusion_log.csv': qc,
    'evaluability_by_interval.csv': ev,
    'analysis_dataset.csv': ad,
    'cell_status.csv': cells,
    'model_estimates.csv': est,
}
for f, d in outputs.items():
    d.to_csv(os.path.join(OUT, f), index=False, float_format='%.6g')

print(summary.to_string(index=False))
print('\nQC and exclusion log:'); print(qc.groupby(['type', 'check']).size().to_string() if len(qc) else '  (empty)')
show = est[est.specification == 'Primary analysis'][['phenotype', 'observations', 'positive', 'time_OR', 'time_q', 'MHD_OR', 'MHD_q', 'model_status']]
print('\nModels, primary analysis:'); print(show.round(3).to_string(index=False))
print(f'\nOutputs written to {OUT}')

if a.update_reference:
    os.makedirs(EXP, exist_ok=True)
    for f in outputs:
        pd.read_csv(os.path.join(OUT, f)).to_csv(os.path.join(EXP, f), index=False, float_format='%.6g')
    print('expected/ updated'); sys.exit(0)
if EXP is None:
    sys.exit(0)

bad = 0
for f in outputs:
    pa, pb = os.path.join(OUT, f), os.path.join(EXP, f)
    if not os.path.exists(pb):
        print(f'DIFF {f}: not in the reference folder'); bad += 1; continue
    x = pd.read_csv(pa); y = pd.read_csv(pb)
    if x.shape != y.shape or list(x.columns) != list(y.columns):
        print(f'DIFF {f}: shape or columns differ'); bad += 1; continue
    for c in x.columns:
        if pd.api.types.is_numeric_dtype(x[c]) and pd.api.types.is_numeric_dtype(y[c]):
            ok = np.isclose(x[c], y[c], rtol=1e-4, atol=1e-6, equal_nan=True)
        else:
            ok = x[c].fillna('').astype(str).values == y[c].fillna('').astype(str).values
        if not np.all(ok):
            print(f'DIFF {f}: column {c}, {int((~ok).sum())} value(s)'); bad += 1
print('\nPASS: all outputs match the reference' if bad == 0 else f'\nFAIL: {bad} difference(s) from the reference')
sys.exit(1 if bad else 0)
```
