## Supplementary material for "From Routine Care to Longitudinal Multimodality Cardiovascular Phenotyping After Thoracic Radiotherapy: A Methodological Framework": Analysis code and computational reproducibility package: test_rules.py

```
"""Edge-case and regression tests of the framework rules, specified independently of the synthetic dataset.

Usage:  python tests/test_rules.py      (one line per test; exit status 1 if any test fails)
"""
import os
import subprocess
import sys
import tempfile
import numpy as np
import pandas as pd
HERE = os.path.dirname(os.path.dirname(os.path.abspath(__file__)))
sys.path.insert(0, HERE)
import framework as fw

PAT = pd.DataFrame({'id': ['A'], 'age': [65], 'female': [0], 'mhd_gy': [10.0], 'fu_days': [400], 'died': [0]})
EXC = ['id', 'modality', 'day', 'contrast', 'accession']; CDC = ['id', 'interval', 'phenotype', 'modality', 'code']


def run(exams, codes, pat=PAT, **kw):
    ex = pd.DataFrame(exams, columns=EXC); cd = pd.DataFrame(codes, columns=CDC)
    p, ex, cd, log = fw.validate(pat, ex, cd)
    inv, q = fw.build_inventory(p, ex); log += q
    base = fw.baselines(inv)
    cells, q = fw.construct(cd, inv, base, fw.risk_set(p), **kw); log += q
    return inv, pd.DataFrame(log, columns=fw.LOG_COLUMNS), cells


def cell(cells, ph, k=0):
    return cells[(cells.phenotype == ph) & (cells.interval == k)].iloc[0]


def value(cells, ph, k=0):
    v = cell(cells, ph, k).value
    return None if pd.isna(v) else float(v)


def raises(f, text):
    try:
        f()
    except fw.InputError as e:
        assert text in str(e), str(e); return
    raise AssertionError(f'expected InputError containing {text!r}')


BASE = [('A', 'CT', -20, 'Y', 'a1'), ('A', 'Echo', -30, '', 'a2'), ('A', 'CT', 60, 'N', 'a3'), ('A', 'Echo', 90, '', 'a4')]
EFF = 'Pericardial effusion'
TESTS = []
def test(f): TESTS.append(f); return f


# ---------------------------------------------------------------- consolidation and dichotomization
@test
def echo_positive_ct_unchanged_is_positive():
    assert value(run(BASE, [('A', 0, EFF, 'CT', 0), ('A', 0, EFF, 'Echo', 1)])[2], EFF) == 1.0

@test
def ct_improved_echo_worsened_is_positive():
    assert value(run(BASE, [('A', 0, EFF, 'CT', 2), ('A', 0, EFF, 'Echo', 1)])[2], EFF) == 1.0

@test
def improved_and_unchanged_is_negative():
    assert value(run(BASE, [('A', 0, EFF, 'CT', 2), ('A', 0, EFF, 'Echo', 0)])[2], EFF) == 0.0

@test
def improved_alone_is_negative():
    assert value(run(BASE, [('A', 0, 'Cardiomegaly', 'CT', 2)])[2], 'Cardiomegaly') == 0.0

@test
def single_modality_effusion_uses_that_modality():
    c = run(BASE, [('A', 0, EFF, 'CT', 0), ('A', 0, EFF, 'Echo', 1)], only={EFF: 'CT'})[2]
    assert value(c, EFF) == 0.0

@test
def lvef_prefers_echo_over_mpi():
    ex = BASE + [('A', 'MPI', -40, '', 'm1'), ('A', 'MPI', 100, '', 'm2')]
    c = run(ex, [('A', 0, 'Decline in resting LVEF', 'Echo', 0), ('A', 0, 'Decline in resting LVEF', 'MPI', 1)])[2]
    assert value(c, 'Decline in resting LVEF') == 0.0 and cell(c, 'Decline in resting LVEF').source == 'Echo'

@test
def lvef_uses_mpi_without_echo():
    ex = [('A', 'MPI', -40, '', 'm1'), ('A', 'MPI', 100, '', 'm2')]
    assert value(run(ex, [('A', 0, 'Decline in resting LVEF', 'MPI', 1)])[2], 'Decline in resting LVEF') == 1.0

@test
def conflicting_duplicate_codes_are_not_evaluable():
    _, log, c = run(BASE, [('A', 0, 'Cardiomegaly', 'CT', 0), ('A', 0, 'Cardiomegaly', 'CT', 1)])
    assert value(c, 'Cardiomegaly') is None and cell(c, 'Cardiomegaly').reason == 'conflicting duplicate codes'
    assert (log.check == 'conflicting duplicate codes').any()

@test
def identical_duplicate_codes_are_merged():
    c = run(BASE, [('A', 0, 'Cardiomegaly', 'CT', 1), ('A', 0, 'Cardiomegaly', 'CT', 1)])[2]
    assert value(c, 'Cardiomegaly') == 1.0
    days = lambda d: pd.DataFrame([('A', 0, 'Cardiomegaly', 'CT', 1, x) for x in d], columns=CDC + ['exam_days'])
    ex = pd.DataFrame(BASE, columns=EXC)
    for order in (['60', '999'], ['999', '60']):    # an ineligible day counts wherever its row appears
        p, x, cd, _ = fw.validate(PAT, ex, days(order))
        inv = fw.build_inventory(p, x)[0]
        c = fw.construct(cd, inv, fw.baselines(inv), fw.risk_set(p))[0]
        assert cell(c, 'Cardiomegaly').reason == 'reviewed examination not eligible'

@test
def illegal_phenotype_modality_pair_is_ignored_and_flagged():
    ex = BASE + [('A', 'ECG', -5, '', 'e0')]
    _, log, c = run(ex, [('A', 0, 'Arrhythmia', 'CT', 1)])
    assert value(c, 'Arrhythmia') is None
    assert (log.check == 'phenotype–modality pair not in the dictionary').any()

# ---------------------------------------------------------------- baselines and missingness reasons
@test
def absent_baseline_is_not_evaluable():
    ex = [('A', 'CT', -20, 'Y', 'a1'), ('A', 'Echo', 90, '', 'a4')]
    _, log, c = run(ex, [('A', 0, 'Diastolic dysfunction', 'Echo', 1)])
    assert value(c, 'Diastolic dysfunction') is None and cell(c, 'Diastolic dysfunction').reason == 'no same-modality baseline'

@test
def no_baseline_requirement_keeps_the_value():
    ex = [('A', 'CT', -20, 'Y', 'a1'), ('A', 'Echo', 90, '', 'a4')]
    assert value(run(ex, [('A', 0, 'Diastolic dysfunction', 'Echo', 1)], require_baseline=False)[2], 'Diastolic dysfunction') == 1.0

@test
def baseline_window_excludes_older_baseline():
    ex = [('A', 'CT', -120, 'N', 'a1'), ('A', 'CT', 60, 'N', 'a3')]
    assert value(run(ex, [('A', 0, 'Cardiomegaly', 'CT', 1)], window=91)[2], 'Cardiomegaly') is None
    assert value(run(ex, [('A', 0, 'Cardiomegaly', 'CT', 1)])[2], 'Cardiomegaly') == 1.0

@test
def rv_lv_needs_contrast_ct():
    c = run(BASE, [('A', 0, 'Increased RV/LV diameter ratio', 'CT', 1)])[2]
    assert value(c, 'Increased RV/LV diameter ratio') is None
    ex = BASE + [('A', 'Echo', 70, 'Y', 'a9')]     # a contrast flag on another modality does not qualify
    c = run(ex, [('A', 0, 'Increased RV/LV diameter ratio', 'CT', 1)])[2]
    assert value(c, 'Increased RV/LV diameter ratio') is None

@test
def missing_code_with_exam_is_not_documented():
    ex = [('A', 'ECG', -10, '', 'e0'), ('A', 'ECG', 100, '', 'e1')]
    _, _, c = run(ex, [('A', 0, 'Arrhythmia', 'ECG', None)])
    assert value(c, 'Arrhythmia') is None                         # never converted to 0
    assert cell(c, 'Arrhythmia').reason == 'finding not documented (phenotype code missing)'

@test
def missing_code_without_exam_is_no_examination():
    ex = [('A', 'ECG', -10, '', 'e0'), ('A', 'ECG', 100, '', 'e1')]
    c = run(ex, [('A', 1, 'Arrhythmia', 'ECG', None)])[2]
    assert cell(c, 'Arrhythmia', 1).reason == 'no examination of a qualifying modality in the interval'

@test
def absent_code_row_with_exam_is_not_abstracted():
    ex = [('A', 'ECG', -10, '', 'e0'), ('A', 'ECG', 100, '', 'e1')]
    c = run(ex, [])[2]
    assert cell(c, 'Arrhythmia', 0).reason == 'phenotype not abstracted (no code entered)'
    assert cell(c, 'Arrhythmia', 1).reason == 'no examination of a qualifying modality in the interval'

@test
def code_without_exam_is_a_data_problem():
    ex = [('A', 'ECG', -10, '', 'e0')]
    _, log, c = run(ex, [('A', 0, 'Arrhythmia', 'ECG', 1)])
    assert value(c, 'Arrhythmia') is None and (log.check == 'code without a qualifying examination').any()

@test
def non_numeric_code_is_invalid_not_zero():
    _, log, c = run(BASE, [('A', 0, 'Cardiomegaly', 'CT', 'x')])
    assert value(c, 'Cardiomegaly') is None and cell(c, 'Cardiomegaly').reason == 'code outside 0/1/2'

# ---------------------------------------------------------------- baseline must precede day 0
@test
def post_treatment_exam_is_never_a_baseline():
    ex = [('A', 'ECG', 30, '', 'e1'), ('A', 'ECG', 156, '', 'e2'), ('A', 'ECG', 300, '', 'e3')]
    inv, _, c = run(ex, [('A', 0, 'Arrhythmia', 'ECG', 1), ('A', 1, 'Arrhythmia', 'ECG', 1)])
    assert value(c, 'Arrhythmia', 0) is None and value(c, 'Arrhythmia', 1) is None
    assert cell(c, 'Arrhythmia', 0).reason == 'no same-modality baseline'
    assert set(inv.role) == {'follow-up'}

# ---------------------------------------------------------------- inventory and reconciliation
@test
def same_day_ct_order_does_not_matter():
    a = [('A', 'CT', -20, 'Y', 'a1'), ('A', 'CT', 60, 'N', 'x1'), ('A', 'CT', 60, 'Y', 'x2')]
    codes = [('A', 0, 'Increased RV/LV diameter ratio', 'CT', 1)]
    v1 = value(run(a, codes)[2], 'Increased RV/LV diameter ratio')
    v2 = value(run(a[::-1], codes)[2], 'Increased RV/LV diameter ratio')
    assert v1 == v2 == 1.0

@test
def row_order_does_not_change_results():
    rng = np.random.default_rng(1)
    ex = BASE + [('A', 'ECG', -3, '', 'e0'), ('A', 'ECG', 200, '', 'e1'), ('A', 'CT', 250, 'Y', 'a5')]
    codes = [('A', 0, EFF, 'CT', 0), ('A', 0, EFF, 'Echo', 1), ('A', 1, 'Arrhythmia', 'ECG', 1), ('A', 1, 'Cardiomegaly', 'CT', 0)]
    ref = run(ex, codes)[2]
    for _ in range(5):
        c = run([ex[i] for i in rng.permutation(len(ex))], [codes[i] for i in rng.permutation(len(codes))])[2]
        assert c.fillna('').equals(ref.fillna(''))

@test
def exam_after_follow_up_and_duplicates_are_removed():
    ex = BASE + [('A', 'CT', 60, 'N', 'a3'), ('A', 'CT', 500, 'N', 'a5')]
    inv, log, _ = run(ex, [])
    assert len(inv) == 4 and {'duplicate examination', 'examination after end of follow-up'} <= set(log.check)

@test
def accession_on_two_dates_is_flagged():
    ex = [('A', 'CT', -20, 'Y', 'SAME'), ('A', 'CT', 60, 'N', 'SAME')]
    assert (run(ex, [])[1].check == 'accession number on more than one date or patient').any()

@test
def superseded_baseline_counts_separately():
    ex = [('A', 'CT', -300, 'N', 'a0'), ('A', 'CT', -20, 'N', 'a1'), ('A', 'CT', 60, 'N', 'a2')]
    n = fw.inventory_counts(run(ex, [])[0])
    assert n.loc['CT', 'baseline'] == 1 and n.loc['CT', 'superseded'] == 1 and n.loc['CT', 'follow-up'] == 1

@test
def pet_ct_is_ct():
    c = run([('A', 'PET/CT', -20, 'N', 'p0'), ('A', 'PET/CT', 60, 'N', 'p1')], [('A', 0, 'Cardiomegaly', 'CT', 1)])[2]
    assert value(c, 'Cardiomegaly') == 1.0

# ---------------------------------------------------------------- input validation
@test
def unknown_patient_is_rejected():
    raises(lambda: run([('B', 'CT', -20, 'N', 'b0')], []), 'not in patients.csv')

@test
def repeated_patient_id_is_rejected():
    raises(lambda: run([], [], pat=pd.concat([PAT, PAT])), 'repeated id')

@test
def invalid_sex_value_is_rejected():
    p = PAT.copy(); p['female'] = 'F'
    raises(lambda: run([], [], pat=p), 'female not 0 or 1')

@test
def unknown_phenotype_is_rejected():
    raises(lambda: run(BASE, [('A', 0, 'Cardiomegally', 'CT', 1)]), 'not in the dictionary')

@test
def code_for_interval_not_at_risk_is_ignored():
    _, log, c = run(BASE, [('A', 4, 'Cardiomegaly', 'CT', 1)])
    assert (log.check == 'code for an interval not at risk').any() and 4 not in set(c.interval)

# ---------------------------------------------------------------- time, risk set and modeling
@test
def interval_boundaries():
    assert [fw.interval_of(d) for d in (0, 182, 183, 365, 366, 730, 731, 1826, 1827)] == [0, 0, 1, 1, 2, 2, 3, 3, 4]

@test
def risk_set_stops_at_end_of_follow_up():
    r = fw.risk_set(PAT)
    assert list(r.interval) == [0, 1, 2] and np.isclose(r.fu_years.iloc[2], 34 / 365.25)

@test
def small_cohort_without_models_does_not_crash():
    _, _, c = run(BASE, [('A', 0, 'Cardiomegaly', 'CT', 1)])
    R = fw.fit_models(fw.analysis_dataset(c, PAT, fw.risk_set(PAT)))
    assert list(R.columns) == fw.COLS and (R.model_status != 'modeled').all()

@test
def correlation_bound_keeps_working_matrix_positive_definite():
    import gee
    rng = np.random.default_rng(3); g = np.repeat(np.arange(40), 5)
    y = (rng.random(200) < 0.4).astype(float)
    X = np.column_stack([np.ones(200), rng.normal(size=200)])
    gee.gee_logit(y, X, g)
    a = gee.gee_logit.info['alpha']; m = 5
    assert a > -1 / (m - 1) and gee.gee_logit.info['converged'] and gee.gee_logit.info['finite']

# ---------------------------------------------------------------- end-to-end runner checks
@test
def runner_rejects_output_inside_package_and_fails_on_corrupted_reference():
    with tempfile.TemporaryDirectory() as t:
        r = subprocess.run([sys.executable, os.path.join(HERE, 'run_demo.py'), '--data', os.path.join(HERE, 'data'),
                            '--out', os.path.join(HERE, 'tmp_out')], capture_output=True, text=True)
        assert r.returncode != 0 and 'outside the code package' in (r.stdout + r.stderr)
        ref = os.path.join(t, 'ref'); os.makedirs(ref)
        for f in os.listdir(os.path.join(HERE, 'expected')):
            pd.read_csv(os.path.join(HERE, 'expected', f)).to_csv(os.path.join(ref, f), index=False)
        s = pd.read_csv(os.path.join(ref, 'summary.csv')); s.loc[0, 'value'] = 61; s.to_csv(os.path.join(ref, 'summary.csv'), index=False)
        r = subprocess.run([sys.executable, os.path.join(HERE, 'run_demo.py'), '--data', os.path.join(HERE, 'data'),
                            '--out', os.path.join(t, 'out'), '--expected', ref], capture_output=True, text=True)
        assert r.returncode == 1 and 'FAIL' in r.stdout


@test
def excel_conversion_preserves_values_and_rejects_invalid_entries():
    import openpyxl
    ex = os.path.join(HERE, 'examples', 'synthetic_filled_template.xlsx')
    with tempfile.TemporaryDirectory() as t:
        r = subprocess.run([sys.executable, os.path.join(HERE, 'convert_template.py'), ex, os.path.join(t, 'c')], capture_output=True, text=True)
        assert r.returncode == 0, r.stderr
        for f in ('patients.csv', 'examinations.csv', 'interval_codes.csv'):
            a = pd.read_csv(os.path.join(HERE, 'data', f), dtype=str, keep_default_na=False)
            b = pd.read_csv(os.path.join(t, 'c', f), dtype=str, keep_default_na=False)[list(a.columns)]
            norm = lambda d: d.apply(lambda s: s.str.replace(r'\.0$', '', regex=True)).sort_values(list(d.columns)).reset_index(drop=True)
            assert norm(a).equals(norm(b)), f
        wb = openpyxl.load_workbook(ex); ws = wb['Patients']; ws['C4'] = 'F'; ws['J5'] = 'unknown'; ws['M6'] = 'an example note'
        wb.save(os.path.join(t, 'bad.xlsx'))
        r = subprocess.run([sys.executable, os.path.join(HERE, 'convert_template.py'), os.path.join(t, 'bad.xlsx'), os.path.join(t, 'd')], capture_output=True, text=True)
        assert r.returncode == 1 and 'Sex must be' in r.stderr and 'Vital status must be' in r.stderr


@test
def converter_maps_moved_columns_by_name_and_rejects_renamed_headers():
    import openpyxl
    ex = os.path.join(HERE, 'examples', 'synthetic_filled_template.xlsx')
    with tempfile.TemporaryDirectory() as t:
        subprocess.run([sys.executable, os.path.join(HERE, 'convert_template.py'), ex, os.path.join(t, 'ref')], check=True, capture_output=True)
        wb = openpyxl.load_workbook(ex); ws = wb['Patients']
        for r in range(3, ws.max_row + 1):                             # move columns: swap age (B) and dose (G) with headers
            ws[f'B{r}'].value, ws[f'G{r}'].value = ws[f'G{r}'].value, ws[f'B{r}'].value
        wb.save(os.path.join(t, 'moved.xlsx'))
        r = subprocess.run([sys.executable, os.path.join(HERE, 'convert_template.py'), os.path.join(t, 'moved.xlsx'), os.path.join(t, 'o')], capture_output=True, text=True)
        assert r.returncode == 0
        assert pd.read_csv(os.path.join(t, 'o', 'patients.csv')).equals(pd.read_csv(os.path.join(t, 'ref', 'patients.csv')))
        for cell, val in (('G3', 'Heart dose'), ('B3', 'Mean heart dose (Gy)')):   # renamed, then duplicated header
            wb = openpyxl.load_workbook(ex); wb['Patients'][cell] = val; wb.save(os.path.join(t, 'bad.xlsx'))
            o = os.path.join(t, 'o_' + cell)
            r = subprocess.run([sys.executable, os.path.join(HERE, 'convert_template.py'), os.path.join(t, 'bad.xlsx'), o], capture_output=True, text=True)
            assert r.returncode == 1 and ('missing or renamed' in r.stderr or 'repeated' in r.stderr) and not os.path.exists(os.path.join(o, 'patients.csv'))

@test
def converter_rejects_fractional_or_post_treatment_baseline_day_and_writes_nothing():
    import openpyxl
    ex = os.path.join(HERE, 'examples', 'synthetic_filled_template.xlsx')
    with tempfile.TemporaryDirectory() as t:
        for v, text in ((-54.7, '-54.7'), (54, 'must be before day 0'), (0, 'must be before day 0')):
            wb = openpyxl.load_workbook(ex); ws = wb['Baseline']; ws['A4'] = 'S001'; ws['D4'] = v; wb.save(os.path.join(t, 'f.xlsx'))
            o = os.path.join(t, f'o{v}')
            r = subprocess.run([sys.executable, os.path.join(HERE, 'convert_template.py'), os.path.join(t, 'f.xlsx'), o], capture_output=True, text=True)
            assert r.returncode == 1 and text in r.stderr and not os.path.exists(os.path.join(o, 'patients.csv')), r.stderr

@test
def converter_checks_recorded_baseline_against_the_inventory():
    import openpyxl
    ex = os.path.join(HERE, 'examples', 'synthetic_filled_template.xlsx')
    E = pd.read_csv(os.path.join(HERE, 'data', 'examinations.csv'), keep_default_na=False)
    pid = 'S001'; pre = E[(E.id == pid) & (E.day < 0)]
    cols = {'B': pre[pre.modality == 'CT'].day, 'C': pre[(pre.modality == 'CT') & (pre.contrast == 'Y')].day,
            'D': pre[pre.modality == 'Echo'].day, 'E': pre[pre.modality == 'MPI'].day, 'F': pre[pre.modality == 'ECG'].day}
    true = {c: (int(d.max()) if len(d) else None) for c, d in cols.items()}
    assert true['B'] is not None
    with tempfile.TemporaryDirectory() as t:
        def conv(vals, name):
            wb = openpyxl.load_workbook(ex); ws = wb['Baseline']; ws['A4'] = pid
            for c, v in vals.items(): ws[f'{c}4'] = v
            wb.save(os.path.join(t, name + '.xlsx'))
            return subprocess.run([sys.executable, os.path.join(HERE, 'convert_template.py'), os.path.join(t, name + '.xlsx'), os.path.join(t, name)],
                                  capture_output=True, text=True)
        r = conv(true, 'ok'); assert r.returncode == 0, r.stderr                         # matching baseline converts
        r = conv({**true, 'B': true['B'] - 7}, 'wrong')                                  # a different (earlier) day stops
        assert r.returncode == 1 and 'closest pre-treatment examination' in r.stderr and not os.path.exists(os.path.join(t, 'wrong', 'patients.csv'))
        r = conv({**true, 'B': None}, 'blank')                                           # blank despite an examination stops
        assert r.returncode == 1 and 'is blank' in r.stderr


@test
def nonfinite_and_implausible_numbers_are_rejected():
    for col, val, text in (('age', -20, 'age'), ('age', np.inf, 'age'), ('mhd_gy', np.inf, 'mhd_gy'), ('mhd_gy', 1e6, 'mhd_gy'),
                           ('fu_days', 400.5, 'fu_days'), ('fu_days', np.nan, 'fu_days')):
        p = PAT.copy(); p[col] = val
        raises(lambda: run([], [], pat=p), text)
    for day in (np.inf, -np.inf, 1e200, 12.5, 10 ** 7, '99999999999999999999'):
        raises(lambda: run([('A', 'CT', day, 'N', 'x')], []), 'day not a finite whole number')
    raises(lambda: run(BASE, [('A', np.inf, 'Cardiomegaly', 'CT', 1)]), 'interval must be 0-4')

@test
def empty_ids_are_rejected_even_when_consistent():
    p = PAT.copy(); p['id'] = ''
    raises(lambda: run([('', 'CT', -20, 'N', 'x')], [('', 0, 'Cardiomegaly', 'CT', 1)], pat=p), 'empty or missing patient id')
    p['id'] = np.nan
    raises(lambda: run([], [], pat=p), 'empty or missing patient id')

@test
def reviewed_examination_days_must_be_eligible():
    ok = run(BASE, [('A', 0, 'Cardiomegaly', 'CT', 1)])[2]
    cd = pd.DataFrame([('A', 0, 'Cardiomegaly', 'CT', 1, '60')], columns=CDC + ['exam_days'])
    p, ex, cd, log = fw.validate(PAT, pd.DataFrame(BASE, columns=EXC), cd)
    inv, _ = fw.build_inventory(p, ex); base = fw.baselines(inv)
    c, q = fw.construct(cd, inv, base, fw.risk_set(p))
    assert value(c, 'Cardiomegaly') == 1.0
    cd2 = cd.assign(exam_days='61')                                 # no examination on day 61
    c, q = fw.construct(cd2, inv, base, fw.risk_set(p))
    assert value(c, 'Cardiomegaly') is None and any('reviewed examination' in x[2] for x in q)
    cd3 = pd.DataFrame([('A', 0, 'Increased RV/LV diameter ratio', 'CT', 1, '60')], columns=CDC + ['exam_days'])
    c, q = fw.construct(fw.validate(PAT, pd.DataFrame(BASE + [('A', 'CT', 100, 'Y', 'z')], columns=EXC), cd3)[2],
                        *(lambda i: (i, fw.baselines(i)))(fw.build_inventory(PAT, fw.validate(PAT, pd.DataFrame(BASE + [('A', 'CT', 100, 'Y', 'z')], columns=EXC), cd3)[1])[0]), fw.risk_set(PAT))
    assert value(c, 'Increased RV/LV diameter ratio') is None         # day 60 is noncontrast

@test
def nonconverging_or_degenerate_model_is_not_reported():
    rng = np.random.default_rng(0); n = 40
    ad = pd.DataFrame(dict(id=np.repeat([f'P{i}' for i in range(n)], 2), interval=np.tile([0, 1], n),
                           phenotype='Cardiomegaly', value=np.tile([1.0, 0.0], n), age=70.0, female=0, mhd_gy=10.0,
                           fu_years=0.5, time_years=np.tile([0.25, 0.75], n)))
    ad['log_fu'] = np.log(ad.fu_years)
    R = fw.fit_models(ad).set_index('phenotype')
    assert R.loc['Cardiomegaly', 'model_status'].startswith('not modeled: covariate matrix')   # constant covariates
    ad['age'] = rng.normal(70, 5, len(ad)); ad['mhd_gy'] = rng.normal(10, 3, len(ad)); ad['female'] = rng.integers(0, 2, len(ad))
    ad['log_fu'] = np.log(rng.uniform(0.3, 0.5, len(ad)))
    R = fw.fit_models(ad).set_index('phenotype')                    # perfect separation by time
    assert R.loc['Cardiomegaly', 'model_status'] != 'modeled' or np.isfinite(R.loc['Cardiomegaly', 'time_OR'])


@test
def external_cohort_runs_without_a_reference():
    with tempfile.TemporaryDirectory() as t:
        d = os.path.join(t, 'ext'); os.makedirs(d)
        P = pd.read_csv(os.path.join(HERE, 'data', 'patients.csv')); keep = set(P.id[:25])
        ren = lambda s: s.map(lambda x: 'EXT' + x[1:])
        P[P.id.isin(keep)].assign(id=lambda x: ren(x.id)).to_csv(os.path.join(d, 'patients.csv'), index=False)
        for f in ('examinations.csv', 'interval_codes.csv'):
            x = pd.read_csv(os.path.join(HERE, 'data', f), keep_default_na=False); x = x[x.id.isin(keep)]
            x.assign(id=ren(x.id)).to_csv(os.path.join(d, f), index=False)
        r = subprocess.run([sys.executable, os.path.join(HERE, 'run_demo.py'), '--data', d, '--out', os.path.join(t, 'out')], capture_output=True, text=True)
        assert r.returncode == 0 and 'PASS' not in r.stdout and 'FAIL' not in r.stdout
        assert len(pd.read_csv(os.path.join(t, 'out', 'cell_status.csv'))) > 0


failed = 0
for t in TESTS:
    try:
        t(); print('ok  ', t.__name__)
    except Exception as e:
        failed += 1; print('FAIL', t.__name__, '-', type(e).__name__, e)
print(f'All {len(TESTS)} tests passed' if not failed else f'{failed} of {len(TESTS)} tests failed')
sys.exit(1 if failed else 0)
```
