## Supplementary material for "From Routine Care to Longitudinal Multimodality Cardiovascular Phenotyping After Thoracic Radiotherapy: A Methodological Framework": Analysis code and computational reproducibility package: README.md

# 01 Primary models and original sensitivity analyses.

Reproduces: Table 4 and Figure 4 (primary GEE models), Supplementary Table S4 and S4 (continued),  
leave-one-patient-out refits (Section 3.5, Table 5).  
Outputs: output/Table4.csv, output/TableS4.csv, output/TableS4_continued.csv, output/leave_one_out.csv,  
         output/estimates_long.csv (numeric estimates used by 03 and 11).

Run from the package root: `python 01_primary_models/run.py`
