## Supplementary material for "From Routine Care to Longitudinal Multimodality Cardiovascular Phenotyping After Thoracic Radiotherapy: A Methodological Framework": Analysis code and computational reproducibility package: run.py

```
"""01 Primary models and original sensitivity analyses.

Reproduces: Table 4 and Figure 4 (primary GEE models), Supplementary Table S4 and S4 (continued),
leave-one-patient-out refits (Section 3.5, Table 5).
Outputs: output/Table4.csv, output/TableS4.csv, output/TableS4_continued.csv, output/leave_one_out.csv,
         output/estimates_long.csv (numeric estimates used by 03 and 11).
"""
import os, sys
sys.path.insert(0, os.path.dirname(os.path.dirname(os.path.abspath(__file__))))
import numpy as np, pandas as pd
from common.study import *

OUT = outdir(__file__)
ORDER = ['Pericardial effusion', 'Pericardial thickening', 'Cardiomegaly', 'Coronary calcification progression',
         'Thoracic aortic calcification progression', 'Valvular calcification progression',
         'Pulmonary artery enlargement', 'RV/LV ratio >1 (contrast CT)', 'Reduced LV systolic function', 'RWMA',
         'Global hypokinesis', 'Diastolic dysfunction', 'LV dilation', 'Valvular dysfunction',
         'Pulmonary hypertension', 'Conduction abnormality', 'Arrhythmia']
MODALITY_LABEL = {'Pericardial effusion': 'CT/Echo', 'RV/LV ratio >1 (contrast CT)': 'Contrast CT',
                  'Reduced LV systolic function': 'Echo/MPI', 'Conduction abnormality': 'ECG', 'Arrhythmia': 'ECG'}
CT_PH = MODALITY['CT'][1:]          # CT phenotypes modeled in Table S4 (continued)
CTCOL = ['ct_0_6mo', 'ct_6_12mo', 'ct_1_2y', 'ct_2_5y', 'ct_gt5y']


def modality(ph):
    if ph in MODALITY_LABEL: return MODALITY_LABEL[ph]
    return 'CT' if ph in MODALITY['CT'] else 'Echo'


t4, s4, s4c, loo, longr = [], [], [], [], []
for ph in ORDER:
    d = phenotype(ph); npos = int(d.value.sum())
    r = {'Phenotype': label(ph), 'Modality': modality(ph),
         'Patients / obs. / positive': f"{d.ID.nunique()} / {len(d)} / {npos}",
         'Patients with ≥1 positive': int(d[d.value == 1].ID.nunique())}
    r.update({c: '—' for c in ['Unadjusted OR per year', 'P (unadjusted)', 'Adjusted OR per year', 'P (time)',
                               'Adjusted OR per 10 Gy MHD', 'P (MHD)']})
    if npos >= 5:
        b, V, _ = fit(d, cols=[np.ones(len(d)), MID[d.k.values]])
        e = est(b, V, 1); r['Unadjusted OR per year'] = ci(e); r['P (unadjusted)'] = pfmt(e['p'])
    if npos >= 10:
        b, V, a = fit(d); et, em = est(b, V, TIME), est(b, V, MHD)
        r.update({'Adjusted OR per year': ci(et), 'P (time)': pfmt(et['p']),
                  'Adjusted OR per 10 Gy MHD': ci(em), 'P (MHD)': pfmt(em['p'])})
        longr += [long_row(ph, 'primary', 'time', et), long_row(ph, 'primary', 'MHD', em)]
        s = {'Phenotype': label(ph), 'Primary: OR per year': ci(et, True), 'Primary: OR per 10 Gy MHD': ci(em, True)}

        def run(analysis, dd, cols=None, dose_label=None):
            bb, VV, _ = fit(dd, cols)
            return est(bb, VV, TIME), est(bb, VV, MHD)

        # ordinal interval index 1-5 in place of years
        e1, _ = run('ordinal', d, base_columns(d, time=d.k.values + 1.0))
        s['Ordinal interval: OR per interval'] = ci(e1, True); longr.append(long_row(ph, 'ordinal interval index', 'time', e1))
        # heart V20 / V30 per 10 percentage points in place of MHD (V20 missing in one patient)
        for v in ('V20', 'V30'):
            dd = d[P.loc[d.ID, v].notna().values]
            cols = base_columns(dd); cols[MHD] = P.loc[dd.ID, v].values / 10
            _, ev = run(v, dd, cols); s[f'{v}: OR per 10%'] = ci(ev, True); longr.append(long_row(ph, f'heart {v}', 'MHD', ev))
        # excluding 12 patients with prior surgery
        dd = d[P.loc[d.ID, 'surgery'].values != 1]
        e1, e2 = run('surgery', dd)
        s['Excl. surgery: OR per year'] = ci(e1, True); s['Excl. surgery: OR per 10 Gy MHD'] = ci(e2, True)
        longr += [long_row(ph, 'excluding prior surgery', 'time', e1), long_row(ph, 'excluding prior surgery', 'MHD', e2)]
        # excluding observations from the interval in which a second thoracic RT course began onward (3 patients)
        dd = d[~(d.k.values >= P.loc[d.ID, 'rt2_interval'].fillna(99).values)].reset_index(drop=True)
        e1, e2 = run('rt2', dd)
        s['Excl. after second RT course: OR per year'] = ci(e1, True); s['Excl. after second RT course: OR per 10 Gy MHD'] = ci(e2, True)
        longr += [long_row(ph, 'excluding post-second-course intervals', 'time', e1),
                  long_row(ph, 'excluding post-second-course intervals', 'MHD', e2)]
        s4.append(s)
        # log number of CT examinations in place of log follow-up time (CT phenotypes)
        if ph in CT_PH:
            cols = base_columns(d); cols[5] = np.log(np.array([CTN.loc[i, CTCOL[k]] for i, k in zip(d.ID, d.k)], float))
            bb, VV, _ = fit(d, cols); e1, e2, e3 = est(bb, VV, TIME), est(bb, VV, MHD), est(bb, VV, 5)
            s4c.append({'Phenotype': label(ph), 'Primary: OR per year': ci(et, True), 'Primary: OR per 10 Gy MHD': ci(em, True),
                        'CT-count adjusted: OR per year': ci(e1, True), 'CT-count adjusted: OR per 10 Gy MHD': ci(e2, True),
                        'OR per unit log CT count': ci(e3, True)})
            longr += [long_row(ph, 'CT-count adjustment', 'time', e1), long_row(ph, 'CT-count adjustment', 'MHD', e2)]
        # leave-one-patient-out: refit excluding, in turn, each patient with a positive observation
        for j, term in ((TIME, 'time'), (MHD, 'MHD')):
            es = []
            for pid in d[d.value == 1].ID.unique():
                dd = d[d.ID != pid].reset_index(drop=True); bb, VV, _ = fit(dd); es.append(est(bb, VV, j))
            loo.append({'phenotype': ph, 'term': term, 'refits': len(es), 'refits with P < 0.05': sum(e['p'] < 0.05 for e in es),
                        'OR range': f"{min(e['OR'] for e in es):.2f}–{max(e['OR'] for e in es):.2f}"})
    t4.append(r)

pd.DataFrame(t4).to_csv(os.path.join(OUT, 'Table4.csv'), index=False)
pd.DataFrame(s4).to_csv(os.path.join(OUT, 'TableS4.csv'), index=False)
pd.DataFrame(s4c).to_csv(os.path.join(OUT, 'TableS4_continued.csv'), index=False)
pd.DataFrame(loo).to_csv(os.path.join(OUT, 'leave_one_out.csv'), index=False)
pd.DataFrame(longr).to_csv(os.path.join(OUT, 'estimates_long.csv'), index=False)
print(pd.DataFrame(t4)[['Phenotype', 'Adjusted OR per year', 'Adjusted OR per 10 Gy MHD']].to_string(index=False))
```
