## Supplementary material for "From Routine Care to Longitudinal Multimodality Cardiovascular Phenotyping After Thoracic Radiotherapy: A Methodological Framework": Analysis code and computational reproducibility package: README.md

# 02 Follow-up, examination availability and added cohort descriptors.

Reproduces: Table 3 (patients followed, died, censored and with an evaluable examination, by modality and  
interval); follow-up rows of Supplementary Table S3; follow-up durations (Section 3.1); availability counts in  
Section 3.3; diabetes, hyperlipidemia, COPD and concurrent-regimen rows added to Table 1.  
Outputs: output/Table3.csv, output/Table1_additions.csv, output/text_values.csv

Run from the package root: `python 02_followup_and_cohort/run.py`
