## Supplementary material for "From Routine Care to Longitudinal Multimodality Cardiovascular Phenotyping After Thoracic Radiotherapy: A Methodological Framework": Analysis code and computational reproducibility package: run.py

```
"""02 Follow-up, examination availability and added cohort descriptors.

Reproduces: Table 3 (patients followed, died, censored and with an evaluable examination, by modality and
interval); follow-up rows of Supplementary Table S3; follow-up durations (Section 3.1); availability counts in
Section 3.3; diabetes, hyperlipidemia, COPD and concurrent-regimen rows added to Table 1.
Outputs: output/Table3.csv, output/Table1_additions.csv, output/text_values.csv
"""
import os, sys
sys.path.insert(0, os.path.dirname(os.path.dirname(os.path.abspath(__file__))))
import numpy as np, pandas as pd
from common.study import *

OUT = outdir(__file__)
W = wide()

# ---- Table 3 ----
followed = [int((P.fu_days_rt >= START[k]).sum()) for k in range(5)]
# Each patient exits once. A death in a later interval remains in the cutoff total.
last = np.searchsorted(START, P.fu_days_rt.to_numpy(), side='right') - 1
death_at_exit = P.death_interval.eq(last).fillna(False).to_numpy(dtype=bool)
died = np.bincount(last[death_at_exit], minlength=len(START)).tolist()
censored = np.bincount(last[~death_at_exit], minlength=len(START)).tolist()
ev = {m: W[cols].notna().any(axis=1).groupby(level='k').sum().reindex(
    range(len(START)), fill_value=0).astype(int).tolist() for m, cols in MODALITY.items()}
rows = [['Followed at interval start, n'] + followed, ['Died during interval, n'] + died,
        ['Censored during interval, n'] + censored]
names = {'CT': 'Evaluable CT, n (%)', 'Echocardiography': 'Evaluable echocardiography, n (%)',
         'MPI': 'Evaluable MPI (perfusion), n (%)', 'ECG': 'Evaluable ECG, n (%)'}
for m in ['CT', 'Echocardiography', 'MPI', 'ECG']:
    rows.append([names[m]] + [npct(ev[m][k], n) if n else '0 (N/A)' for k, n in enumerate(followed)])
pd.DataFrame(rows, columns=[''] + INTERVALS).to_csv(os.path.join(OUT, 'Table3.csv'), index=False)

# ---- Table 1 additions ----
n = len(COV)
t1 = [['Diabetes mellitus', npct(int(COV.DM.sum()), n, 1)], ['Hyperlipidemia', npct(int(COV.HLD.sum()), n, 1)],
      ['Chronic obstructive pulmonary disease', npct(int(COV.COPD.sum()), n, 1)]]
grp = {'Carboplatin/paclitaxel': 'Carboplatin/paclitaxel', 'Carboplatin/etoposide': 'Carboplatin/etoposide ± atezolizumab',
       'Carboplatin/etoposide/atezolizumab': 'Carboplatin/etoposide ± atezolizumab', 'Cisplatin/etoposide': 'Cisplatin/etoposide',
       'Carboplatin/pemetrexed': 'Carboplatin/pemetrexed ± pembrolizumab',
       'Carboplatin/pemetrexed/pembrolizumab': 'Carboplatin/pemetrexed ± pembrolizumab',
       'Carboplatin alone': 'Carboplatin alone', 'Other': 'Other', 'No concurrent chemotherapy': 'None'}
reg = COV.regimen.map(grp).value_counts()
for r in ['Carboplatin/paclitaxel', 'Carboplatin/etoposide ± atezolizumab', 'Cisplatin/etoposide',
          'Carboplatin/pemetrexed ± pembrolizumab', 'Carboplatin alone', 'Other', 'None']:
    t1.append(['Concurrent chemotherapy regimen: ' + r, npct(int(reg.get(r, 0)), n, 1)])
pd.DataFrame(t1, columns=['Characteristic', 'Overall (N = 86)']).to_csv(os.path.join(OUT, 'Table1_additions.csv'), index=False)

# ---- values quoted in the text ----
q = lambda s: f"{s.median():.1f} (IQR {s.quantile(.25):.1f}–{s.quantile(.75):.1f})"
months = P.fu_days_rt / 30.44; alive = P.dead_by_cutoff == 0
ctk = W[MODALITY['CT']].notna().any(axis=1).groupby('ID').sum()
eck = W[MODALITY['Echocardiography']].notna().any(axis=1).groupby('ID').sum()
eck = eck[eck > 0]
ecgk = W['Arrhythmia'].notna().groupby('ID').sum(); ecgk = ecgk[ecgk > 0]
fct = CTN[['ct_0_6mo', 'ct_6_12mo', 'ct_1_2y', 'ct_2_5y', 'ct_gt5y']].sum(axis=1)   # all 86 patients (2 had none)
atrisk = sum(followed)
tv = [
    ('Follow-up, all patients, months, median (IQR)', q(months)),
    ('Patients alive at end of follow-up, n', int(alive.sum())),
    ('Follow-up, survivors, months, median (IQR)', q(months[alive])),
    ('Patients with CT observations in >=3 intervals', f"{int((ctk >= 3).sum())} of {len(P)}"),
    ('Patients with follow-up echocardiography contributing one interval', f"{int((eck == 1).sum())} of {len(eck)}"),
    ('Patients with follow-up ECG contributing one interval', f"{int((ecgk == 1).sum())} of {len(ecgk)}"),
    ('Follow-up CT examinations: total; patients with >=1; per patient across all 86, median (IQR)',
     f"{int(fct.sum())}; {int((fct > 0).sum())} patients; median {fct.median():.0f} (IQR {fct.quantile(.25):.0f}–{fct.quantile(.75):.0f})"),
    ('At-risk patient-intervals', atrisk),
    ('Evaluable CT among at-risk patient-intervals', npct(sum(ev['CT']), atrisk)),
    ('Evaluable echocardiography among at-risk patient-intervals', npct(sum(ev['Echocardiography']), atrisk)),
    ('Evaluable ECG among at-risk patient-intervals', npct(sum(ev['ECG']), atrisk)),
    ('Follow-up MPI examinations in at-risk intervals (patients)', f"{sum(ev['MPI'])} ({int(W['Perfusion abnormality'].notna().groupby('ID').any().sum())})"),
    ('Follow-up MPI examinations, all recorded (patients)', f"{int(L[L.phenotype == 'Perfusion abnormality'].value.notna().sum())} ({L[(L.phenotype == 'Perfusion abnormality') & L.value.notna()].ID.nunique()})"),
    ('Deaths by 31 Dec 2025', int(P.dead_by_cutoff.sum())),
]
pd.DataFrame(tv, columns=['quantity', 'value']).to_csv(os.path.join(OUT, 'text_values.csv'), index=False)
print(pd.DataFrame(rows, columns=[''] + INTERVALS).to_string(index=False)); print(pd.DataFrame(tv).to_string(index=False, header=False))
```
