## Supplementary material for "From Routine Care to Longitudinal Multimodality Cardiovascular Phenotyping After Thoracic Radiotherapy: A Methodological Framework": Analysis code and computational reproducibility package: README.md

# 03 Multiplicity adjustment (Benjamini-Hochberg false discovery rate).

Reproduces: Supplementary Table S6; q values in Section 3.5, Table 5 and the Abstract; family-wise  
(time-only and MHD-only) q values in the Table S6 footnote.  
Outputs: output/TableS6.csv, output/fdr_long.csv

Run from the package root: `python 03_multiplicity_FDR/run.py`
