## Supplementary material for "From Routine Care to Longitudinal Multimodality Cardiovascular Phenotyping After Thoracic Radiotherapy: A Methodological Framework": Analysis code and computational reproducibility package: run.py

```
"""03 Multiplicity adjustment (Benjamini-Hochberg false discovery rate).

Reproduces: Supplementary Table S6; q values in Section 3.5, Table 5 and the Abstract; family-wise
(time-only and MHD-only) q values in the Table S6 footnote.
Outputs: output/TableS6.csv, output/fdr_long.csv
"""
import os, sys
sys.path.insert(0, os.path.dirname(os.path.dirname(os.path.abspath(__file__))))
import numpy as np, pandas as pd
from common.study import *

OUT = outdir(__file__)


def bh(p):
    """Benjamini-Hochberg adjusted P values (q values)."""
    p = np.asarray(p, float); m = len(p); o = np.argsort(p)
    q = np.empty(m); q[o] = np.minimum.accumulate((p[o] * m / np.arange(1, m + 1))[::-1])[::-1]
    return np.minimum(q, 1)


res = {}
for ph in MODELED:
    d = phenotype(ph); b, V, _ = fit(d); res[ph] = (int(d.value.sum()), est(b, V, TIME), est(b, V, MHD))
rows = [(ph, t, res[ph][1 if t == 'time' else 2]['p']) for t in ('time', 'MHD') for ph in MODELED]
F = pd.DataFrame(rows, columns=['phenotype', 'term', 'p'])
F['q_all22'] = bh(F.p)                                            # across all 22 coefficients (primary)
F['q_within_family'] = np.r_[bh(F.p[F.term == 'time']), bh(F.p[F.term == 'MHD'])]
F.to_csv(os.path.join(OUT, 'fdr_long.csv'), index=False)
Q = F.set_index(['phenotype', 'term'])
s6 = [{'Phenotype': label(ph), 'Positive obs.': res[ph][0],
       'OR per year (95% CI)': ci(res[ph][1]), 'P (time)': pfmt(res[ph][1]['p']), 'q (FDR, time)': pfmt(Q.loc[(ph, 'time'), 'q_all22']),
       'OR per 10 Gy MHD (95% CI)': ci(res[ph][2]), 'P (MHD)': pfmt(res[ph][2]['p']), 'q (FDR, MHD)': pfmt(Q.loc[(ph, 'MHD'), 'q_all22'])}
      for ph in MODELED]
pd.DataFrame(s6).to_csv(os.path.join(OUT, 'TableS6.csv'), index=False)
print(pd.DataFrame(s6).to_string(index=False))
sig = F[F.p < 0.05]
print('\nWithin-family q for nominally significant associations:\n', sig[['phenotype', 'term', 'q_within_family']].round(3).to_string(index=False))
```
