## Supplementary material for "From Routine Care to Longitudinal Multimodality Cardiovascular Phenotyping After Thoracic Radiotherapy: A Methodological Framework": Analysis code and computational reproducibility package: README.md

# 04 Alternative time assignments for the open-ended >5-year interval.

Reproduces: Supplementary Table S7 and the related text in Section 3.5 (six time associations remain  
significant; ORs per 10 Gy MHD change by at most 0.05).  
Outputs: output/TableS7.csv, output/estimates_long.csv

Run from the package root: `python 04_alternative_time_assignment/run.py`
