## Supplementary material for "From Routine Care to Longitudinal Multimodality Cardiovascular Phenotyping After Thoracic Radiotherapy: A Methodological Framework": Analysis code and computational reproducibility package: run.py

```
"""04 Alternative time assignments for the open-ended >5-year interval.

Reproduces: Supplementary Table S7 and the related text in Section 3.5 (six time associations remain
significant; ORs per 10 Gy MHD change by at most 0.05).
Outputs: output/TableS7.csv, output/estimates_long.csv
"""
import os, sys
sys.path.insert(0, os.path.dirname(os.path.dirname(os.path.abspath(__file__))))
import numpy as np, pandas as pd
from common.study import *

OUT = outdir(__file__)
CHOICES = [('6.0 years (primary)', 6.0), ('7.0 years', 7.0), ('8.0 years', 8.0), ('Patient-specific', None)]
rows, longr, dmhd = [], [], []
for ph in MODELED:
    d = phenotype(ph); k = d.k.values.astype(int); fu_y = P.loc[d.ID, 'fu_days_rt'].values / 365.25
    r = {'Phenotype': label(ph)}; mhd = []
    for lab, t5 in CHOICES:
        t = MID[k].copy()
        # patient-specific: midpoint between 5 years and the end of the patient's follow-up
        t[k == 4] = t5 if t5 is not None else (5 + np.maximum(fu_y[k == 4], 5)) / 2
        b, V, _ = fit(d, base_columns(d, time=t)); et, em = est(b, V, TIME), est(b, V, MHD)
        r[lab] = ci(et, True); mhd.append(em['OR'])
        if t5 != 6.0:
            longr += [long_row(ph, '>5-year interval at ' + lab, 'time', et), long_row(ph, '>5-year interval at ' + lab, 'MHD', em)]
    rows.append(r); dmhd.append((ph, max(abs(np.array(mhd) - mhd[0]))))
pd.DataFrame(rows).to_csv(os.path.join(OUT, 'TableS7.csv'), index=False)
pd.DataFrame(longr).to_csv(os.path.join(OUT, 'estimates_long.csv'), index=False)
print(pd.DataFrame(rows).to_string(index=False))
dose = ['Pericardial effusion', 'Cardiomegaly', 'Reduced LV systolic function']
print('\nMaximum change in OR per 10 Gy MHD (three dose associations):', round(max(v for p, v in dmhd if p in dose), 3))
```
