## Supplementary material for "From Routine Care to Longitudinal Multimodality Cardiovascular Phenotyping After Thoracic Radiotherapy: A Methodological Framework": Analysis code and computational reproducibility package: README.md

# 05 Follow-up interval modeled as a categorical variable.

Reproduces: Supplementary Table S8 and the related text in Section 3.5.  
Reference = first year after radiotherapy start (0-6 and 6-12 months combined); overall P = robust Wald test.  
For valvular dysfunction all 3 evaluable >5-year observations were positive, so 2-5 and >5 years are combined (2-df test).  
Outputs: output/TableS8.csv, output/estimates_long.csv

Run from the package root: `python 05_categorical_intervals/run.py`
