## Supplementary material for "From Routine Care to Longitudinal Multimodality Cardiovascular Phenotyping After Thoracic Radiotherapy: A Methodological Framework": Analysis code and computational reproducibility package: run.py

```
"""05 Follow-up interval modeled as a categorical variable.

Reproduces: Supplementary Table S8 and the related text in Section 3.5.
Reference = first year after radiotherapy start (0-6 and 6-12 months combined); overall P = robust Wald test.
For valvular dysfunction all 3 evaluable >5-year observations were positive, so 2-5 and >5 years are combined (2-df test).
Outputs: output/TableS8.csv, output/estimates_long.csv
"""
import os, sys
sys.path.insert(0, os.path.dirname(os.path.dirname(os.path.abspath(__file__))))
import numpy as np, pandas as pd
from scipy.stats import chi2
from common.study import *

OUT = outdir(__file__)
rows, longr = [], []
for ph in MODELED:
    d = phenotype(ph); k = d.k.values.astype(int); bc = base_columns(d)
    combine = ph == 'Valvular dysfunction'
    dummies = [(k == 2), (k >= 3)] if combine else [(k == 2), (k == 3), (k == 4)]
    X = [bc[0]] + [x.astype(float) for x in dummies] + bc[2:]
    b, V, _ = fit(d, X); nd = len(dummies); j = np.arange(1, nd + 1)
    W = b[j] @ np.linalg.solve(V[np.ix_(j, j)], b[j]); pg = chi2.sf(W, nd)
    em = est(b, V, nd + 3)                                   # MHD column after intercept, dummies, age, female
    cells = [ci(est(b, V, i), True) for i in j]
    if combine: cells = [cells[0], cells[1] + '‡', '—‡']
    rows.append({'Phenotype': label(ph), '1–2 years vs. first year': cells[0], '2–5 years vs. first year': cells[1],
                 '>5 years vs. first year': cells[2], 'Overall P': pfmt(pg), 'OR per 10 Gy MHD': ci(em, True)})
    longr += [dict(phenotype=ph, analysis='categorical time', term='time', OR=np.nan, lo=np.nan, hi=np.nan, p=pg),
              long_row(ph, 'categorical time', 'MHD', em)]
pd.DataFrame(rows).to_csv(os.path.join(OUT, 'TableS8.csv'), index=False)
pd.DataFrame(longr).to_csv(os.path.join(OUT, 'estimates_long.csv'), index=False)
print(pd.DataFrame(rows).to_string(index=False))
```
