## Supplementary material for "From Routine Care to Longitudinal Multimodality Cardiovascular Phenotyping After Thoracic Radiotherapy: A Methodological Framework": Analysis code and computational reproducibility package: README.md

# 06 Differential ascertainment: observation-probability models and inverse-probability-of-observation weighting.

Reproduces: Supplementary Tables S9 and S10 and the related text in Sections 2.5, 3.5 and 4.  
Patient-intervals at risk = alive and within the data-collection window at the interval start (299).  
Echocardiography availability counts resting LVEF only when it came from an echocardiogram.  
Outputs: output/TableS9.csv, output/TableS10.csv, output/estimates_long.csv

Run from the package root: `python 06_ascertainment_IPW/run.py`
