## Supplementary material for "From Routine Care to Longitudinal Multimodality Cardiovascular Phenotyping After Thoracic Radiotherapy: A Methodological Framework": Analysis code and computational reproducibility package: run.py

```
"""06 Differential ascertainment: observation-probability models and inverse-probability-of-observation weighting.

Reproduces: Supplementary Tables S9 and S10 and the related text in Sections 2.5, 3.5 and 4.
Patient-intervals at risk = alive and within the data-collection window at the interval start (299).
Echocardiography availability counts resting LVEF only when it came from an echocardiogram.
Outputs: output/TableS9.csv, output/TableS10.csv, output/estimates_long.csv
"""
import os, sys
sys.path.insert(0, os.path.dirname(os.path.dirname(os.path.abspath(__file__))))
import numpy as np, pandas as pd
from common.study import *
from common.gee import gee_logit

OUT = outdir(__file__)
W = wide(); G = W.index.to_frame(index=False)
k = G.k.values.astype(int); ids = G.ID.values
cvd = ((COV.CAD == 1) | (COV.CHF == 1)).astype(float)
ecog2 = (COV.ecog.fillna(0) >= 2).astype(float)            # missing ECOG (n = 7) treated as <2
s9, pred = {}, {}
for m in ['CT', 'Echocardiography', 'ECG']:
    ev = W[MODALITY[m]].notna().any(axis=1).astype(float).values
    X = [np.ones(len(G)), MID[k], P.loc[ids, 'age'].values / 10, P.loc[ids, 'female'].values, P.loc[ids, 'MHD'].values / 10,
         log_followup(ids, k)]
    if m != 'CT':   # comorbidities not included in the CT model (CT available in most intervals; extended model did not converge)
        X += [cvd.loc[ids].values, COV.loc[ids, 'HTN'].values.astype(float), COV.loc[ids, 'DM'].values.astype(float), ecog2.loc[ids].values]
    X = np.column_stack(X); b, V, _ = gee_logit(ev, X, ids)
    pred[m] = pd.Series(1 / (1 + np.exp(-X @ b)), index=W.index)
    s9[m] = [str(len(G)), npct(int(ev.sum()), len(G))] + [ci(est(b, V, j), True) for j in (4, 1, 2, 3, 5)] + \
            ([ci(est(b, V, j), True) for j in (6, 7, 8, 9)] if m != 'CT' else ['—'] * 4)
labs = ['Patient-intervals at risk, n', 'With an evaluable examination, n (%)', 'MHD, per 10 Gy', 'Time since radiotherapy start, per year',
        'Age, per 10 years', 'Female sex', 'Log follow-up time within the interval', 'Coronary artery disease or heart failure',
        'Hypertension', 'Diabetes mellitus', 'ECOG performance status ≥2']
pd.DataFrame({'Variable': labs, 'CT': s9['CT'], 'Echocardiography': s9['Echocardiography'], 'ECG': s9['ECG']}).to_csv(
    os.path.join(OUT, 'TableS9.csv'), index=False)

s10, longr, diag = [], [], []
for ph, m in [('Reduced LV systolic function', 'Echocardiography'), ('Valvular dysfunction', 'Echocardiography'),
              ('Conduction abnormality', 'ECG'), ('Arrhythmia', 'ECG')]:
    d = phenotype(ph)
    pr = pred[m].reindex(pd.MultiIndex.from_frame(d[['ID', 'k']])).values
    if not (np.all(np.isfinite(pr)) and np.all((pr > 0) & (pr <= 1))):
        sys.exit(f'IPW {ph}: observation probabilities missing, nonfinite or outside (0, 1]')
    w = 1 / pr; w = w / w.mean()   # normalized to mean 1 (no truncation, as published)
    ess = w.sum() ** 2 / (w ** 2).sum()
    diag.append(dict(phenotype=label(ph), modality=m, n=len(w), p_min=pr.min(), p_max=pr.max(), w_min=w.min(), w_max=w.max(),
                     effective_sample_size=ess, ess_fraction=ess / len(w), weights_above_10=int((w > 10).sum())))
    b0, V0, _ = fit(d, corr='independence'); b1, V1, _ = fit(d, w=w, corr='independence')
    s10.append({'Phenotype': label(ph), 'Unweighted: OR per year': ci(est(b0, V0, TIME), True),
                'Unweighted: OR per 10 Gy MHD': ci(est(b0, V0, MHD), True), 'Weighted: OR per year': ci(est(b1, V1, TIME), True),
                'Weighted: OR per 10 Gy MHD': ci(est(b1, V1, MHD), True), 'Weight range': f"{w.min():.2f}–{w.max():.2f}"})
    longr += [long_row(ph, 'inverse-probability weighting', 'time', est(b1, V1, TIME)),
              long_row(ph, 'inverse-probability weighting', 'MHD', est(b1, V1, MHD))]
pd.DataFrame(s10).to_csv(os.path.join(OUT, 'TableS10.csv'), index=False)
pd.DataFrame(longr).to_csv(os.path.join(OUT, 'estimates_long.csv'), index=False)
pd.DataFrame(diag).to_csv(os.path.join(OUT, 'ipw_diagnostics.csv'), index=False)   # overlap, extreme weights, effective sample size
print(pd.read_csv(os.path.join(OUT, 'TableS9.csv')).to_string(index=False)); print(pd.DataFrame(s10).to_string(index=False))
```
