## Supplementary material for "From Routine Care to Longitudinal Multimodality Cardiovascular Phenotyping After Thoracic Radiotherapy: A Methodological Framework": Analysis code and computational reproducibility package: README.md

# 07 Pericardial effusion by imaging modality; source of LVEF observations.

Reproduces: Supplementary Table S11, its footnote (sources of positive observations, concordance when both  
modalities were available, echocardiography-only LVEF analysis) and the related text in Section 3.5.  
Outputs: output/TableS11.csv, output/footnote_values.csv, output/estimates_long.csv

Run from the package root: `python 07_effusion_by_modality/run.py`
