## Supplementary material for "From Routine Care to Longitudinal Multimodality Cardiovascular Phenotyping After Thoracic Radiotherapy: A Methodological Framework": Analysis code and computational reproducibility package: run.py

```
"""07 Pericardial effusion by imaging modality; source of LVEF observations.

Reproduces: Supplementary Table S11, its footnote (sources of positive observations, concordance when both
modalities were available, echocardiography-only LVEF analysis) and the related text in Section 3.5.
Outputs: output/TableS11.csv, output/footnote_values.csv, output/estimates_long.csv
"""
import os, sys
sys.path.insert(0, os.path.dirname(os.path.dirname(os.path.abspath(__file__))))
import numpy as np, pandas as pd
from common.study import *

OUT = outdir(__file__)
eff = phenotype('Pericardial effusion')
S = MOD.loc[pd.MultiIndex.from_frame(eff[['ID', 'k']])].reset_index(); S['value'] = eff.value.values   # primary-analysis intervals only


def model(df, col):
    dd = df[df[col].notna()].sort_values(['ID', 'k']).reset_index(drop=True).assign(value=lambda x: x[col])
    b, V, _ = fit(dd); return dd, est(b, V, TIME), est(b, V, MHD)


S2 = S.copy(); S2['combined_echo_positive'] = np.where(S2.effusion_echo == 1, 1.0, S2.value)
rows, longr = [], []
for lab, df, col in [('Combined phenotype (primary)', S, 'value'), ('CT component only', S, 'effusion_ct'),
                     ('Echocardiography component only', S, 'effusion_echo'),
                     ('Combined, every echocardiography-positive interval counted as positive', S2, 'combined_echo_positive')]:
    dd, et, em = model(df, col)
    rows.append({'Analysis': lab, 'Patients': dd.ID.nunique(), 'Obs.': len(dd), 'Positive obs.': int(dd.value.sum()),
                 'OR per year (95% CI)': ci(et, True), 'OR per 10 Gy MHD (95% CI)': ci(em, True)})
    if lab == 'CT component only':
        longr += [long_row('Pericardial effusion', 'CT component only', 'time', et), long_row('Pericardial effusion', 'CT component only', 'MHD', em)]
        print('CT component only, P for MHD =', pfmt(em['p']))
pd.DataFrame(rows).to_csv(os.path.join(OUT, 'TableS11.csv'), index=False)
pd.DataFrame(longr).to_csv(os.path.join(OUT, 'estimates_long.csv'), index=False)

pos = S[S.value == 1]
both = S[S.effusion_ct.notna() & S.effusion_echo.notna()]
lv = phenotype('Reduced LV systolic function')
LV = MOD.loc[pd.MultiIndex.from_frame(lv[['ID', 'k']])].reset_index(); LV['value'] = lv.value.values
lve = LV[LV.lvef_echo_assessed == 1].reset_index(drop=True); b, V, _ = fit(lve)
fv = [('Positive combined observations', len(pos)),
      ('  positive on CT alone (echo negative or not performed)', int(((pos.effusion_ct == 1) & (pos.effusion_echo != 1)).sum())),
      ('  positive on both CT and echocardiography', int(((pos.effusion_ct == 1) & (pos.effusion_echo == 1)).sum())),
      ('  positive on echocardiography alone', int(((pos.effusion_ct != 1) & (pos.effusion_echo == 1)).sum())),
      ('Intervals with both modalities', len(both)),
      ('  both negative', int(((both.effusion_ct == 0) & (both.effusion_echo == 0)).sum())),
      ('  CT alone positive', int(((both.effusion_ct == 1) & (both.effusion_echo == 0)).sum())),
      ('  echocardiography alone positive', int(((both.effusion_ct == 0) & (both.effusion_echo == 1)).sum())),
      ('  both positive', int(((both.effusion_ct == 1) & (both.effusion_echo == 1)).sum())),
      ('Echo-positive intervals classified negative in the combined phenotype', int(((S.effusion_echo == 1) & (S.value == 0)).sum())),
      ('LVEF decline positives derived from echocardiography', f"{int(lve.value.sum())} of {int(lv.value.sum())}"),
      ('LVEF decline, echocardiography only: patients / observations', f"{lve.ID.nunique()} / {len(lve)}"),
      ('LVEF decline, echocardiography only: OR per 10 Gy MHD', ci(est(b, V, MHD)))]
pd.DataFrame(fv, columns=['quantity', 'value']).to_csv(os.path.join(OUT, 'footnote_values.csv'), index=False)
print(pd.DataFrame(rows).to_string(index=False)); print(pd.DataFrame(fv).to_string(index=False, header=False))
```
