## Supplementary material for "From Routine Care to Longitudinal Multimodality Cardiovascular Phenotyping After Thoracic Radiotherapy: A Methodological Framework": Analysis code and computational reproducibility package: README.md

# 08 Additional adjustment for cardiovascular risk factors, comorbidities and systemic therapy.

Reproduces: Supplementary Table S12 and the related text in Section 3.5.  
Single additions: each of nine covariates added in turn to the primary model. A covariate is skipped when it  
causes complete separation (all positive observations at one level), as for hyperlipidemia with valvular  
calcification progression. Combined model: CAD/HF, hypertension, diabetes, current smoking, immunotherapy.  
Missing pack-years (n = 11) were replaced by the mean.  
Outputs: output/TableS12.csv, output/single_additions.csv, output/estimates_long.csv

Run from the package root: `python 08_additional_covariates/run.py`
