## Supplementary material for "From Routine Care to Longitudinal Multimodality Cardiovascular Phenotyping After Thoracic Radiotherapy: A Methodological Framework": Analysis code and computational reproducibility package: run.py

```
"""08 Additional adjustment for cardiovascular risk factors, comorbidities and systemic therapy.

Reproduces: Supplementary Table S12 and the related text in Section 3.5.
Single additions: each of nine covariates added in turn to the primary model. A covariate is skipped when it
causes complete separation (all positive observations at one level), as for hyperlipidemia with valvular
calcification progression. Combined model: CAD/HF, hypertension, diabetes, current smoking, immunotherapy.
Missing pack-years (n = 11) were replaced by the mean.
Outputs: output/TableS12.csv, output/single_additions.csv, output/estimates_long.csv
"""
import os, sys
sys.path.insert(0, os.path.dirname(os.path.dirname(os.path.abspath(__file__))))
import numpy as np, pandas as pd
from common.study import *

OUT = outdir(__file__)
C = pd.DataFrame(index=COV.index)
C['CAD or heart failure'] = ((COV.CAD == 1) | (COV.CHF == 1)).astype(float)
C['hypertension'] = COV.HTN.astype(float); C['diabetes'] = COV.DM.astype(float); C['hyperlipidemia'] = COV.HLD.astype(float)
C['current smoking'] = (COV.smoking == 'current').astype(float)
C['pack-years'] = (COV.pack_years / 10).fillna((COV.pack_years / 10).mean())
C['COPD'] = COV.COPD.astype(float); C['immunotherapy'] = COV.immunotherapy.astype(float)
C['carboplatin/paclitaxel'] = (COV.regimen == 'Carboplatin/paclitaxel').astype(float)
COMBINED = ['CAD or heart failure', 'hypertension', 'diabetes', 'current smoking', 'immunotherapy']

rows, single, longr = [], [], []
for ph in MODELED:
    d = phenotype(ph); y = d.value.values; bc = base_columns(d)
    b, V, _ = fit(d); pt, pm = est(b, V, TIME), est(b, V, MHD)
    res = []
    for c in C.columns:
        v = C.loc[d.ID, c].values
        binary = set(np.unique(v)) <= {0.0, 1.0}
        if binary and (y[v == 0].sum() == 0 or y[v == 1].sum() == 0):
            single.append(dict(phenotype=ph, covariate=c, note='not estimable: complete separation')); continue
        bb, VV, _ = fit(d, bc + [v]); et, em = est(bb, VV, TIME), est(bb, VV, MHD); res.append((et, em))
        single.append(dict(phenotype=ph, covariate=c, OR_time=et['OR'], p_time=et['p'], OR_MHD=em['OR'], p_MHD=em['p']))
        longr += [long_row(ph, 'adjustment for ' + c, 'time', et), long_row(ph, 'adjustment for ' + c, 'MHD', em)]
    bb, VV, _ = fit(d, bc + [C.loc[d.ID, c].values for c in COMBINED]); ct, cm = est(bb, VV, TIME), est(bb, VV, MHD)
    longr += [long_row(ph, 'combined covariate model', 'time', ct), long_row(ph, 'combined covariate model', 'MHD', cm)]
    rng = lambda j: f"{min(r[j]['OR'] for r in res):.2f}–{max(r[j]['OR'] for r in res):.2f} ({sum(r[j]['p'] < 0.05 for r in res)}/{len(res)})"
    rows.append({'Phenotype': label(ph), 'Primary: OR per year': ci(pt, True), 'Single additions: OR per year, range (n with P < 0.05)': rng(0),
                 'Combined model: OR per year': ci(ct, True), 'Primary: OR per 10 Gy MHD': ci(pm, True),
                 'Single additions: OR per 10 Gy MHD, range (n with P < 0.05)': rng(1), 'Combined model: OR per 10 Gy MHD': ci(cm, True)})
pd.DataFrame(rows).to_csv(os.path.join(OUT, 'TableS12.csv'), index=False)
pd.DataFrame(single).to_csv(os.path.join(OUT, 'single_additions.csv'), index=False)
pd.DataFrame(longr).to_csv(os.path.join(OUT, 'estimates_long.csv'), index=False)
print(pd.DataFrame(rows).to_string(index=False))
```
