## Supplementary material for "From Routine Care to Longitudinal Multimodality Cardiovascular Phenotyping After Thoracic Radiotherapy: A Methodological Framework": Analysis code and computational reproducibility package: README.md

# 09 Observations per patient, estimated working correlation, independence working correlation.

Reproduces: Supplementary Table S13 and the related text in Sections 2.5 and 3.5.  
Outputs: output/TableS13.csv, output/estimates_long.csv

Run from the package root: `python 09_working_correlation/run.py`
