## Supplementary material for "From Routine Care to Longitudinal Multimodality Cardiovascular Phenotyping After Thoracic Radiotherapy: A Methodological Framework": Analysis code and computational reproducibility package: run.py

```
"""09 Observations per patient, estimated working correlation, independence working correlation.

Reproduces: Supplementary Table S13 and the related text in Sections 2.5 and 3.5.
Outputs: output/TableS13.csv, output/estimates_long.csv
"""
import os, sys
sys.path.insert(0, os.path.dirname(os.path.dirname(os.path.abspath(__file__))))
import numpy as np, pandas as pd
from common.study import *

OUT = outdir(__file__)
rows, longr = [], []
for ph in MODELED:
    d = phenotype(ph); n = d.groupby('ID').size()
    _, _, alpha = fit(d)                                         # exchangeable alpha from the primary model
    b, V, _ = fit(d, corr='independence'); et, em = est(b, V, TIME), est(b, V, MHD)
    rows.append({'Phenotype': label(ph), 'Patients': d.ID.nunique(), 'Obs.': len(d),
                 'Obs. per patient, median (range)': f"{n.median():.0f} ({n.min()}–{n.max()})",
                 'Patients with 1 / 2 / 3 / ≥4 obs.': ' / '.join(str(int(x)) for x in [(n == 1).sum(), (n == 2).sum(), (n == 3).sum(), (n >= 4).sum()]),
                 'Exchangeable correlation (α)': f"{alpha:.2f}", 'Independence: OR per year': ci(et, True),
                 'Independence: OR per 10 Gy MHD': ci(em, True)})
    longr += [long_row(ph, 'independence working correlation', 'time', et), long_row(ph, 'independence working correlation', 'MHD', em)]
pd.DataFrame(rows).to_csv(os.path.join(OUT, 'TableS13.csv'), index=False)
pd.DataFrame(longr).to_csv(os.path.join(OUT, 'estimates_long.csv'), index=False)
print(pd.DataFrame(rows).to_string(index=False))
```
