## Supplementary material for "From Routine Care to Longitudinal Multimodality Cardiovascular Phenotyping After Thoracic Radiotherapy: A Methodological Framework": Analysis code and computational reproducibility package: README.md

# 10 Imaging/ECG phenotypes and clinical cardiovascular adverse events (descriptive).

Reproduces: Supplementary Table S14 and the related text in Sections 3.5 and 4.  
Phenotype present = >=1 positive follow-up observation; absent = evaluable without a positive observation.  
Clinical events are those reported previously for this cohort (ref. 20), any time after radiotherapy start.  
Outputs: output/TableS14.csv

Run from the package root: `python 10_clinical_events/run.py`
