## Supplementary material for "From Routine Care to Longitudinal Multimodality Cardiovascular Phenotyping After Thoracic Radiotherapy: A Methodological Framework": Analysis code and computational reproducibility package: run.py

```
"""10 Imaging/ECG phenotypes and clinical cardiovascular adverse events (descriptive).

Reproduces: Supplementary Table S14 and the related text in Sections 3.5 and 4.
Phenotype present = >=1 positive follow-up observation; absent = evaluable without a positive observation.
Clinical events are those reported previously for this cohort (ref. 20), any time after radiotherapy start.
Outputs: output/TableS14.csv
"""
import os, sys
sys.path.insert(0, os.path.dirname(os.path.dirname(os.path.abspath(__file__))))
import pandas as pd
from scipy.stats import fisher_exact
from common.study import *

OUT = outdir(__file__)
PAIRS = [('Pericardial effusion', 'pericardial_event', 'Pericardial event (pericarditis or pericardial effusion)'),
         ('Cardiomegaly', 'heart_failure_or_cardiomyopathy', 'Heart failure or cardiomyopathy'),
         ('Reduced LV systolic function', 'heart_failure_or_cardiomyopathy', 'Heart failure or cardiomyopathy'),
         ('Coronary calcification progression', 'ischemic_event', 'Ischemic event (myocardial infarction or new CAD diagnosis)'),
         ('Arrhythmia', 'arrhythmia_event', 'Arrhythmia'),
         ('Valvular dysfunction', 'valvular_event', 'Valvular dysfunction')]
f = lambda a, n: f"{a}/{n} ({100 * a / n:.0f}%)"
rows = []
for ph, ev, lab in PAIRS:
    s = phenotype(ph).groupby('ID').value.max(); pres, absn = s[s == 1].index, s[s == 0].index
    a, c = int(EVENTS.loc[pres, ev].sum()), int(EVENTS.loc[absn, ev].sum())
    p = fisher_exact([[a, len(pres) - a], [c, len(absn) - c]])[1]
    rows.append({'Phenotype': label(ph), 'Corresponding clinical event': lab, 'Event: phenotype present': f(a, len(pres)),
                 'Event: phenotype absent': f(c, len(absn)), 'P': pfmt(p),
                 'Any clinical event: phenotype present': f(int(EVENTS.loc[pres, 'any_cvae'].sum()), len(pres)),
                 'Any clinical event: phenotype absent': f(int(EVENTS.loc[absn, 'any_cvae'].sum()), len(absn)),
                 'P (any clinical event)': pfmt(fisher_exact([[int(EVENTS.loc[pres, 'any_cvae'].sum()), len(pres) - int(EVENTS.loc[pres, 'any_cvae'].sum())],
                                                              [int(EVENTS.loc[absn, 'any_cvae'].sum()), len(absn) - int(EVENTS.loc[absn, 'any_cvae'].sum())]])[1])})
pd.DataFrame(rows).to_csv(os.path.join(OUT, 'TableS14.csv'), index=False)
print(pd.DataFrame(rows).to_string(index=False))
```
