## Supplementary material for "From Routine Care to Longitudinal Multimodality Cardiovascular Phenotyping After Thoracic Radiotherapy: A Methodological Framework": Analysis code and computational reproducibility package: README.md

# 11 Robustness summary across multiplicity adjustment and sensitivity analyses.

Reproduces: Table 5 and the summary paragraph of Section 3.5.  
Requires the outputs of folders 01 and 03-09 (run them first, or use run_all.py).  
Outputs: output/Table5.csv, output/sensitivity_detail.csv

Run from the package root: `python 11_robustness_summary/run.py`
