## Supplementary material for "From Routine Care to Longitudinal Multimodality Cardiovascular Phenotyping After Thoracic Radiotherapy: A Methodological Framework": Analysis code and computational reproducibility package: run.py

```
"""11 Robustness summary across multiplicity adjustment and sensitivity analyses.

Reproduces: Table 5 and the summary paragraph of Section 3.5.
Requires the outputs of folders 01 and 03-09 (run them first, or use run_all.py).
Outputs: output/Table5.csv, output/sensitivity_detail.csv
"""
import os, sys
sys.path.insert(0, os.path.dirname(os.path.dirname(os.path.abspath(__file__))))
import pandas as pd
from common.study import *

ROOTD = os.path.dirname(os.path.dirname(os.path.abspath(__file__))); OUT = outdir(__file__)
rd = lambda f: pd.read_csv(os.path.join(ROOTD, f))
E = pd.concat([rd(f'{f}/output/estimates_long.csv') for f in
               ['01_primary_models', '04_alternative_time_assignment', '05_categorical_intervals', '06_ascertainment_IPW',
                '07_effusion_by_modality', '08_additional_covariates', '09_working_correlation']], ignore_index=True)
FDR = rd('03_multiplicity_FDR/output/fdr_long.csv').set_index(['phenotype', 'term'])
LOO = rd('01_primary_models/output/leave_one_out.csv').set_index(['phenotype', 'term'])
ASSOC = [(ph, 'time') for ph in ['Coronary calcification progression', 'Thoracic aortic calcification progression',
                                 'Valvular calcification progression', 'Pulmonary artery enlargement',
                                 'RV/LV ratio >1 (contrast CT)', 'Arrhythmia']] + \
        [(ph, 'MHD') for ph in ['Pericardial effusion', 'Cardiomegaly', 'Reduced LV systolic function']]
NOT_SENS = {'primary'} | {'heart V20', 'heart V30'}            # V20/V30 apply to dose terms only
rows, detail = [], []
for ph, term in ASSOC:
    e = E[(E.phenotype == ph) & (E.term == term)]
    prim = e[e.analysis == 'primary'].iloc[0]
    sens = e[e.analysis != 'primary']
    if term == 'time': sens = sens[~sens.analysis.isin(['heart V20', 'heart V30'])]
    else: sens = sens[sens.analysis != 'ordinal interval index']
    held = sens.p < 0.05
    for a, h, p in zip(sens.analysis, held, sens.p): detail.append(dict(phenotype=ph, term=term, analysis=a, p=p, significant=bool(h)))
    l = LOO.loc[(ph, term)]
    rows.append({'Association': f"{label(ph)} ({'OR per year' if term == 'time' else 'OR per 10 Gy MHD'})",
                 'OR (95% CI)': ci(dict(OR=prim.OR, lo=prim.lo, hi=prim.hi)), 'FDR q': pfmt(FDR.loc[(ph, term), 'q_all22']),
                 'Leave-one-out (P < 0.05)': f"{int(l['refits with P < 0.05'])}/{int(l.refits)}",
                 'Sensitivity analyses (P < 0.05)': f"{int(held.sum())}/{len(sens)}",
                 'Analyses with P ≥ 0.05': '; '.join(sens.analysis[~held]) or 'None'})
pd.DataFrame(rows).to_csv(os.path.join(OUT, 'Table5.csv'), index=False)
pd.DataFrame(detail).to_csv(os.path.join(OUT, 'sensitivity_detail.csv'), index=False)
print(pd.DataFrame(rows).to_string(index=False))
```
