## Supplementary material for "From Routine Care to Longitudinal Multimodality Cardiovascular Phenotyping After Thoracic Radiotherapy: A Methodological Framework": Analysis code and computational reproducibility package: README.md

# 12 Cross-check with independently written estimation code.

Refits the primary, alternative-time, categorical-interval, additional-covariate, effusion-component and  
observation-probability models with common/gee_independent.py (separately coded exchangeable GEE with a  
closed-form correlation inverse), and the independence / inverse-probability-weighted models with a separately  
coded weighted logistic regression with a cluster-robust sandwich. Reports the largest differences in  
coefficients and standard errors.  
Outputs: output/independent_check.csv

Run from the package root: `python 12_independent_check/run.py`
