## Supplementary material for "From Routine Care to Longitudinal Multimodality Cardiovascular Phenotyping After Thoracic Radiotherapy: A Methodological Framework": Analysis code and computational reproducibility package: run.py

```
"""12 Cross-check with independently written estimation code.

Refits the primary, alternative-time, categorical-interval, additional-covariate, effusion-component and
observation-probability models with common/gee_independent.py (separately coded exchangeable GEE with a
closed-form correlation inverse), and the independence / inverse-probability-weighted models with a separately
coded weighted logistic regression with a cluster-robust sandwich. Reports the largest differences in
coefficients and standard errors.
Outputs: output/independent_check.csv
"""
import os, sys
sys.path.insert(0, os.path.dirname(os.path.dirname(os.path.abspath(__file__))))
import numpy as np, pandas as pd
from common.study import *
from common.gee import gee_logit
from common.gee_independent import fit as gee_indep

OUT = outdir(__file__)


def wlogit(y, X, g, w=None):
    """Weighted logistic regression (Newton-Raphson) with cluster-robust sandwich covariance."""
    w = np.ones(len(y)) if w is None else w; b = np.zeros(X.shape[1])
    for _ in range(100):
        mu = 1 / (1 + np.exp(-X @ b)); H = (X * (w * mu * (1 - mu))[:, None]).T @ X
        st = np.linalg.solve(H, X.T @ (w * (y - mu))); b += st
        if abs(st).max() < 1e-12: break
    mu = 1 / (1 + np.exp(-X @ b)); H = (X * (w * mu * (1 - mu))[:, None]).T @ X; S = X * (w * (y - mu))[:, None]
    M = sum(np.outer(S[g == i].sum(0), S[g == i].sum(0)) for i in np.unique(g)); Hi = np.linalg.inv(H)
    return b, Hi @ M @ Hi


rows = []
def compare(name, y, X, g, w=None, corr='exchangeable'):
    b1, V1, _ = gee_logit(y, X, g, w=w, corr=corr)
    b2, V2 = (gee_indep(y, X, g)[:2]) if corr == 'exchangeable' else wlogit(y, X, g, w)
    rows.append(dict(model=name, max_abs_beta_diff=float(np.max(abs(b1 - b2))),
                     max_abs_se_diff=float(np.max(abs(np.sqrt(np.diag(V1)) - np.sqrt(np.diag(V2)))))))


for ph in MODELED:
    d = phenotype(ph); y, g, k = d.value.values, d.ID.values, d.k.values.astype(int); bc = base_columns(d)
    compare(f'{ph} | primary', y, np.column_stack(bc), g)
    compare(f'{ph} | independence', y, np.column_stack(bc), g, corr='independence')
    for t5 in (7.0, 8.0):
        t = MID[k].copy(); t[k == 4] = t5; compare(f'{ph} | >5 y at {t5}', y, np.column_stack(base_columns(d, t)), g)
    dummies = [(k == 2), (k >= 3)] if ph == 'Valvular dysfunction' else [(k == 2), (k == 3), (k == 4)]
    compare(f'{ph} | categorical', y, np.column_stack([bc[0]] + [x.astype(float) for x in dummies] + bc[2:]), g)
    for c in ['CAD', 'HTN', 'DM', 'COPD', 'immunotherapy']:
        compare(f'{ph} | + {c}', y, np.column_stack(bc + [COV.loc[d.ID, c].values.astype(float)]), g)

# observation-probability models and IPW
W = wide(); G = W.index.to_frame(index=False); k = G.k.values.astype(int); ids = G.ID.values
cvd = ((COV.CAD == 1) | (COV.CHF == 1)).astype(float); ecog2 = (COV.ecog.fillna(0) >= 2).astype(float)
pred = {}
for m in ['CT', 'Echocardiography', 'ECG']:
    ev = W[MODALITY[m]].notna().any(axis=1).astype(float).values
    X = [np.ones(len(G)), MID[k], P.loc[ids, 'age'].values / 10, P.loc[ids, 'female'].values, P.loc[ids, 'MHD'].values / 10, log_followup(ids, k)]
    if m != 'CT': X += [cvd.loc[ids].values, COV.loc[ids, 'HTN'].values.astype(float), COV.loc[ids, 'DM'].values.astype(float), ecog2.loc[ids].values]
    X = np.column_stack(X); compare(f'observation model | {m}', ev, X, ids)
    b, _, _ = gee_logit(ev, X, ids); pred[m] = pd.Series(1 / (1 + np.exp(-X @ b)), index=W.index)
for ph, m in [('Reduced LV systolic function', 'Echocardiography'), ('Valvular dysfunction', 'Echocardiography'),
              ('Conduction abnormality', 'ECG'), ('Arrhythmia', 'ECG')]:
    d = phenotype(ph); w = 1 / pred[m].reindex(pd.MultiIndex.from_frame(d[['ID', 'k']])).values; w = w / w.mean()
    compare(f'{ph} | IPW', d.value.values, np.column_stack(base_columns(d)), d.ID.values, w=w, corr='independence')

R = pd.DataFrame(rows); R.to_csv(os.path.join(OUT, 'independent_check.csv'), index=False)
print(f"{len(R)} models; largest coefficient difference {R.max_abs_beta_diff.max():.1e}; largest SE difference {R.max_abs_se_diff.max():.1e}")
# acceptance gate: the prespecified number of refits, all finite and within tolerance
N_EXPECTED, TOL_BETA, TOL_SE = 117, 1e-6, 1e-6
ok = np.isfinite(R.max_abs_beta_diff) & np.isfinite(R.max_abs_se_diff) & (R.max_abs_beta_diff <= TOL_BETA) & (R.max_abs_se_diff <= TOL_SE)
if len(R) != N_EXPECTED or not ok.all():
    print(f"FAIL: {int(ok.sum())} of {len(R)} refits within tolerance (expected {N_EXPECTED}; tolerance {TOL_BETA:g} for coefficients and SEs)")
    for r in R[~ok].itertuples(): print('  ', r[1])
    sys.exit(1)
print(f"PASS: {N_EXPECTED} of {N_EXPECTED} refits finite and within tolerance ({TOL_BETA:g})")
```
