## Supplementary material for "From Routine Care to Longitudinal Multimodality Cardiovascular Phenotyping After Thoracic Radiotherapy: A Methodological Framework": Analysis code and computational reproducibility package: README.md

# 13_methods_paper

Reproduces the empirical results of the methods paper from the restricted study data:

- pericardial effusion: the same consolidation rule as in the source study (positive if CT or echocardiography shows new or worsened effusion), applied to the modality-specific classifications after additional data quality checks identified discrepancies in the original classifications (82 positive of 262 evaluable patient-intervals); folders 01–12 keep the source study's published classification so that its values are reproduced exactly;

- examination-to-data flow (Table 3) and evaluability by interval and modality (Figure 2);
- sensitivity to methodological decisions (Table 4, Figure 3): baseline requirement, CT baseline window, denominator, modality consolidation, ECG classification;
- model refitting (Figure 4, Supplementary S10): the source study's adjusted GEE models refitted under four reasonable alternatives and three safeguard-removal scenarios, with Benjamini–Hochberg q values within each scenario and for the fixed family of the 22 original coefficients;
- coefficients whose analysis data differ from the primary analysis under each alternative scenario (the remaining coefficients have unchanged analysis data and effect estimates by design), with the absolute change in log OR, direction reversals and the ratio of confidence-interval widths for those coefficients;
- interobserver agreement (Table 5, Figure S1): exact agreement with Clopper–Pearson 95% CIs, Cohen κ, PABAK, Gwet AC1 with bootstrap CIs (5,000 resamples, seed 2026), and positive and negative specific agreement.

`output/key_values.csv` is compared with `../published/methods_paper_values.csv` by `run_all.py`.
