## Supplementary material for "From Routine Care to Longitudinal Multimodality Cardiovascular Phenotyping After Thoracic Radiotherapy: A Methodological Framework": Analysis code and computational reproducibility package: run.py

```
"""Methods paper: examination availability and evaluability, evaluability over time, sensitivity to methodological decisions,
model refitting (Supplementary S10), fixed-family FDR and interobserver agreement."""
import os, sys
import numpy as np
import pandas as pd
sys.path.insert(0, os.path.dirname(os.path.dirname(os.path.abspath(__file__))))
from common.study import L, P, MOD, fit, est, TIME, MHD, label, START, DATA

OUT = os.path.join(os.path.dirname(os.path.abspath(__file__)), 'output')
os.makedirs(OUT, exist_ok=True)
rd = lambda f: pd.read_csv(os.path.join(DATA, f))
EX = rd('exam_counts.csv')
FU = ['fu_0_6mo', 'fu_6_12mo', 'fu_1_2y', 'fu_2_5y', 'fu_gt5y']
V = {}   # key values checked against the manuscript


# ---------------------------------------------------------------- risk set and modality groups
RISK = pd.DataFrame([(i, k) for i, f in zip(P.index, P.fu_days_rt) for k in range(5) if f >= START[k]], columns=['ID', 'k'])
CT_ONLY = ['Pericardial thickening', 'Cardiomegaly', 'Coronary calcification progression', 'Thoracic aortic calcification progression',
           'Valvular calcification progression', 'Pulmonary artery enlargement']
CT = CT_ONLY + ['RV/LV ratio >1 (contrast CT)']
ECHO = ['Diastolic dysfunction', 'Valvular dysfunction', 'Pulmonary hypertension', 'RWMA', 'Global hypokinesis', 'LV dilation']
ECG = ['Conduction abnormality', 'Arrhythmia']
GROUPS = {'CT': CT, 'Echocardiography': ECHO, 'MPI': ['Perfusion abnormality'], 'ECG': ECG}
EXMOD = {'CT': 'CT', 'Echocardiography': 'Echo', 'MPI': 'MPI', 'ECG': 'ECG'}
# Pericardial effusion: the same consolidation rule as in the source study (Step 6; Supplementary S4), applied to the
# modality-specific classifications after additional data quality checks identified discrepancies in the original ones.
# Positive if CT or echocardiography shows new or worsened effusion; negative if at least one modality is evaluable and
# neither is positive; not evaluable if neither modality is evaluable. Applied to the patient-intervals evaluable for
# effusion in the source study, whose modality-specific counts it reports (CT 77/261, echocardiography 11/59).
L = L.copy()
def consolidate(ct, echo):
    if ct == 1 or echo == 1: return 1.0
    if pd.notna(ct) or pd.notna(echo): return 0.0
    return np.nan
_m = (L.phenotype == 'Pericardial effusion') & L.value.notna()
_c = L.loc[_m, ['ID', 'k']].merge(MOD.reset_index(), on=['ID', 'k'], how='left')
L.loc[_m, 'value'] = [consolidate(a, b) for a, b in zip(_c.effusion_ct, _c.effusion_echo)]
ev = L[L.value.notna()]

# ---------------------------------------------------------------- 1. examination-to-data flow (Table 3)
V['exams_total'] = 0; flow = []
for g, phs in GROUPS.items():
    e = EX[EX.modality == EXMOD[g]]
    n_ex = int(e.baseline_6mo_rule.sum() + e[FU].sum().sum()); V['exams_total'] += n_ex
    pi = ev[ev.phenotype.isin(phs)][['ID', 'k']].drop_duplicates().merge(RISK, on=['ID', 'k'])
    o = ev[ev.phenotype.isin(phs)]
    flow.append(dict(modality=g, examinations=n_ex, evaluable_patient_intervals=len(pi), pct_of_at_risk=round(100 * len(pi) / len(RISK), 1),
                     evaluable_observations=len(o), with_change=int(o.value.sum())))
    V[f'exams_{g}'] = n_ex; V[f'evaluable_pi_{g}'] = len(pi); V[f'evaluable_obs_{g}'] = len(o); V[f'positive_obs_{g}'] = int(o.value.sum())
pd.DataFrame(flow).to_csv(os.path.join(OUT, 'Table3_flow.csv'), index=False)
V['ct_baseline_exams'] = int(EX[EX.modality == 'CT'].baseline_6mo_rule.sum()); V['ct_followup_exams'] = int(EX[EX.modality == 'CT'][FU].sum().sum())
V['at_risk_patient_intervals'] = len(RISK); V['possible_patient_intervals'] = len(P) * 5
V['cells_possible'] = len(P) * 5 * L.phenotype.nunique(); V['cells_at_risk'] = len(RISK) * L.phenotype.nunique()
V['evaluable_obs'] = len(ev); V['positive_obs'] = int(ev.value.sum())

# ---------------------------------------------------------------- 2. evaluability over time (Figure 2)
rk = RISK.groupby('k').size()
rows = []
for g, phs in GROUPS.items():
    pi = ev[ev.phenotype.isin(phs)][['ID', 'k']].drop_duplicates().merge(RISK, on=['ID', 'k']).groupby('k').size().reindex(range(5), fill_value=0)
    for k in range(5):
        rows.append(dict(modality=g, interval=k, evaluable=int(pi[k]), at_risk=int(rk[k]), pct=round(100 * pi[k] / rk[k], 1)))
pd.DataFrame(rows).to_csv(os.path.join(OUT, 'Figure2_evaluability_by_interval.csv'), index=False)

# ---------------------------------------------------------------- 3. sensitivity to methodological decisions (Table 4, Figure 3)
def nN(d): return f"{int(d.value.sum())}/{len(d)}"
T4 = []
BR = rd('baseline_rule_removed.csv')
nob = pd.concat([ev[['ID', 'k', 'phenotype', 'value']], BR])
for ph in ['Diastolic dysfunction', 'RWMA', 'LV dilation', 'Global hypokinesis', 'RV/LV ratio >1 (contrast CT)']:
    T4.append(('Baseline requirement', label(ph), nN(ev[ev.phenotype == ph]), nN(nob[nob.phenotype == ph])))
V['baseline_rule_removed'] = len(BR); V['baseline_rule_removed_positive'] = int(BR.value.sum())
gap = rd('ct_baseline_gap.csv').set_index('ID').iloc[:, 0]
fu_ct = ev[ev.phenotype.isin(CT)].ID.unique()
g = gap.loc[fu_ct]
V['ct_baseline_le3mo'] = int((g <= 91).sum()); V['ct_baseline_3to6mo'] = int(((g > 91) & (g <= 182)).sum())
V['ct_baseline_6to12mo'] = int(((g > 182) & (g <= 365)).sum()); V['ct_baseline_gt12mo'] = int((g > 365).sum())
cto = ev[ev.phenotype.isin(CT_ONLY)].copy(); cto['gap'] = cto.ID.map(gap)
for lab_, f in (('3 months', lambda x: x <= 91), ('6 months, no fallback', lambda x: x <= 182), ('12 months', lambda x: x <= 365)):
    w = cto[f(cto.gap)]
    T4.append(('Baseline window (CT): ' + lab_, 'All CT-only phenotypes', nN(cto), nN(w)))
    if lab_ == '3 months':
        V['window3_patients_excluded'] = int(cto.ID.nunique() - w.ID.nunique()); V['window3_obs_excluded'] = len(cto) - len(w)
        for ph in ['Coronary calcification progression', 'Thoracic aortic calcification progression', 'Valvular calcification progression', 'Pulmonary artery enlargement']:
            T4.append(('Baseline window (CT): 3 months', label(ph), nN(cto[cto.phenotype == ph]), nN(w[w.phenotype == ph])))
for ph in ['Coronary calcification progression', 'Pulmonary artery enlargement', 'RV/LV ratio >1 (contrast CT)', 'Arrhythmia', 'Reduced LV systolic function']:
    d = ev[ev.phenotype == ph]
    T4.append(('Denominator: all at-risk', label(ph), nN(d), f"{int(d.value.sum())}/{len(RISK)}"))
d5 = ev[(ev.phenotype == 'Coronary calcification progression') & (ev.k == 4)]
T4.append(('Denominator: all at-risk', 'Coronary calcification, >5 y only', nN(d5), f"{int(d5.value.sum())}/{int(rk[4])}"))
lv = ev[ev.phenotype == 'Reduced LV systolic function']
lv_scen = [round(100 * (lv.value.sum() + q * (len(RISK) - len(lv))) / len(RISK), 1) for q in (0, 0.1, 0.5, 1.0)]
V['lvef_scenarios'] = '; '.join(f'{x:.1f}' for x in lv_scen)
eff = ev[ev.phenotype == 'Pericardial effusion'].merge(MOD.reset_index(), on=['ID', 'k'], how='left')
V['effusion_ct_only'] = f"{int(eff.effusion_ct.sum())}/{int(eff.effusion_ct.notna().sum())}"
V['effusion_echo_only'] = f"{int(eff.effusion_echo.sum())}/{int(eff.effusion_echo.notna().sum())}"
both = eff[eff.effusion_ct.notna() & eff.effusion_echo.notna()]
V['effusion_both_available'] = len(both); V['effusion_both_agree'] = int((both.effusion_ct == both.effusion_echo).sum())
V['effusion_consolidated'] = nN(eff)
T4.append(('Modality consolidation', 'Pericardial effusion', nN(eff), f"CT {V['effusion_ct_only']}; echo {V['effusion_echo_only']}"))
lve = lv.merge(MOD.reset_index(), on=['ID', 'k'], how='left'); lve = lve[lve.lvef_echo_assessed == 1]
T4.append(('Modality consolidation', 'Decline in resting LVEF (echo only)', nN(lv), nN(lve)))
EA = rd('ecg_as_entered.csv')
for ph, col in (('Conduction abnormality', 'conduction_as_entered'), ('Arrhythmia', 'arrhythmia_as_entered')):
    T4.append(('ECG classification: report labels', ph, nN(ev[ev.phenotype == ph]), f"{int(EA[col].sum())}/{len(EA)}"))
pd.DataFrame(T4, columns=['decision', 'phenotype', 'rule_used', 'alternative']).to_csv(os.path.join(OUT, 'Table4_decision_sensitivity.csv'), index=False)

# ---------------------------------------------------------------- 4. model refitting (Figure 4, Supplementary S10)
def s_primary(): return L.copy()
def s_no_baseline():
    d = L.merge(BR.rename(columns={'value': 'v2'}), on=['ID', 'k', 'phenotype'], how='left')
    d['value'] = d.value.fillna(d.v2); return d.drop(columns='v2')
def s_window3():
    # the window applies to phenotypes judged against the closest CT of any acquisition; the RV/LV ratio is judged
    # against the closest contrast-enhanced CT, whose timing is not part of this window, so it is left unchanged
    d = L.copy(); out = gap[gap > 91].index
    d.loc[d.ID.isin(out) & d.phenotype.isin(CT_ONLY), 'value'] = np.nan
    m = (d.phenotype == 'Pericardial effusion') & d.ID.isin(out) & d.value.notna()
    d.loc[m, 'value'] = [MOD.loc[(i, k), 'effusion_echo'] if (i, k) in MOD.index else np.nan for i, k in zip(d[m].ID, d[m].k)]
    return d
def s_ecg():
    d = L.copy(); e = EA.set_index(['ID', 'k'])
    for ph, col in (('Conduction abnormality', 'conduction_as_entered'), ('Arrhythmia', 'arrhythmia_as_entered')):
        m = (d.phenotype == ph) & d.value.notna()
        d.loc[m, 'value'] = [float(e.loc[(i, k), col]) for i, k in zip(d[m].ID, d[m].k)]
    return d
def s_effusion(comp):
    d = L.copy(); m = (d.phenotype == 'Pericardial effusion') & d.value.notna()   # restricted to the primary analysis set
    d.loc[m, 'value'] = [MOD.loc[(i, k), comp] if (i, k) in MOD.index else np.nan for i, k in zip(d[m].ID, d[m].k)]
    return d
def s_lvef_echo():
    d = L.copy(); m = d.phenotype == 'Reduced LV systolic function'
    ok = [(MOD.loc[(i, k), 'lvef_echo_assessed'] == 1) if (i, k) in MOD.index else False for i, k in zip(d[m].ID, d[m].k)]
    d.loc[d[m][~np.array(ok)].index, 'value'] = np.nan; return d
def s_missing_zero():
    d = L.merge(RISK, on=['ID', 'k']); d['value'] = d.value.fillna(0.0); return d

SPECS = [('Primary analysis', 'Primary analysis', s_primary),
         ('CT baseline window 3 months', 'Reasonable alternative', s_window3),
         ('Effusion: CT only', 'Reasonable alternative', lambda: s_effusion('effusion_ct')),
         ('Effusion: echo only', 'Reasonable alternative', lambda: s_effusion('effusion_echo')),
         ('LVEF: echo only', 'Reasonable alternative', s_lvef_echo),
         ('No baseline requirement', 'Safeguard removal', s_no_baseline),
         ('ECG report labels', 'Safeguard removal', s_ecg),
         ('Missing coded as no change', 'Safeguard removal', s_missing_zero)]

def bh(p):
    p = np.asarray(p, float); n = len(p); o = np.argsort(p); q = np.empty(n)
    q[o] = np.minimum.accumulate((p[o] * n / np.arange(1, n + 1))[::-1])[::-1]
    return np.minimum(q, 1)

rows = []; DS = {}
for name, grp, f in SPECS:
    d = f().dropna(subset=['value']).sort_values(['ID', 'k']).reset_index(drop=True); DS[name] = d
    for ph in sorted(L.phenotype.unique()):
        x = d[d.phenotype == ph].reset_index(drop=True)
        r = dict(group=grp, specification=name, phenotype=label(ph), patients=x.ID.nunique(), observations=len(x), positive=int(x.value.sum()))
        if r['positive'] >= 10:
            b, Vc, _ = fit(x)
            for t, j in (('time', TIME), ('MHD', MHD)):
                e = est(b, Vc, j); r.update({f'{t}_OR': e['OR'], f'{t}_lo': e['lo'], f'{t}_hi': e['hi'], f'{t}_p': e['p']})
        rows.append(r)
R = pd.DataFrame(rows)
ORIG = R[(R.specification == SPECS[0][0]) & R.time_p.notna()].phenotype.tolist()
for name, _, _ in SPECS:
    m = (R.specification == name) & R.time_p.notna()
    q = bh(np.r_[R.loc[m, 'time_p'], R.loc[m, 'MHD_p']]); n = int(m.sum())
    R.loc[m, 'time_q'] = q[:n]; R.loc[m, 'MHD_q'] = q[n:]
    mf = (R.specification == name) & R.phenotype.isin(ORIG)
    q = bh(np.r_[R.loc[mf, 'time_p'], R.loc[mf, 'MHD_p']]); n = int(mf.sum())
    R.loc[mf, 'time_q_fixed'] = q[:n]; R.loc[mf, 'MHD_q_fixed'] = q[n:]
def cls(p, q): return 'not modeled' if pd.isna(p) else ('FDR' if q < 0.05 else ('nominal' if p < 0.05 else 'ns'))
for t in ('time', 'MHD'):
    R[f'{t}_class'] = [cls(p, q) for p, q in zip(R[f'{t}_p'], R[f'{t}_q'])]
    R[f'{t}_class_fixed'] = [cls(p, q) for p, q in zip(R[f'{t}_p'], R[f'{t}_q_fixed'])]
R.to_csv(os.path.join(OUT, 'S10_downstream_estimates.csv'), index=False)
prim = R[R.specification == SPECS[0][0]].set_index('phenotype')
for grp in ('Reasonable alternative', 'Safeguard removal'):
    tot = ch = chf = 0
    for name in R[R.group == grp].specification.unique():
        x = R[R.specification == name].set_index('phenotype')
        for ph in ORIG:
            for t in ('time', 'MHD'):
                tot += 1; ch += x.loc[ph, f'{t}_class'] != prim.loc[ph, f'{t}_class']; chf += x.loc[ph, f'{t}_class_fixed'] != prim.loc[ph, f'{t}_class_fixed']
    key = 'reasonable' if grp.startswith('Reason') else 'bias'
    V[f'{key}_comparisons'] = tot; V[f'{key}_changes'] = int(ch); V[f'{key}_changes_fixed_family'] = int(chf)
    # coefficients whose analysis data differ from the primary analysis (the others have unchanged analysis data and estimates by design)
    aff = 0
    for name in R[R.group == grp].specification.unique():
        for ph in ORIG:
            a = DS[SPECS[0][0]]; b = DS[name]
            xa = a[a.phenotype.map(label) == ph][['ID', 'k', 'value']].reset_index(drop=True)
            xb = b[b.phenotype.map(label) == ph][['ID', 'k', 'value']].reset_index(drop=True)
            aff += 2 * int(not xa.equals(xb))
    V[f'{key}_coefficients_with_changed_data'] = aff
# magnitude of change in the estimates whose analysis data changed (log OR change, direction, CI width)
mag = []
for name in R[R.specification != SPECS[0][0]].specification.unique():
    x = R[R.specification == name].set_index('phenotype')
    for ph in ORIG:
        a = DS[SPECS[0][0]]; b = DS[name]
        if a[a.phenotype.map(label) == ph][['ID', 'k', 'value']].reset_index(drop=True).equals(b[b.phenotype.map(label) == ph][['ID', 'k', 'value']].reset_index(drop=True)):
            continue
        for t in ('time', 'MHD'):
            r0, r1 = prim.loc[ph], x.loc[ph]
            mag.append(dict(d=abs(np.log(r1[f'{t}_OR']) - np.log(r0[f'{t}_OR'])),
                            rev=np.sign(np.log(r1[f'{t}_OR'])) != np.sign(np.log(r0[f'{t}_OR'])),
                            w=np.log(r1[f'{t}_hi'] / r1[f'{t}_lo']) / np.log(r0[f'{t}_hi'] / r0[f'{t}_lo'])))
M = pd.DataFrame(mag)
V['changed_coefficients'] = len(M)
V['abs_change_logOR_median_IQR'] = f"{M.d.median():.2f} ({M.d.quantile(.25):.2f}–{M.d.quantile(.75):.2f})"
V['changed_by_factor_over_1_5'] = int((M.d > np.log(1.5)).sum())
V['direction_reversals'] = int(M.rev.sum())
V['ci_width_ratio_median_range'] = f"{M.w.median():.2f} ({M.w.min():.2f}–{M.w.max():.2f})"
V['ci_width_within_10pct'] = int(((M.w >= 0.9) & (M.w <= 1.1)).sum())
nm = R[(R.specification != SPECS[0][0]) & R.time_p.notna() & ~R.phenotype.isin(ORIG)]
V['newly_modeled'] = '; '.join(sorted(set(nm.phenotype)))

# ---------------------------------------------------------------- 5. interobserver agreement (Table 5, Figure S1)
A = rd('agreement_ratings.csv'); PH = [c for c in A.columns if c not in ('case', 'reader')]
R1 = A[A.reader == 'R1'].set_index('case').sort_index(); R2 = A[A.reader == 'R2'].set_index('case').sort_index()
def stats(a, b):
    a = np.asarray(a, float); b = np.asarray(b, float)
    po = (a == b).mean(); pa, pb = a.mean(), b.mean(); pe = pa * pb + (1 - pa) * (1 - pb)
    k = (po - pe) / (1 - pe) if pe < 1 else np.nan
    pi = (pa + pb) / 2; peg = 2 * pi * (1 - pi); ac1 = (po - peg) / (1 - peg) if peg < 1 else np.nan
    n11 = ((a == 1) & (b == 1)).sum(); n00 = ((a == 0) & (b == 0)).sum(); dsc = (a != b).sum()
    return dict(pos_R1=int(a.sum()), pos_R2=int(b.sum()), exact=100 * po, kappa=k, PABAK=2 * po - 1, AC1=ac1,
                Ppos=2 * n11 / (2 * n11 + dsc) if (2 * n11 + dsc) else np.nan, Pneg=2 * n00 / (2 * n00 + dsc) if (2 * n00 + dsc) else np.nan)
rng = np.random.default_rng(2026); ids = np.arange(len(R1)); ag = []
for p in PH:
    s = stats(R1[p], R2[p]); bs = []
    for _ in range(5000):
        i = rng.choice(ids, len(ids), replace=True); t = stats(R1[p].values[i], R2[p].values[i]); bs.append((t['AC1'], t['PABAK']))
    bs = np.array(bs, float); s['AC1_lo'], s['AC1_hi'] = np.nanpercentile(bs[:, 0], [2.5, 97.5])
    from scipy.stats import beta
    n = len(ids); x = int(round(s['exact'] / 100 * n))   # Clopper-Pearson interval for exact agreement
    s['exact_lo'] = 100 * (beta.ppf(0.025, x, n - x + 1) if x > 0 else 0.0); s['exact_hi'] = 100 * (beta.ppf(0.975, x + 1, n - x) if x < n else 1.0)
    ag.append({'phenotype': p, **s})
pd.DataFrame(ag).to_csv(os.path.join(OUT, 'Table5_agreement.csv'), index=False)
V['agreement_cases'] = len(R1)
pd.Series(V).to_csv(os.path.join(OUT, 'key_values.csv'), header=['value'])
print(f"13_methods_paper: {len(V)} key values; reasonable alternatives {V['reasonable_changes']}/{V['reasonable_comparisons']} changes, "
      f"safeguard removal {V['bias_changes']}/{V['bias_comparisons']} (fixed family {V['reasonable_changes_fixed_family']}/{V['bias_changes_fixed_family']})")
```
