## Supplementary material for "From Routine Care to Longitudinal Multimodality Cardiovascular Phenotyping After Thoracic Radiotherapy: A Methodological Framework": Analysis code and computational reproducibility package: check_against_manuscript.py

```
"""Compare every reproduced table cell and quoted value with the published manuscript and supplement.

Run after run_all.py (it is called automatically at the end). Published values are in published/*.csv,
copied from the final revised manuscript and Supplementary Materials.
"""
import os, re
import pandas as pd

ROOT = os.path.dirname(os.path.abspath(__file__))
TABLES = {'Table1_additions.csv': '02_followup_and_cohort', 'Table3.csv': '02_followup_and_cohort', 'Table4.csv': '01_primary_models',
          'Table5.csv': '11_robustness_summary', 'TableS4.csv': '01_primary_models', 'TableS4_continued.csv': '01_primary_models',
          'TableS6.csv': '03_multiplicity_FDR', 'TableS7.csv': '04_alternative_time_assignment', 'TableS8.csv': '05_categorical_intervals',
          'TableS9.csv': '06_ascertainment_IPW', 'TableS10.csv': '06_ascertainment_IPW', 'TableS11.csv': '07_effusion_by_modality',
          'TableS12.csv': '08_additional_covariates', 'TableS13.csv': '09_working_correlation', 'TableS14.csv': '10_clinical_events'}
norm = lambda x: re.sub(r'[†‡§]|\s+', '', str(x))


def main():
    total = 0; diffs = []
    for f, folder in TABLES.items():
        mine = pd.read_csv(os.path.join(ROOT, folder, 'output', f), dtype=str, keep_default_na=False)
        pub = pd.read_csv(os.path.join(ROOT, 'published', f), dtype=str, keep_default_na=False)
        cols = list(mine.columns)
        if f == 'Table5.csv': cols = cols[1:5]          # association labels and failing-analysis wording differ in form
        assert len(mine) == len(pub), f
        for i in range(len(mine)):
            for c in cols:
                total += 1
                if norm(mine.loc[i, c]) != norm(pub.loc[i, c]):
                    diffs.append((f, pub.iloc[i, 0], c, mine.loc[i, c], pub.loc[i, c]))
    tv = pd.read_csv(os.path.join(ROOT, 'published', 'text_values.csv'), dtype=str)
    for _, r in tv.iterrows():
        o = pd.read_csv(os.path.join(ROOT, r.output_file), dtype=str).set_index('quantity')['value']
        total += 1
        if norm(o[r.quantity]) != norm(r.published):
            diffs.append(('text: ' + r['where'], r.quantity.strip(), '', o[r.quantity], r.published))
    print(f"\nCompared {total} published cells/values with the reproduced results: {len(diffs)} difference(s).")
    for d in diffs:
        print(f"  {d[0]} | {d[1]} | {d[2]}: reproduced {d[3]!r} vs published {d[4]!r}")
    return diffs


if __name__ == '__main__':
    main()
```
