## Supplementary material for "From Routine Care to Longitudinal Multimodality Cardiovascular Phenotyping After Thoracic Radiotherapy: A Methodological Framework": Analysis code and computational reproducibility package: gee_independent.py

```
# Independently coded GEE (logit, exchangeable), used only to cross-check common/gee.py.
# Uses the closed-form inverse of the exchangeable matrix (Sherman-Morrison) instead of pinv,
# and Fisher scoring with a damped step. Alpha estimator selectable.
import numpy as np
def exch_inv(m, a):
    # R = (1-a) I + a J  ->  R^-1 = (I - a/(1-a+m a) J)/(1-a)
    return (np.eye(m) - (a/(1-a+m*a))*np.ones((m,m)))/(1-a)
def fit(y, X, g, alpha_mode='pairs', clip=(-0.3,0.95), maxit=200, tol=1e-10):
    y=np.asarray(y,float); X=np.asarray(X,float); g=np.asarray(g)
    order=np.argsort(g,kind='stable'); y,X,g=y[order],X[order],g[order]
    cuts=np.flatnonzero(np.r_[True,g[1:]!=g[:-1],True]); blocks=[(cuts[i],cuts[i+1]) for i in range(len(cuts)-1)]
    n,p=X.shape; mmax=max(hi-lo for lo,hi in blocks)
    # start from logistic-independence via IRLS
    b=np.zeros(p)
    for _ in range(50):
        mu=1/(1+np.exp(-X@b)); w=mu*(1-mu); z=X@b+(y-mu)/w
        b_new=np.linalg.solve(X.T@(w[:,None]*X),X.T@(w*z))
        if np.max(abs(b_new-b))<1e-12: b=b_new; break
        b=b_new
    a=0.0
    for it in range(maxit):
        mu=1/(1+np.exp(-X@b)); v=mu*(1-mu); e=(y-mu)/np.sqrt(v)
        if alpha_mode!='indep':
            phi=np.sum(e**2)/(n-p)
            s=0.0; npair=0
            for lo,hi in blocks:
                ee=e[lo:hi]; m=hi-lo
                s+=sum(ee[j]*ee[k] for j in range(m) for k in range(j+1,m)); npair+=m*(m-1)//2
            denom = npair if alpha_mode=='pairs' else (npair-p)
            a=s/denom/phi if denom>0 else 0.0
            if clip:
                lb=clip[0] if mmax<2 else max(clip[0],-1/(mmax-1)+0.001)   # keeps the working correlation positive definite
                a=min(max(a,lb),clip[1])
        H=np.zeros((p,p)); U=np.zeros(p)
        for lo,hi in blocks:
            m=hi-lo; sv=np.sqrt(v[lo:hi]); Ri=exch_inv(m,a)
            D=X[lo:hi]*v[lo:hi,None]                       # dmu/dbeta
            W=(Ri/sv[:,None])/sv[None,:]                   # V^-1 = A^-1/2 R^-1 A^-1/2
            H+=D.T@W@D; U+=D.T@W@(y[lo:hi]-mu[lo:hi])
        step=np.linalg.solve(H,U); b=b+step
        if np.max(abs(step))<tol: break
    mu=1/(1+np.exp(-X@b)); v=mu*(1-mu)
    H=np.zeros((p,p)); M=np.zeros((p,p))
    for lo,hi in blocks:
        m=hi-lo; sv=np.sqrt(v[lo:hi]); W=(exch_inv(m,a)/sv[:,None])/sv[None,:]
        D=X[lo:hi]*v[lo:hi,None]; H+=D.T@W@D; u=D.T@W@(y[lo:hi]-mu[lo:hi]); M+=np.outer(u,u)
    Hi=np.linalg.inv(H); V=Hi@M@Hi
    return b, V, a
```
