## Supplementary material for "From Routine Care to Longitudinal Multimodality Cardiovascular Phenotyping After Thoracic Radiotherapy: A Methodological Framework": Analysis code and computational reproducibility package: study.py

```
"""Shared data loading, model design and formatting for all analysis folders."""
import os
import numpy as np
import pandas as pd
from scipy.stats import norm
from .gee import gee_logit
from .validate_inputs import check as _check_inputs

ROOT = os.path.dirname(os.path.dirname(os.path.abspath(__file__)))
DATA = os.path.join(ROOT, 'data')

# ---- design constants (Methods 2.5) ----
MID = np.array([0.25, 0.75, 1.5, 3.5, 6.0])          # interval midpoints, years since radiotherapy start
START = np.array([0, 183, 366, 731, 1827])            # interval start, days from radiotherapy start
END = np.array([183, 366, 731, 1827, 10 ** 9])        # exclusive end; >5-year interval is open-ended
INTERVALS = ['0–6 months', '6–12 months', '1–2 years', '2–5 years', '>5 years']

# phenotypes with >=10 positive observations (adjusted models), in the order of Table 4
MODELED = ['Pericardial effusion', 'Cardiomegaly', 'Coronary calcification progression',
           'Thoracic aortic calcification progression', 'Valvular calcification progression',
           'Pulmonary artery enlargement', 'RV/LV ratio >1 (contrast CT)', 'Reduced LV systolic function',
           'Valvular dysfunction', 'Conduction abnormality', 'Arrhythmia']
LABEL = {'RV/LV ratio >1 (contrast CT)': 'Increased RV/LV diameter ratio',
         'Reduced LV systolic function': 'Decline in resting LVEF', 'RWMA': 'Regional wall motion abnormality'}
label = lambda ph: LABEL.get(ph, ph)

# phenotypes that define an evaluable examination of each modality (Table 3, Table S9)
MODALITY = {
    'CT': ['Pericardial thickening', 'Cardiomegaly', 'Coronary calcification progression',
           'Thoracic aortic calcification progression', 'Valvular calcification progression',
           'Pulmonary artery enlargement', 'RV/LV ratio >1 (contrast CT)'],
    # resting LVEF counts as echocardiography only when it came from an echocardiogram (not resting MPI)
    'Echocardiography': ['LVEF (echocardiography)', 'Valvular dysfunction', 'Diastolic dysfunction', 'LV dilation',
                         'RWMA', 'Global hypokinesis', 'Pulmonary hypertension'],
    'MPI': ['Perfusion abnormality'],
    'ECG': ['Arrhythmia'],
}

# ---- data (validated first; any problem stops the run) ----
_check_inputs()
L = pd.read_csv(os.path.join(DATA, 'phenotypes_long.csv'))
P = pd.read_csv(os.path.join(DATA, 'patients.csv')).set_index('ID')
COV = pd.read_csv(os.path.join(DATA, 'covariates.csv'), keep_default_na=False, na_values=['']).set_index('ID')
MOD = pd.read_csv(os.path.join(DATA, 'modality_components.csv')).set_index(['ID', 'k'])
EVENTS = pd.read_csv(os.path.join(DATA, 'clinical_events.csv')).set_index('ID')
CTN = pd.read_csv(os.path.join(DATA, 'ct_counts.csv')).set_index('ID')


def phenotype(ph):
    """Evaluable follow-up observations of one phenotype, sorted by patient and interval."""
    return L[L.phenotype == ph].dropna(subset=['value']).sort_values(['ID', 'k']).reset_index(drop=True)


def wide():
    """Patient x interval grid of all phenotypes, restricted to patient-intervals at risk
    (alive and within the data-collection window at the interval start)."""
    W = L.pivot(index=['ID', 'k'], columns='phenotype', values='value')   # raises on duplicate keys
    grid = [(i, k) for i in P.index for k in range(5) if P.fu_days_rt[i] >= START[k]]
    W = W.reindex(pd.MultiIndex.from_tuples(grid, names=['ID', 'k']))
    W['LVEF (echocardiography)'] = W['Reduced LV systolic function'].where(MOD.lvef_echo_assessed.reindex(W.index) == 1)
    return W


def log_followup(ids, k):
    """log(years of follow-up within the interval), truncated at death or the 31 Dec 2025 cutoff."""
    fu = P.loc[ids, 'fu_days_rt'].values
    return np.log((np.minimum(fu, np.where(k == 4, fu, END[k])) - START[k]).clip(min=1) / 365.25)


def base_columns(d, time=None):
    """Primary adjusted model: intercept, time (years), age/10, female, MHD/10, log follow-up in interval."""
    k = d.k.values.astype(int)
    t = MID[k] if time is None else time
    return [np.ones(len(d)), t, P.loc[d.ID, 'age'].values / 10, P.loc[d.ID, 'female'].values,
            P.loc[d.ID, 'MHD'].values / 10, log_followup(d.ID.values, k)]


TIME, MHD = 1, 4      # column positions of time and MHD in base_columns


def fit(d, cols=None, **kw):
    X = np.column_stack(base_columns(d) if cols is None else cols)
    return gee_logit(d.value.values, X, d.ID.values, **kw)


def est(b, V, j):
    se = np.sqrt(V[j, j]); z = 1.959964
    return dict(OR=float(np.exp(b[j])), lo=float(np.exp(b[j] - z * se)), hi=float(np.exp(b[j] + z * se)),
                p=float(2 * norm.sf(abs(b[j] / se))))


def ci(e, star=False):
    return f"{e['OR']:.2f} ({e['lo']:.2f}–{e['hi']:.2f})" + ('*' if star and e['p'] < 0.05 else '')


def pfmt(p):
    return '<0.001' if p < 0.001 else f"{p:.3f}"


def npct(n, N, digits=0):
    return f"{n} ({100 * n / N:.{digits}f}%)"


def outdir(file):
    d = os.path.join(os.path.dirname(os.path.abspath(file)), 'output'); os.makedirs(d, exist_ok=True); return d


def long_row(ph, analysis, term, e):
    """One row of the numeric estimates file used by 11_robustness_summary."""
    return dict(phenotype=ph, analysis=analysis, term=term, OR=e['OR'], lo=e['lo'], hi=e['hi'], p=e['p'])
```
