## Supplementary material for "From Routine Care to Longitudinal Multimodality Cardiovascular Phenotyping After Thoracic Radiotherapy: A Methodological Framework": Analysis code and computational reproducibility package: validate_inputs.py

```
"""Central schema and key-integrity validation of the restricted input files (workflow B).

Run automatically when common/study.py is imported (every analysis folder) and by run_all.py before any analysis.
Fails closed: any problem stops the run with a list of every problem found. Usage: python -m common.validate_inputs
Combinations that need source review (V30 above V20; death documented in a later interval than the end of follow-up) are reported as warnings for adjudication against the
source record; the validator never alters a value.
"""
import os
import sys
import numpy as np
import pandas as pd

DATA = os.path.join(os.path.dirname(os.path.dirname(os.path.abspath(__file__))), 'data')
START = np.array([0, 183, 366, 731, 1827])
K_LABEL = {0: '0-6 mo', 1: '6-12 mo', 2: '1-2 y', 3: '2-5 y', 4: '>5 y'}
SCHEMA = {
    'patients.csv': ['ID', 'age', 'female', 'MHD', 'V20', 'V30', 'surgery', 'fu_days_rt', 'rt2_interval', 'dead_by_cutoff', 'death_interval'],
    'covariates.csv': ['ID', 'CAD', 'CHF', 'HTN', 'DM', 'HLD', 'COPD', 'smoking', 'pack_years', 'ecog', 'immunotherapy', 'regimen'],
    'clinical_events.csv': ['ID', 'any_cvae', 'pericardial_event', 'heart_failure_or_cardiomyopathy', 'ischemic_event', 'arrhythmia_event', 'valvular_event'],
    'phenotypes_long.csv': ['ID', 'k', 'interval', 'phenotype', 'value'],
    'modality_components.csv': ['ID', 'k', 'effusion_ct', 'effusion_echo', 'lvef_echo_assessed'],
    'ct_counts.csv': ['ID', 'ct_baseline', 'ct_0_6mo', 'ct_6_12mo', 'ct_1_2y', 'ct_2_5y', 'ct_gt5y'],
    'exam_counts.csv': ['ID', 'modality', 'baseline_recorded', 'baseline_6mo_rule', 'fu_0_6mo', 'fu_6_12mo', 'fu_1_2y', 'fu_2_5y', 'fu_gt5y', 'fu_total'],
    'baseline_rule_removed.csv': ['ID', 'k', 'phenotype', 'value'],
    'ecg_as_entered.csv': ['ID', 'k', 'conduction_as_entered', 'arrhythmia_as_entered'],
    'ct_baseline_gap.csv': ['ID', 'days_closest_baseline_ct_before_day0'],
    'agreement_ratings.csv': ['case', 'reader'],
}
KEYS = {'patients.csv': ['ID'], 'covariates.csv': ['ID'], 'clinical_events.csv': ['ID'], 'ct_counts.csv': ['ID'],
        'ct_baseline_gap.csv': ['ID'], 'phenotypes_long.csv': ['ID', 'k', 'phenotype'], 'modality_components.csv': ['ID', 'k'],
        'baseline_rule_removed.csv': ['ID', 'k', 'phenotype'], 'ecg_as_entered.csv': ['ID', 'k'],
        'exam_counts.csv': ['ID', 'modality'], 'agreement_ratings.csv': ['case', 'reader']}
PHENOTYPES = ['Arrhythmia', 'Cardiomegaly', 'Conduction abnormality', 'Coronary calcification progression', 'Diastolic dysfunction',
              'Global hypokinesis', 'LV dilation', 'Perfusion abnormality', 'Pericardial effusion', 'Pericardial thickening',
              'Pulmonary artery enlargement', 'Pulmonary hypertension', 'RV/LV ratio >1 (contrast CT)', 'RWMA',
              'Reduced LV systolic function', 'Thoracic aortic calcification progression', 'Valvular calcification progression',
              'Valvular dysfunction']
N_PHENOTYPES = len(PHENOTYPES)
FU_BINS = ['fu_0_6mo', 'fu_6_12mo', 'fu_1_2y', 'fu_2_5y', 'fu_gt5y']


def _num(s):
    return pd.to_numeric(s, errors='coerce')


def validate(data=DATA, warnings=None):
    """Return the list of errors; if a list is passed as warnings, append warnings to it."""
    E = []
    W = warnings if warnings is not None else []
    D = {}
    for f, cols in SCHEMA.items():
        p = os.path.join(data, f)
        if not os.path.exists(p):
            E.append(f'{f}: file missing'); continue
        d = pd.read_csv(p, keep_default_na=False, na_values=[''])
        miss = [c for c in cols if c not in d.columns]
        if miss: E.append(f'{f}: missing column(s) {miss}'); continue
        if d[KEYS[f]].isna().any().any(): E.append(f'{f}: empty key value(s) in {KEYS[f]}')
        dup = d.duplicated(KEYS[f], keep=False)
        if dup.any(): E.append(f'{f}: {int(dup.sum())} rows share a key {KEYS[f]} (first: {d.loc[dup, KEYS[f]].iloc[0].tolist()})')
        D[f] = d
    if E: return E

    def binary(f, cols, na_ok=False):
        for c in cols:
            v = _num(D[f][c]); bad = ~(v.isin([0, 1]) | (na_ok & D[f][c].isna()))
            if bad.any(): E.append(f'{f}: {c} must be 0/1{"/blank" if na_ok else ""} ({int(bad.sum())} row(s))')

    def rng(f, c, lo, hi, na_ok=False, integer=False):
        v = _num(D[f][c]); ok = np.isfinite(v) & (v >= lo) & (v <= hi)
        if integer: ok &= (v == np.floor(v))
        if na_ok: ok |= D[f][c].isna()
        if (~ok).any(): E.append(f'{f}: {c} outside {lo}–{hi}{" (whole numbers)" if integer else ""} or not finite ({int((~ok).sum())} row(s))')

    P = D['patients.csv']; ids = set(P.ID)
    rng('patients.csv', 'ID', 1, 10 ** 9, integer=True)
    rng('patients.csv', 'age', 18, 110); binary('patients.csv', ['female', 'surgery', 'dead_by_cutoff'])
    rng('patients.csv', 'MHD', 0, 100); rng('patients.csv', 'V20', 0, 100, na_ok=True); rng('patients.csv', 'V30', 0, 100)
    rng('patients.csv', 'fu_days_rt', 0, 36500, integer=True)
    for c in ('rt2_interval', 'death_interval'): rng('patients.csv', c, 0, 4, na_ok=True, integer=True)
    dead_k = P.dropna(subset=['death_interval'])
    if (dead_k.dead_by_cutoff != 1).any(): E.append('patients.csv: death_interval given for a patient not dead by the cutoff')
    if not E:
        dead = P[_num(P.dead_by_cutoff) == 1]
        if dead.death_interval.isna().any(): E.append(f'patients.csv: {int(dead.death_interval.isna().sum())} patient(s) dead by the cutoff without death_interval')
        dk = dead.dropna(subset=['death_interval'])
        k_fu = np.searchsorted(START, _num(dk.fu_days_rt).values, side='right') - 1
        di = _num(dk.death_interval).values
        early = di < k_fu
        if early.any(): E.append(f'patients.csv: death_interval earlier than the interval of fu_days_rt for {int(early.sum())} patient(s) (first ID {dk.ID.values[early][0]}); follow-up cannot continue after death')
        late = di > k_fu
        if late.any(): W.append(f'patients.csv: death_interval later than the interval of fu_days_rt for {int(late.sum())} patient(s) (IDs {dk.ID.values[late].tolist()[:10]}); confirm that death was documented after the last follow-up (values not altered)')
        both = P[P.V20.notna()]
        hi = _num(both.V30) > _num(both.V20)
        if hi.any(): W.append(f'patients.csv: V30 exceeds V20 for {int(hi.sum())} patient(s) (IDs {both.ID[hi].tolist()[:10]}); adjudicate against the dosimetry record (values not altered)')
    for f in ('covariates.csv', 'clinical_events.csv', 'ct_counts.csv', 'ct_baseline_gap.csv'):
        if set(D[f].ID) != ids: E.append(f'{f}: patient IDs differ from patients.csv')
    binary('covariates.csv', ['CAD', 'CHF', 'HTN', 'DM', 'HLD', 'COPD', 'immunotherapy'])
    rng('covariates.csv', 'ecog', 0, 4, na_ok=True, integer=True); rng('covariates.csv', 'pack_years', 0, 300, na_ok=True)
    binary('clinical_events.csv', [c for c in SCHEMA['clinical_events.csv'] if c != 'ID'])
    for c in SCHEMA['ct_counts.csv'][1:]: rng('ct_counts.csv', c, 0, 100, na_ok=True, integer=True)
    rng('ct_baseline_gap.csv', 'days_closest_baseline_ct_before_day0', 0, 36500, integer=True)
    fu = P.set_index('ID').fu_days_rt
    for f in ('phenotypes_long.csv', 'modality_components.csv', 'baseline_rule_removed.csv', 'ecg_as_entered.csv', 'exam_counts.csv'):
        unk = set(D[f].ID) - ids
        if unk: E.append(f'{f}: ID(s) not in patients.csv: {sorted(unk)[:10]}')
        if 'k' in D[f]:
            rng(f, 'k', 0, 4, integer=True)
            if not E:
                at = D[f].k.map(lambda k: START[int(k)]).values <= D[f].ID.map(fu).values
                val = [c for c in D[f].columns if c not in ('ID', 'k', 'interval', 'phenotype', 'lvef_echo_assessed')]
                bad = ~at & D[f][val].notna().any(axis=1).values
                if bad.any(): E.append(f'{f}: {int(bad.sum())} value(s) for intervals the patient never reached')
    L = D['phenotypes_long.csv']
    if (L.interval != L.k.map(K_LABEL)).any(): E.append('phenotypes_long.csv: interval label does not match k')
    binary('phenotypes_long.csv', ['value'], na_ok=True)
    unknown = sorted(set(L.phenotype.astype(str)) - set(PHENOTYPES)); absent = sorted(set(PHENOTYPES) - set(L.phenotype.astype(str)))
    if unknown: E.append(f'phenotypes_long.csv: phenotype name(s) not in the 18-phenotype vocabulary: {unknown[:5]}')
    if absent: E.append(f'phenotypes_long.csv: phenotype(s) of the vocabulary absent: {absent[:5]}')
    cell = L[L.phenotype.isin(PHENOTYPES)].groupby(['ID', 'k']).phenotype.nunique()
    full = pd.MultiIndex.from_product([sorted(ids), range(5)], names=['ID', 'k'])
    inc = cell.reindex(full).fillna(0) != N_PHENOTYPES
    if inc.any(): E.append(f'phenotypes_long.csv: {int(inc.sum())} patient-interval(s) without exactly one row for each of the {N_PHENOTYPES} phenotypes (first {list(inc[inc].index[0])})')
    if len(L) != len(P) * 5 * N_PHENOTYPES: E.append('phenotypes_long.csv: not one row per patient, interval and phenotype')
    binary('modality_components.csv', ['effusion_ct', 'effusion_echo'], na_ok=True); binary('modality_components.csv', ['lvef_echo_assessed'])
    binary('baseline_rule_removed.csv', ['value']); binary('ecg_as_entered.csv', ['conduction_as_entered', 'arrhythmia_as_entered'])
    BR = D['baseline_rule_removed.csv'].merge(L, on=['ID', 'k', 'phenotype'], how='left', suffixes=('', '_L'))
    if BR.value_L.notna().any(): E.append('baseline_rule_removed.csv: values removed by the baseline rule are also evaluable in phenotypes_long.csv')
    EA = D['ecg_as_entered.csv'].merge(L[L.phenotype == 'Arrhythmia'], on=['ID', 'k'], how='left')
    if EA.value.isna().any(): E.append('ecg_as_entered.csv: entries for patient-intervals without an evaluable ECG')
    X = D['exam_counts.csv']
    for c in SCHEMA['exam_counts.csv'][2:]: rng('exam_counts.csv', c, 0, 100, na_ok=True, integer=True)
    tot = X[FU_BINS].apply(_num).sum(axis=1, min_count=1); ft = _num(X.fu_total)
    bad = ~((tot == ft) | (tot.isna() & ft.isna()))
    if bad.any(): E.append(f'exam_counts.csv: fu_total differs from the sum of the interval counts in {int(bad.sum())} row(s)')
    A = D['agreement_ratings.csv']
    if set(A.reader) != {'R1', 'R2'} or A.groupby('case').reader.nunique().min() != 2: E.append('agreement_ratings.csv: each case needs ratings by R1 and R2')
    binary('agreement_ratings.csv', [c for c in A.columns if c not in ('case', 'reader')])
    return E


def check(data=DATA, show_warnings=False):
    W = []
    E = validate(data, W)
    if show_warnings and W:
        print('INPUT WARNING (not fatal):\n  ' + '\n  '.join(W))
    if E:
        sys.exit('INPUT VALIDATION FAILED - nothing was computed:\n  ' + '\n  '.join(E))


if __name__ == '__main__':
    check(show_warnings=True); print('Input validation passed: 11 files, schemas, keys, ranges and cross-file consistency')
```
