## Supplementary material for "From Routine Care to Longitudinal Multimodality Cardiovascular Phenotyping After Thoracic Radiotherapy: A Methodological Framework": Analysis code and computational reproducibility package: README.md

# Restricted data

The study data are not distributed with this package. They are available from the corresponding author under a data use agreement and institutional approval, because relative dates combined with the published cutoff constitute a limited data set. Place the files listed in `../README.md` (section "Data") in this folder and run `python run_all.py`.
