## Supplementary material for "From Routine Care to Longitudinal Multimodality Cardiovascular Phenotyping After Thoracic Radiotherapy: A Methodological Framework": Analysis code and computational reproducibility package: README.md

# Workflow B: reproduction of the published analyses (restricted data)

This workflow recomputes every analysis of the source study (Cancers 2026;18(23):3913) and of the methods paper from the restricted-access study dataset, then checks each result against the published values. Each analysis is in its own numbered folder. The patient-level data are not included; they are available under a data use agreement (see `data/README.md`). Workflow A (`../A_synthetic_demonstration`) runs without data access.

**Data use.** The `data/` files are patient-level coded study data without direct identifiers. They contain no names, record numbers or calendar dates. However, `fu_days_rt`, combined with the published 31 December 2025 cutoff, could reveal the radiotherapy start date of surviving patients. Treat the data as a limited data set. Share it only under the manuscript's Data Availability Statement, IRB approval and a data use agreement.

## Run

```
pip install -r requirements.txt
python run_all.py
```

Run this workflow in a copy of the folder on institution-approved storage, and place the restricted data files in its `data/`. `run_all.py` first validates all 11 input files (`common/validate_inputs.py`): required columns; unique keys (`ID`; `ID`, `k`, `phenotype` in `phenotypes_long.csv`; `ID`, `k` in the component and ECG files); patient IDs consistent across files; intervals 0–4 with matching labels; binary outcomes; finite values within plausible ranges; no values for intervals a patient never reached; no overlap between evaluable values and values removed by the baseline rule; the exact 18-phenotype vocabulary, with one row per phenotype for every patient and interval; examination totals equal to the sum of the interval counts; and death status, death interval and follow-up consistent with one another (a death cannot fall in an interval before the end of follow-up). Any problem stops the run before any analysis, with a list of every problem (the same check runs when any folder is run alone). Two conditions are reported as non-fatal warnings for review against the source record: V30 above V20, and a death documented in a later interval than the end of follow-up (death after the last documented contact). The validator never alters a value. `python tests/test_validate_inputs.py` tests the validator on synthetic fixtures. It then runs folders 01–13 in order (about 1 minute). Every model fit is logged (`output/fit_diagnostics.csv` in each folder; summary in `fit_diagnostics_all.csv`): convergence, full rank, finite coefficients and positive standard errors, and whether the working correlation reached a bound; any failed fit fails the verification. Folder 06 writes `ipw_diagnostics.csv` (observation-probability range, weight range, effective sample size and weights above 10) and stops if a probability is missing or outside (0, 1]; weights are not truncated, as in the published analysis. Folder 12 refits 117 models with independently written estimation code and fails unless all 117 refits are finite and within 1 × 10⁻⁶ of the primary estimator for every coefficient and standard error. `run_all.py` then compares 954 published table cells and quoted values of the source study with the reproduced results (`check_against_manuscript.py`), and 55 key values of the methods paper (`published/methods_paper_values.csv`) with the output of folder 13. It prints `VERIFICATION PASSED` and exits with status 0 only if every folder runs, folder 12 passes and both comparisons match exactly; otherwise it lists the differences, prints `VERIFICATION FAILED` and exits with status 1. `python run_all.py --check-only` repeats the comparisons on existing outputs. The `output/` subfolders contain results derived from patient-level data and must not be redistributed. Any single folder can also be run alone with `python <folder>/run.py`. Folder 11 is the exception: it needs the outputs of 01 and 03–09. Each folder writes its results to its own `output/` subfolder.

Tested with Python 3.13.18, NumPy 2.5.3, SciPy 1.18.1 and pandas 3.0.5 (pinned in `requirements.txt`).

## Where to find each analysis

| Folder | Manuscript items reproduced | Main outputs |
|---|---|---|
| `01_primary_models` | Table 4, Figure 4, Section 3.4; Supplementary Table S4 and S4 (continued); leave-one-patient-out refits | `Table4.csv`, `TableS4.csv`, `TableS4_continued.csv`, `leave_one_out.csv` |
| `02_followup_and_cohort` | Table 3; follow-up rows of Table S3; follow-up durations (3.1); availability counts (3.3); diabetes, hyperlipidemia, COPD and regimen rows of Table 1 | `Table3.csv`, `Table1_additions.csv`, `text_values.csv` |
| `03_multiplicity_FDR` | Supplementary Table S6; q values in the Abstract, 3.5, Table 5 and the S6 footnote | `TableS6.csv`, `fdr_long.csv` |
| `04_alternative_time_assignment` | Supplementary Table S7 (>5-year interval at 6, 7, 8 years or patient-specific) | `TableS7.csv` |
| `05_categorical_intervals` | Supplementary Table S8 (interval as a categorical variable, robust Wald test) | `TableS8.csv` |
| `06_ascertainment_IPW` | Supplementary Tables S9 (predictors of an evaluable examination) and S10 (inverse-probability-of-observation weighting) | `TableS9.csv`, `TableS10.csv` |
| `07_effusion_by_modality` | Supplementary Table S11 and its footnote (effusion sources and concordance; LVEF from echocardiography only) | `TableS11.csv`, `footnote_values.csv` |
| `08_additional_covariates` | Supplementary Table S12 (nine single covariate additions and a combined model) | `TableS12.csv`, `single_additions.csv` |
| `09_working_correlation` | Supplementary Table S13 (observations per patient, α, independence working correlation) | `TableS13.csv` |
| `10_clinical_events` | Supplementary Table S14 (phenotypes vs. clinical cardiovascular adverse events) | `TableS14.csv` |
| `11_robustness_summary` | Table 5 and the summary paragraph of Section 3.5 | `Table5.csv`, `sensitivity_detail.csv` |
| `12_independent_check` | Refits 117 models with separately written estimation code | `independent_check.csv` |
| `13_methods_paper` | Methods paper: Table 3 (examination availability and evaluability), Figure 2 (evaluability by interval), Table 4 and Figure 3 (sensitivity to methodological decisions), Figure 4 and Supplementary S10 (model refitting, within-scenario and fixed-family FDR), Table 5 and Figure S1 (interobserver agreement) | `Table3_flow.csv`, `Figure2_evaluability_by_interval.csv`, `Table4_decision_sensitivity.csv`, `S10_downstream_estimates.csv`, `Table5_agreement.csv`, `key_values.csv` |
| `common/` | Shared code: `gee.py` (estimator), `gee_independent.py` (cross-check), `study.py` (data loading, design, formatting) | — |
| `published/` | Published table cells and quoted values used by `check_against_manuscript.py` | — |

The numeric file `estimates_long.csv` in folders 01 and 04–09 holds the OR, 95% CI and P for each sensitivity analysis. Folder 11 reads these files to build Table 5.

## Data (`data/`)

The legacy variable name “RV/LV ratio >1 (contrast CT)” corresponds to the study definition of a new RV/LV ratio ≥1.0 or a further increase from an already elevated baseline ratio.

| File | One row per | Variables |
|---|---|---|
| `phenotypes_long.csv` | patient × follow-up interval × phenotype | `k` = interval (0 = 0–6 mo, 1 = 6–12 mo, 2 = 1–2 y, 3 = 2–5 y, 4 = >5 y); `value` = 1 new/worsened vs. baseline, 0 unchanged/improved, blank = not evaluable (including no evaluable baseline) |
| `patients.csv` | patient | age (y), female, MHD (Gy), heart V20/V30 (%; V20 missing in one patient), prior surgery, `fu_days_rt` (days from radiotherapy start to death, last documented follow-up or 31 Dec 2025, whichever came first), `rt2_interval` (interval in which a second thoracic radiotherapy course began; 3 patients), `dead_by_cutoff`, `death_interval` (interval 0–4 containing the date of death). A patient is at risk in an interval if alive and under follow-up on its first day, so follow-up ending exactly on that day counts as at risk (no such case occurs in the study data) |
| `covariates.csv` | patient | CAD, CHF, HTN, DM, HLD, COPD (1/0), smoking (never/former/current), pack-years (11 missing), ECOG (7 missing), immunotherapy, concurrent regimen |
| `modality_components.csv` | patient × interval | `effusion_ct`, `effusion_echo` (pericardial effusion on each modality; 1/0/blank); `lvef_echo_assessed` (1 = resting LVEF that interval came from echocardiography, 0 = from resting MPI or not assessed) |
| `clinical_events.csv` | patient | indicators of any clinical cardiovascular adverse event and of each event category reported previously for this cohort (ref. 20); no event dates |
| `ct_counts.csv` | patient | number of distinct CT examination dates (chest CT and PET/CT) at baseline and in each interval |
| `exam_counts.csv` | patient × modality | examinations at baseline (recorded; 6-month rule) and in each follow-up interval, on or before the cutoff |
| `baseline_rule_removed.csv` | patient × interval × phenotype | values set to not evaluable by the same-modality baseline rule (used to construct the no-baseline-requirement scenario) |
| `ecg_as_entered.csv` | patient × interval | conduction abnormality and arrhythmia grouped by report label, without the written classification lists |
| `ct_baseline_gap.csv` | patient | days from the closest pre-radiotherapy CT to day 0 |
| `agreement_ratings.csv` | case × reader | interobserver ratings (15 cases, two readers, 10 CT phenotypes; 1 = new or worsened, 0 = not) |

## Model specification (Methods 2.5)

- **Model:** logistic GEE clustered by patient, with an exchangeable working correlation (moment estimator, clipped to [−0.3, 0.95]) and robust sandwich standard errors.
- **Outcome:** new or worsened (1) versus unchanged or improved (0) at each follow-up interval.
- **Time:** interval midpoints of 0.25, 0.75, 1.5, 3.5 and 6.0 years.
- **Adjusted models:** time, age/10, female sex, MHD/10, and log(years of follow-up within the interval, truncated at the end of follow-up). Unadjusted models are fitted when there are ≥5 positive observations and adjusted models when there are ≥10.
- **Estimates:** 95% CIs are Wald intervals on the log-odds scale and P values are two-sided.
- **Multiplicity:** Benjamini–Hochberg across the 22 time and MHD coefficients.
- **At-risk patient-intervals (Tables 3, S9):** the patient was alive and within the data-collection window at the start of the interval, which gives 299 patient-intervals. An evaluable echocardiogram counts resting LVEF only when the LVEF came from echocardiography.
- **Weighting (Table S10):** observation weights are 1 / predicted probability of an evaluable examination, normalized to a mean of 1. The models use an independence working correlation.
- **Covariate additions (Table S12):** a covariate is skipped when it causes complete separation. This happens once: hyperlipidemia with valvular calcification progression, where all positive observations are in patients with hyperlipidemia. Missing pack-years are replaced by the mean.

Other software (for example, R geepack) may use a slightly different moment estimator for α. This changes estimates by at most a few hundredths and does not change any conclusion.

## Data correction made during revision

One follow-up MPI showing a perfusion abnormality had been recorded in a later interval that began after the patient's death. Checking the source record placed the examination in the 0–6-month interval. `phenotypes_long.csv`, Table 3, Figure 2 and Supplementary Table S3 use the corrected interval. MPI perfusion is reported descriptively and is not modeled, so no estimate is affected.
