## Supplementary material for "From Routine Care to Longitudinal Multimodality Cardiovascular Phenotyping After Thoracic Radiotherapy: A Methodological Framework": Analysis code and computational reproducibility package: run_all.py

```
"""Run every analysis folder in order, then compare all results with the published source study (folders 01–12)
and with the methods paper (folder 13).

Usage:  python run_all.py               (about 2 minutes)
        python run_all.py --check-only  (repeats only the comparisons, using existing outputs)
Exit status 0 only if every folder runs, the independent check passes, and every comparison matches exactly; otherwise 1.
"""
import os, subprocess, sys, time

ROOT = os.path.dirname(os.path.abspath(__file__))
NEEDED = ['patients.csv', 'covariates.csv', 'phenotypes_long.csv', 'modality_components.csv', 'clinical_events.csv',
          'ct_counts.csv', 'exam_counts.csv', 'baseline_rule_removed.csv', 'ecg_as_entered.csv', 'ct_baseline_gap.csv',
          'agreement_ratings.csv']
missing = [f for f in NEEDED if not os.path.exists(os.path.join(ROOT, 'data', f))]
if missing:
    sys.exit('The restricted data files are not in data/ (missing: ' + ', '.join(missing) + ').\n'
             'See data/README.md for access. Workflow A (../A_synthetic_demonstration) runs without data.')
sys.path.insert(0, ROOT)
from common.validate_inputs import check as check_inputs
check_inputs(show_warnings=True); print('Input validation passed (11 files: schemas, unique keys, ranges, cross-file consistency)')
FOLDERS = ['01_primary_models', '02_followup_and_cohort', '03_multiplicity_FDR', '04_alternative_time_assignment',
           '05_categorical_intervals', '06_ascertainment_IPW', '07_effusion_by_modality', '08_additional_covariates',
           '09_working_correlation', '10_clinical_events', '11_robustness_summary', '12_independent_check', '13_methods_paper']
for f in ([] if '--check-only' in sys.argv else FOLDERS):
    t = time.time()
    os.makedirs(os.path.join(ROOT, f, 'output'), exist_ok=True)
    env = dict(os.environ, GEE_DIAG_FILE=os.path.join(ROOT, f, 'output', 'fit_diagnostics.csv'))
    r = subprocess.run([sys.executable, os.path.join(ROOT, f, 'run.py')], capture_output=True, text=True, env=env)
    if r.returncode != 0:
        print(r.stdout, r.stderr); sys.exit(f'{f} failed')
    print(f"{f:34s} done ({time.time() - t:.0f} s)" + (f"  {r.stdout.strip().splitlines()[-1]}" if f in ('12_independent_check', '13_methods_paper') else ''))
# model-fit diagnostics across all folders (folder 12 includes deliberately compared refits)
import pandas as pd
fd = [pd.read_csv(os.path.join(ROOT, f, 'output', 'fit_diagnostics.csv')).assign(folder=f) for f in FOLDERS
      if os.path.exists(os.path.join(ROOT, f, 'output', 'fit_diagnostics.csv'))]
FD = pd.concat(fd, ignore_index=True) if fd else pd.DataFrame()
fit_problems = 0
if len(FD):
    bad = FD[~FD.converged | ~FD.finite | ~FD.full_rank]
    fit_problems = len(bad)
    print(f"Model fits: {len(FD)}; not converged {int((~FD.converged).sum())}; nonfinite or nonpositive SE {int((~FD.finite).sum())}; "
          f"rank-deficient {int((~FD.full_rank).sum())}; working correlation at a bound {int(FD.alpha_at_bound.sum())}")
    FD.to_csv(os.path.join(ROOT, 'fit_diagnostics_all.csv'), index=False)
import check_against_manuscript
diffs_pub = check_against_manuscript.main()

# methods paper key values
import pandas as pd
a = pd.read_csv(os.path.join(ROOT, 'published', 'methods_paper_values.csv'), index_col=0).value.astype(str)
b = pd.read_csv(os.path.join(ROOT, '13_methods_paper', 'output', 'key_values.csv'), index_col=0).value.astype(str)
diff = [k for k in a.index if a[k] != b.get(k)]
print(f"Compared {len(a)} methods-paper values with the reproduced results: {len(diff)} difference(s).")
for k in diff: print('  ', k, a[k], '->', b.get(k))
extra = sorted(set(b.index) - set(a.index))
if extra: print('Values produced but not in published/methods_paper_values.csv:', ', '.join(extra))
if fit_problems: print(f'{fit_problems} model fit(s) failed the diagnostics (see fit_diagnostics_all.csv)')
if diffs_pub or diff or extra or fit_problems:
    print('VERIFICATION FAILED'); sys.exit(1)
print('VERIFICATION PASSED')
```
