## Supplementary material for "From Routine Care to Longitudinal Multimodality Cardiovascular Phenotyping After Thoracic Radiotherapy: A Methodological Framework": Analysis code and computational reproducibility package: test_validate_inputs.py

```
"""Tests of the central input validator of workflow B, using small synthetic fixtures (no study data).

Usage:  python tests/test_validate_inputs.py     (exit status 1 if any test fails)
Each fixture starts from a valid synthetic dataset and introduces one problem; validation must fail with an
informative message, and run_all.py must stop with a nonzero exit status before any analysis runs.
"""
import os
import shutil
import subprocess
import sys
import tempfile
import numpy as np
import pandas as pd
ROOT = os.path.dirname(os.path.dirname(os.path.abspath(__file__)))
sys.path.insert(0, ROOT)
from common.validate_inputs import validate, SCHEMA, K_LABEL, PHENOTYPES

PH = PHENOTYPES


def valid(d):
    """Write a small valid synthetic dataset (4 patients) to folder d."""
    n = 4; ids = list(range(1, n + 1)); fu = [2000, 900, 400, 100]
    pd.DataFrame(dict(ID=ids, age=[60, 70, 55, 66], female=[0, 1, 0, 1], MHD=[5.0, 10.0, 2.5, 20.0], V20=[10, 20, np.nan, 30],
                      V30=[5, 10, 1, 15], surgery=[0, 0, 1, 0], fu_days_rt=fu, rt2_interval=[np.nan] * n,
                      dead_by_cutoff=[0, 1, 0, 1], death_interval=[np.nan, 3, np.nan, 0])).to_csv(f'{d}/patients.csv', index=False)
    pd.DataFrame(dict(ID=ids, CAD=0, CHF=0, HTN=1, DM=0, HLD=1, COPD=0, smoking='never', pack_years=np.nan, ecog=1,
                      immunotherapy=0, regimen='Other')).to_csv(f'{d}/covariates.csv', index=False)
    pd.DataFrame({c: (ids if c == 'ID' else 0) for c in SCHEMA['clinical_events.csv']}).to_csv(f'{d}/clinical_events.csv', index=False)
    pd.DataFrame({c: (ids if c == 'ID' else 1) for c in SCHEMA['ct_counts.csv']}).to_csv(f'{d}/ct_counts.csv', index=False)
    pd.DataFrame(dict(ID=ids, days_closest_baseline_ct_before_day0=[10, 20, 30, 40])).to_csv(f'{d}/ct_baseline_gap.csv', index=False)
    S = [0, 183, 366, 731, 1827]; L = []
    for i, f in zip(ids, fu):
        for k in range(5):
            for p in PH:
                L.append(dict(ID=i, k=k, interval=K_LABEL[k], phenotype=p, value=float((i + k) % 2) if S[k] <= f else np.nan))
    L = pd.DataFrame(L); L.to_csv(f'{d}/phenotypes_long.csv', index=False)
    at = L[L.value.notna()][['ID', 'k']].drop_duplicates()
    at.assign(effusion_ct=0.0, effusion_echo=np.nan, lvef_echo_assessed=0).to_csv(f'{d}/modality_components.csv', index=False)
    pd.DataFrame(columns=['ID', 'k', 'phenotype', 'value']).to_csv(f'{d}/baseline_rule_removed.csv', index=False)
    at.assign(conduction_as_entered=0, arrhythmia_as_entered=1).to_csv(f'{d}/ecg_as_entered.csv', index=False)
    pd.DataFrame([dict(ID=i, modality='CT', baseline_recorded=1, baseline_6mo_rule=1, fu_0_6mo=1, fu_6_12mo=0, fu_1_2y=0, fu_2_5y=0,
                       fu_gt5y=np.nan, fu_total=1) for i in ids]).to_csv(f'{d}/exam_counts.csv', index=False)
    pd.DataFrame([dict(case=c, reader=r, Cardiomegaly=0) for c in (1, 2) for r in ('R1', 'R2')]).to_csv(f'{d}/agreement_ratings.csv', index=False)


def corrupt(d, f, fn):
    x = pd.read_csv(f'{d}/{f}', keep_default_na=False, na_values=['']); x = fn(x); x.to_csv(f'{d}/{f}', index=False)


CASES = {
    'duplicate phenotype key with contradictory values': ('phenotypes_long.csv', lambda x: pd.concat([x, x[x.value.notna()].head(1).assign(value=lambda y: 1 - y.value)]), 'share a key'),
    'duplicate modality-component key': ('modality_components.csv', lambda x: pd.concat([x, x.head(1)]), 'share a key'),
    'repeated patient ID': ('patients.csv', lambda x: pd.concat([x, x.head(1)]), 'share a key'),
    'unknown patient in phenotypes': ('phenotypes_long.csv', lambda x: x.assign(ID=x.ID.replace({4: 99})), 'not in patients.csv'),
    'missing column': ('covariates.csv', lambda x: x.drop(columns='HTN'), 'missing column'),
    'empty key': ('ecg_as_entered.csv', lambda x: x.assign(k=x.k.astype(object).where(x.index > 0, '')), 'empty key'),
    'outcome not binary': ('phenotypes_long.csv', lambda x: x.assign(value=x.value.replace({1.0: 2.0})), 'must be 0/1'),
    'interval out of range': ('modality_components.csv', lambda x: x.assign(k=x.k.replace({0: 7})), 'outside 0–4'),
    'value for interval never reached': ('phenotypes_long.csv', lambda x: x.assign(value=x.value.fillna(0.0)), 'never reached'),
    'infinite dose': ('patients.csv', lambda x: x.assign(MHD=x.MHD.astype(float).where(x.ID != 1, np.inf)), 'not finite'),
    'interval label mismatch': ('phenotypes_long.csv', lambda x: x.assign(interval=x.interval.replace({'0-6 mo': '6-12 mo'})), 'label does not match'),
    'covariate IDs differ from patients': ('covariates.csv', lambda x: x[x.ID != 2], 'differ from patients.csv'),
    'phenotype name outside the vocabulary': ('phenotypes_long.csv', lambda x: x.assign(phenotype=x.phenotype.replace({'RWMA': 'RWMA '})), 'not in the 18-phenotype vocabulary'),
    'phenotype missing for one patient-interval': ('phenotypes_long.csv', lambda x: x.drop(x[(x.ID == 1) & (x.k == 4) & (x.phenotype == 'LV dilation')].index), 'without exactly one row'),
    'fu_total differs from interval counts': ('exam_counts.csv', lambda x: x.assign(fu_total=x.fu_total.where(x.ID != 3, 5)), 'fu_total differs'),
    'death interval before the end of follow-up': ('patients.csv', lambda x: x.assign(death_interval=x.death_interval.where(x.ID != 2, 2)), 'earlier than the interval of fu_days_rt'),
    'dead patient without death interval': ('patients.csv', lambda x: x.assign(death_interval=x.death_interval.where(x.ID != 4, np.nan)), 'without death_interval'),
    'alive patient with death interval': ('patients.csv', lambda x: x.assign(death_interval=x.death_interval.where(x.ID != 1, 4)), 'not dead by the cutoff'),
}

failed = 0
with tempfile.TemporaryDirectory() as t:
    base = os.path.join(t, 'valid'); os.makedirs(base); valid(base)
    E = validate(base)
    print(('ok  ' if not E else 'FAIL') + ' valid synthetic fixture passes' + ('' if not E else f': {E}')); failed += bool(E)
    for name, (f, fn, text) in CASES.items():
        d = os.path.join(t, 'case'); shutil.rmtree(d, ignore_errors=True); shutil.copytree(base, d); corrupt(d, f, fn)
        E = validate(d); ok = any(text in e for e in E)
        print(('ok  ' if ok else 'FAIL') + f' {name} is rejected' + ('' if ok else f' (got {E})')); failed += not ok
    # V30 above V20 is reported as a warning for source adjudication, not an error, and no value is altered
    d = os.path.join(t, 'case'); shutil.rmtree(d, ignore_errors=True); shutil.copytree(base, d)
    corrupt(d, 'patients.csv', lambda x: x.assign(V30=x.V30.where(x.ID != 1, 25)))
    before = pd.read_csv(f'{d}/patients.csv').copy(); W = []; E = validate(d, W)
    ok = not E and any('V30 exceeds V20' in w and '[1]' in w for w in W) and pd.read_csv(f'{d}/patients.csv').equals(before)
    print(('ok  ' if ok else 'FAIL') + ' V30 above V20 is a warning for adjudication and values are unchanged' + ('' if ok else f' (got {E}, {W})')); failed += not ok
    # death documented in a later interval than the last follow-up is a warning, not an error
    d = os.path.join(t, 'case'); shutil.rmtree(d, ignore_errors=True); shutil.copytree(base, d)
    corrupt(d, 'patients.csv', lambda x: x.assign(death_interval=x.death_interval.where(x.ID != 2, 4)))
    W = []; E = validate(d, W)
    ok = not E and any('later than the interval of fu_days_rt' in w and '[2]' in w for w in W)
    print(('ok  ' if ok else 'FAIL') + ' death after the last follow-up is a warning for review' + ('' if ok else f' (got {E}, {W})')); failed += not ok
    # run_all.py stops before any analysis, with a nonzero exit status
    c = os.path.join(t, 'B'); shutil.copytree(ROOT, c, ignore=shutil.ignore_patterns('output', '__pycache__', 'data'))
    shutil.copytree(base, os.path.join(c, 'data')); corrupt(os.path.join(c, 'data'), *CASES['duplicate phenotype key with contradictory values'][:2])
    r = subprocess.run([sys.executable, os.path.join(c, 'run_all.py')], capture_output=True, text=True)
    ok = r.returncode != 0 and 'INPUT VALIDATION FAILED' in r.stdout + r.stderr and not os.path.exists(os.path.join(c, '01_primary_models', 'output'))
    print(('ok  ' if ok else 'FAIL') + ' run_all.py stops before any analysis on invalid input'); failed += not ok
print(f'All {len(CASES) + 4} tests passed' if not failed else f'{failed} test(s) failed')
sys.exit(1 if failed else 0)
```
