## Supplementary material for "From Routine Care to Longitudinal Multimodality Cardiovascular Phenotyping After Thoracic Radiotherapy: A Methodological Framework": Analysis code and computational reproducibility package: README.md

# Code for the multimodality cardiovascular imaging framework

Version 1.0.0 (see `VERSION`).

Two workflows are included.

| Folder | Purpose | Data |
|---|---|---|
| `A_synthetic_demonstration/` | Runs Steps 2–8 of the framework on synthetic data and checks the outputs against reference values. Use it to learn or adapt the framework. | Synthetic data included (Supplementary S5) |
| `B_reproduction/` | Recomputes every analysis of the source study and of the methods paper and checks 954 published values of the source study and 55 key values of the methods paper. | Restricted. Patient-level data are available under a data use agreement (see `B_reproduction/data/README.md`) |

`python validate_release.py` is the release gate: it runs the 45 workflow A tests, the 22 workflow B input-validator tests on synthetic fixtures, the synthetic demonstration, the template-conversion round trip, and a package-content check (no output folders, restricted data, logs or diagnostics). With `--restricted`, run in a copy that holds the restricted data on institution-approved storage, it also runs workflow B (input validation, fit diagnostics, 117 independent refits, 954 + 55 values) and confirms that a deliberately corrupted reference value makes verification fail. Every script returns exit status 0 on success and 1 on failure. The public gate takes about 1 minute on a standard computer. Where a time limit prevents a single run, its checks can be run one at a time from the workflow folders: `python tests/test_rules.py` and `python run_demo.py` in `A_synthetic_demonstration/`, and `python tests/test_validate_inputs.py` in `B_reproduction/`.

Each folder has its own README and `requirements.txt` (pinned, tested versions: Python 3.13.18, NumPy 2.5.3, SciPy 1.18.1, pandas 3.0.5, openpyxl 3.1.5).
