## Supplementary material for "From Routine Care to Longitudinal Multimodality Cardiovascular Phenotyping After Thoracic Radiotherapy: A Methodological Framework": Analysis code and computational reproducibility package: validate_release.py

```
"""Release-validation gate for the code package. Exit status 0 only if every check passes.

Usage:  python validate_release.py                  (workflow A checks and package-content checks)
        python validate_release.py --restricted     (also workflow B; run in a copy whose B_reproduction/data/ holds
                                                     the restricted files, on institution-approved storage)
Checks:
  A1  45 rule, validation and regression tests pass (workflow A)
  B0  workflow B input validator rejects 18 kinds of invalid input, reports two source-review conditions as non-fatal warnings, and run_all.py stops
      before any analysis (no study data needed)
  A2  synthetic demonstration matches expected/ (bundled run)
  A3  template -> CSV conversion -> run matches expected/ (outputs written outside the package)
  A4  a corrupted reference value makes the comparison fail with a nonzero exit status (tested inside A1)
  P1  no output folders, restricted data files, run logs, diagnostics or temporary files inside the package
  B1  workflow B: inputs validated; all folders run; every model fit converged with finite estimates; 117 independent
      refits within tolerance; 954 source-study and 55 methods-paper values reproduced exactly (exit status 0)
  B2  a corrupted published value makes workflow B fail with a nonzero exit status
"""
import os
import shutil
import subprocess
import sys
import tempfile

ROOT = os.path.dirname(os.path.abspath(__file__))
A, B = os.path.join(ROOT, 'A_synthetic_demonstration'), os.path.join(ROOT, 'B_reproduction')
results = []


def run(name, cmd, cwd, expect=0, must=None):
    r = subprocess.run([sys.executable] + cmd, cwd=cwd, capture_output=True, text=True)
    ok = r.returncode == expect and (must is None or must in r.stdout + r.stderr)
    results.append((name, ok))
    print(('PASS ' if ok else 'FAIL ') + name)
    if not ok: print((r.stdout + r.stderr)[-2000:])
    return r


with tempfile.TemporaryDirectory() as t:
    run('A1 rule, validation and regression tests', ['tests/test_rules.py'], A, must='All 45 tests passed')
    run('B0 workflow B input validator (synthetic fixtures)', ['tests/test_validate_inputs.py'], B, must='All 22 tests passed')
    run('A2 synthetic demonstration matches reference', ['run_demo.py'], A, must='PASS')
    run('A3a template conversion', ['convert_template.py', 'examples/synthetic_filled_template.xlsx', os.path.join(t, 'conv')], A)
    run('A3b converted data match reference', ['run_demo.py', '--data', os.path.join(t, 'conv'), '--out', os.path.join(t, 'out'),
                                               '--expected', 'expected'], A, must='PASS')
shutil.rmtree(os.path.join(A, 'output'), ignore_errors=True)
for d, _, fs in os.walk(ROOT):
    for x in ('__pycache__',):
        if x in os.listdir(d): shutil.rmtree(os.path.join(d, x), ignore_errors=True)

if '--restricted' in sys.argv:
    run('B1 workflow B reproduction', ['run_all.py'], B, must='VERIFICATION PASSED')
    with tempfile.TemporaryDirectory() as t:
        c = os.path.join(t, 'B'); shutil.copytree(B, c)
        p = os.path.join(c, 'published', 'methods_paper_values.csv')
        lines = open(p).read().splitlines(); k, v = lines[1].split(',', 1); lines[1] = f'{k},999999'
        open(p, 'w').write('\n'.join(lines) + '\n')
        run('B2 corrupted reference fails', ['run_all.py', '--check-only'], c, expect=1, must='VERIFICATION FAILED')
else:
    # package-content check (only meaningful for the release copy, which has no restricted data)
    bad = []
    for d, dirs, fs in os.walk(ROOT):
        rel = os.path.relpath(d, ROOT)
        if os.path.basename(d) in ('output', 'tmp_out', 'converted'): bad.append(rel)
        if rel == os.path.join('B_reproduction', 'data') and set(fs) - {'README.md'}: bad.append(rel + ' contains data files')
        bad += [os.path.join(rel, f) for f in fs if f.endswith(('.log', '.tmp', '.pyc', '~')) or f in ('fit_diagnostics_all.csv', '.DS_Store')]
    ok = not bad; results.append(('P1 no restricted data or outputs in the package', ok))
    print(('PASS ' if ok else 'FAIL ') + 'P1 no restricted data or outputs in the package' + ('' if ok else f': {bad}'))

print(f"\n{'RELEASE VALIDATION PASSED' if all(o for _, o in results) else 'RELEASE VALIDATION FAILED'} ({sum(o for _, o in results)}/{len(results)} checks)")
sys.exit(0 if all(o for _, o in results) else 1)
```
